# Accelerated biological ageing precedes epilepsy in UK Biobank and All of Us

**DOI:** 10.64898/2026.12.03.26369315

**Authors:** Peter Westarp, Kai Michael Schubert, Carolina Ferreira-Atuesta, Xin You Tai, Alexander Köpp, Katharina Schuler, Marian Galovic

**Affiliations:** University Hospital and University of Zurich, Department of Neurology and Clinical Neuroscience Center, Zurich, Switzerland; University of Oxford, Oxford, Oxfordshire, United Kingdom. Department for Continuing Education; Nuffield Department of Clinical Neurosciences; Translational Clinical AI Lab, University Hospital and University of Zurich, Zurich, Switzerland

**Keywords:** Epilepsy, biological ageing, PhenoAge, metabolomics, proteomics, UK Biobank, All of Us

## Abstract

Epilepsy incidence rises in later life and is associated with brain atrophy and premature mortality. Physical frailty is associated with incident epilepsy, but it remains unclear whether biological ageing is accelerated before diagnosis, after it or both. We related clinical, metabolomic, proteomic, organ and cell-type ageing clocks to incident and prevalent epilepsy in 501,954 UK Biobank participants. Accelerated ageing on clinical, metabolomic and proteomic clocks preceded a first epilepsy diagnosis after adjustment for comorbidity, lifestyle and socioeconomic position. Brain proteomic ageing showed the strongest organ association. Neuroaxonal and astroglial injury markers and the neuronal and astrocyte clocks were also associated with incident epilepsy. UK Biobank results largely replicated in All of Us. In established epilepsy, proteomic and brain-clock acceleration remained elevated, whereas the PhenoAge difference attenuated after full adjustment. Biological ageing, particularly in brain-related signatures, is associated with epilepsy before and after diagnosis. Its relevance to prevention and disease modification needs further testing.

---

Epilepsy affects around 0.5–1% of the population, or over 50 million people worldwide^1,2^. People with epilepsy show a disproportionate burden of cardiometabolic disease, psychiatric disorders, cognitive decline and brain volume loss^3,4^. At the molecular level, recurrent seizures have been linked bidirectionally to systemic inflammation and oxidative stress^5–7^, mitochondrial dysfunction^8^ and cellular senescence pathways^9,10^. Brain tissue-specific DNA methylation clocks showed accelerated epigenetic ageing in the brains and blood of people with epilepsy in tertiary centres. Similar brain tissue patterns were reproduced in an mTOR-driven mouse model^11^. Blood epigenetic age acceleration has since been reported in a small cohort of adults with drug-resistant epilepsy undergoing a ketogenic diet^12^. These studies suggest that ageing biology is altered in epilepsy, but methylation-based evidence remains limited to small clinical cohorts.

Biological-age clocks use routine blood tests, DNA methylation, metabolites or circulating proteins to estimate biological age. Clinical, metabolomic and proteomic clocks such as PhenoAge, MetaboAge and ProtAge capture different aspects of systemic ageing^13–16^. Proteomic clocks can also capture signatures associated with individual organs and cell types, allowing systemic and tissue-related ageing to be studied in the same blood sample^17,18^.

Accelerated biological ageing is associated with mortality, shorter survival and age-related disease across these molecular layers^13,15,16,18^. Clinical biomarker-based measures have been linked to neurological outcomes, including dementia and stroke^19,20^, while organ-resolved studies connect brain-age signatures to neurodegeneration and longevity^17,21–23^. These associations make ageing clocks useful for studying vulnerability to disease, beyond estimating chronological age.

Epilepsy incidence rises after midlife, when vascular injury, inflammation and multimorbidity become more common^4,24^. Frailty has been linked to incident epilepsy^25,26^, but it remains unclear whether blood-based ageing measures are elevated before an epilepsy diagnosis, after it or both.

We used data from UK Biobank^27,28^ and the All of Us Research Program to test whether higher biological age precedes a first recorded epilepsy diagnosis. We compared associations across systemic, organ and cell-type clocks and assessed their replication in All of Us. We also examined whether participants with prevalent epilepsy (diagnosed at or before baseline) had accelerated biological ageing, and whether these blood-based ageing estimates are attenuated with comorbidity, lifestyle and treatment adjustment. Finally, we tested whether EpiAge, a compact epilepsy-targeted clock, had a stronger association with later epilepsy than general-purpose clocks.

## Results

### Study population

Of 501,954 UK Biobank participants, 5,445 had established epilepsy (diagnosed at or before baseline) and 3,569 had incident epilepsy (first diagnosed after baseline), for a total of 9,014 recorded diagnoses. The other 492,940 had no recorded epilepsy. Sample size varied by clock because not all participants had the required blood markers (Figure 1; Methods). Participants with epilepsy had more comorbidity and socioeconomic disadvantage than those without recorded epilepsy (Tables 1 and 2). Supplementary Table S1 reports baseline covariates for participants with valid PhenoAge. Unless stated otherwise, hazard ratios (HRs) are per standard deviation higher baseline clock acceleration and are reported with 95% confidence intervals (CIs).

**Figure 1:**
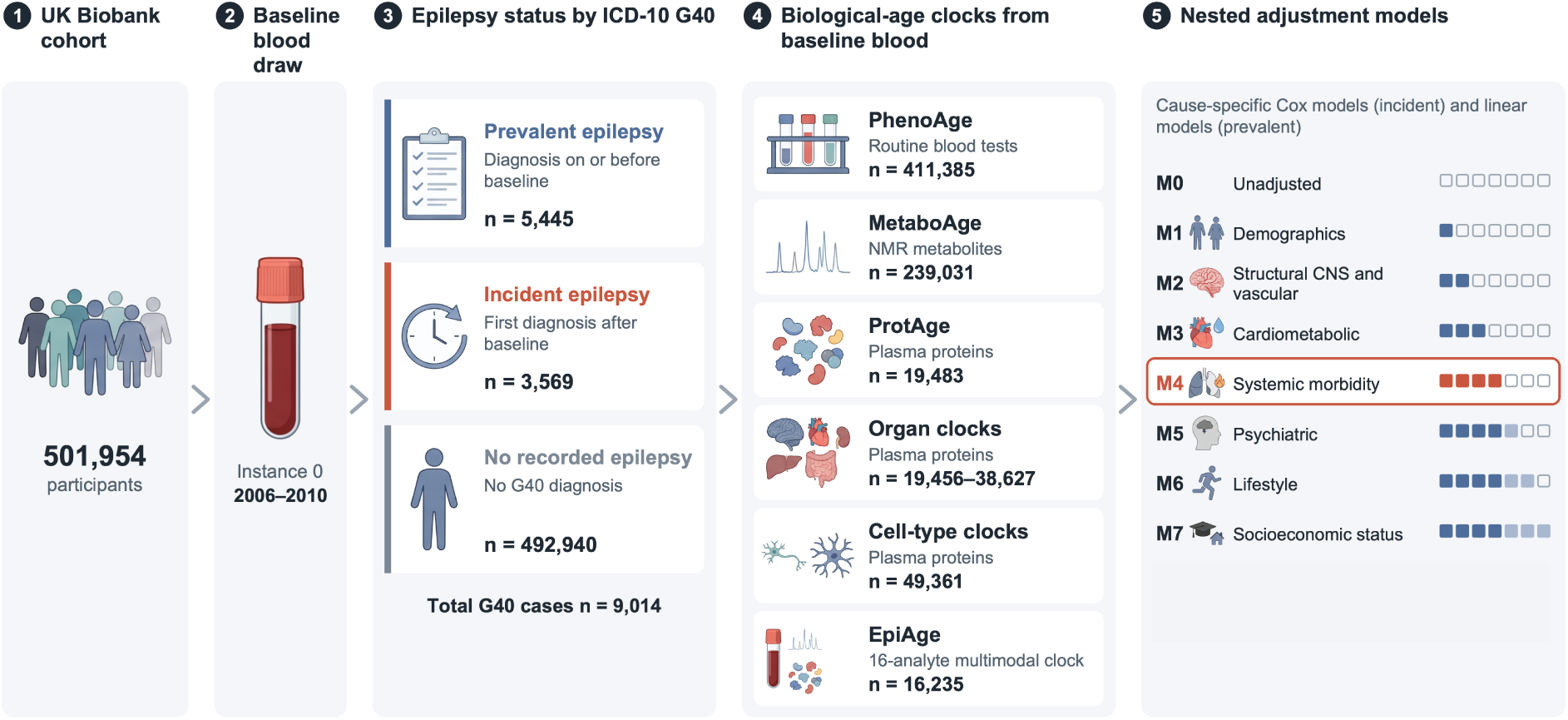
Study design. UK Biobank participants were grouped by ICD-10 G40 diagnosis relative to baseline (instance 0, 2006–2010): established epilepsy, incident epilepsy, or no recorded epilepsy. Biological-age clocks were derived from baseline blood. Sample sizes refer to incident-analysis cohorts before model-specific covariate exclusions; the EpiAge count is the age-fit sample. Cause-specific Cox models assessed incident epilepsy and linear models assessed established epilepsy. In the M0–M7 ladder, filled squares show covariate blocks included in each model. M4 (demographics and medical comorbidity) is primary; M5–M7 additionally adjust for psychiatric morbidity, lifestyle and socioeconomic position and may over-adjust. Created in BioRender.

**Table 1:** Baseline characteristics by ICD-10 G40 epilepsy status. Counts, age, sex, BMI, Townsend deprivation, PhenoAgeAccel, and antiseizure medication (ASM) are from the full UK Biobank extract before clock-specific complete-case filters. PhenoAge analytic *n* and current smoking are among participants with a valid PhenoAge score. Continuous variables are mean *±* SD.

|  | Prevalent G40 | Incident G40 | Never epilepsy |
|---|---|---|---|
| *n* (full extract) | 5,445 | 3,569 | 492,940 |
| PhenoAge analytic *n* | 4,482 | 2,918 | 408,515 |
| Age at baseline (years) | 56.0 ± 8.1 | 58.9 ± 7.8 | 56.5 ± 8.1 |
| Female, n (%) | 2741 (50.3%) | 1680 (47.1%) | 268626 (54.5%) |
| BMI (kg/m<sup>2</sup>) | 27.9 ± 5.3 | 28.1 ± 5.2 | 27.4 ± 4.8 |
| PhenoAgeAccel (years) | -1.3 ± 6.4 | -0.5 ± 6.8 | -2.1 ± 5.7 |
| Townsend deprivation index | -0.5 ± 3.4 | -0.7 ± 3.4 | -1.3 ± 3.1 |
| Current smoker, n (%) | 651 (14.5%) | 421 (14.4%) | 42,737 (10.5%) |
| Any ASM, n (%) | 3478 (63.9%) | 405 (11.3%) | 7960 (1.6%) |

**Table 2:** Prevalent-at-baseline comorbidities by ICD-10 G40 epilepsy group among participants with valid PhenoAge. Values are n (%).

| Variable | Prevalent epilepsy<br>(n=4,482) | Incident epilepsy<br>(n=2,918) | Never epilepsy<br>(n=408,515) |
|---|---|---|---|
| Cardiometabolic | 1,788 (39.9%) | 1,469 (50.3%) | 142,436 (34.9%) |
| Diabetes | 274 (6.1%) | 312 (10.7%) | 20,998 (5.1%) |
| Hypertension | 1,315 (29.3%) | 1,129 (38.7%) | 109,305 (26.8%) |
| Hypercholesterolaemia | 846 (18.9%) | 708 (24.3%) | 61,627 (15.1%) |
| Cardiovascular disease | 391 (8.7%) | 334 (11.4%) | 22,420 (5.5%) |
| Psychiatric | 805 (18.0%) | 470 (16.1%) | 44,784 (11.0%) |
| Depression | 643 (14.3%) | 357 (12.2%) | 34,352 (8.4%) |
| Bipolar disorder | 39 (0.9%) | 38 (1.3%) | 1,329 (0.3%) |
| Anxiety | 276 (6.2%) | 172 (5.9%) | 15,689 (3.8%) |
| CNS structural/vascular | 569 (12.7%) | 255 (8.7%) | 8,855 (2.2%) |
| Stroke/TIA | 481 (10.7%) | 214 (7.3%) | 8,131 (2.0%) |
| Intracerebral haemorrhage | 45 (1.0%) | 12 (0.4%) | 261 (0.1%) |
| TBI | 44 (1.0%) | 13 (0.4%) | 457 (0.1%) |
| Brain tumour | 53 (1.2%) | 20 (0.7%) | 212 (0.1%) |
| Dementia | 9 (0.2%) | 18 (0.6%) | 133 (0.0%) |
| Chronic inflammatory/autoimmune | 269 (6.0%) | 179 (6.1%) | 19,362 (4.7%) |
| Rheumatoid arthritis | 78 (1.7%) | 61 (2.1%) | 5,442 (1.3%) |
| SLE | 17 (0.4%) | 7 (0.2%) | 596 (0.1%) |
| IBD | 63 (1.4%) | 56 (1.9%) | 4,726 (1.2%) |
| Psoriasis | 124 (2.8%) | 70 (2.4%) | 9,242 (2.3%) |
| Chronic organ dysfunction | 421 (9.4%) | 289 (9.9%) | 22,730 (5.6%) |
| CKD | 82 (1.8%) | 84 (2.9%) | 5,530 (1.4%) |
| Chronic liver disease | 118 (2.6%) | 47 (1.6%) | 3,883 (1.0%) |
| COPD | 247 (5.5%) | 172 (5.9%) | 14,185 (3.5%) |

### Systemic ageing precedes incident epilepsy

Higher acceleration on each systemic clock predicted a first epilepsy diagnosis (Figure 2a). In the primary comorbidity-adjusted model, HRs were 1.20 (1.17–1.24) for PhenoAge, 1.18 (1.13– 1.23) for MetaboAge and 1.29 (1.11–1.51) for ProtAge. After further adjustment for psychiatric morbidity, lifestyle and socioeconomic status (M7; see Covariate selection in Methods), HRs were 1.16 (1.13–1.20), 1.13 (1.08–1.19) and 1.28 (1.10–1.49), respectively. Sample sizes ranged from 19,483 for ProtAge to 411,385 for PhenoAge (Supplementary Table S2). In separate linear analyses, we tested whether PhenoAge differences by later epilepsy status were sensitive to physical-activity data handling or exclusion of baseline central nervous system or vascular disease (Extended Data Fig. 2).

**Figure 2:**
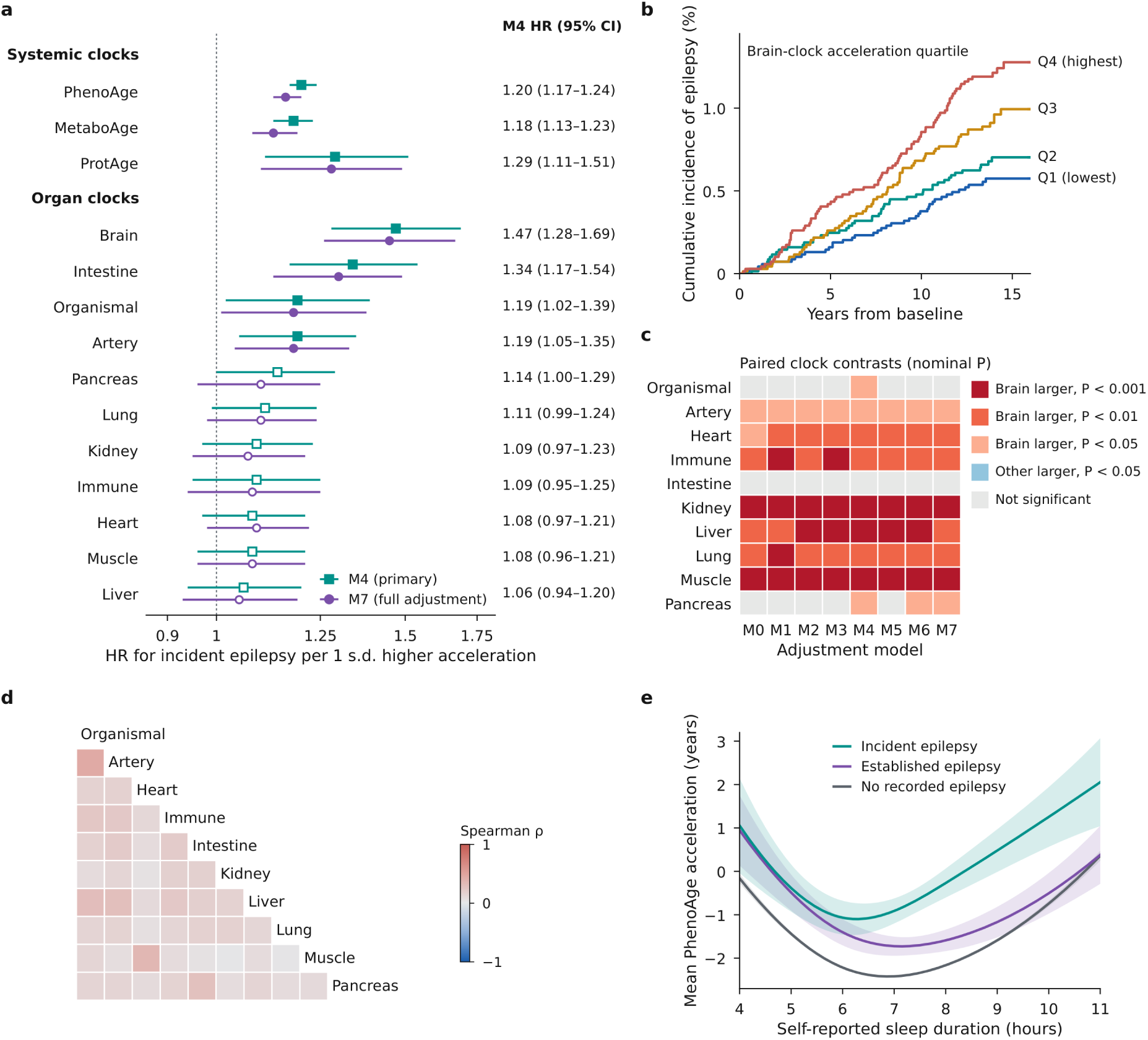
Biological ageing before a first epilepsy diagnosis in UK Biobank. **a**, Cause-specific Cox hazard ratios (HRs) per 1 s.d. higher baseline acceleration at the primary comorbidity-adjusted model (M4) and the fully adjusted model (M7); bars, 95% confidence intervals. **b**, Cumulative incidence of epilepsy by quartile of brain-clock acceleration, accounting for the competing risk of death. **c**, Within-participant comparisons of brain and comparator clock associations across M0–M7; colours show direction and nominal paired *P*-value bands. **d**, Spearman correlations among the displayed organ clocks. **e**, Unadjusted natural cubic splines for mean PhenoAge acceleration by self-reported sleep duration and epilepsy group; shading, pointwise 95% confidence intervals.

### Brain and intestinal clocks show the largest organ associations

The brain clock had the largest organ-specific association with incident epilepsy (M4 HR 1.47, 95% CI 1.28–1.69; M7 HR 1.45, 1.26–1.67). Intestinal, organismal and arterial clocks were also associated across adjustment levels (Fig. 2a). At M4, the brain clock had a larger incident association than seven of ten comparators after correction for multiple comparisons; differences from the intestine, organismal and pancreas clocks were not significant. Figure 2c shows the nominal paired tests; Fig. 2d shows the correlations among the displayed organ clocks.

Alongside the organ-clock comparisons, we explored whether sleep duration, a lifestyle measure previously linked to biological ageing, was associated with PhenoAge acceleration across epilepsy groups. In unadjusted analyses, all three groups showed a U-shaped association between sleep duration and PhenoAge acceleration (Fig. 2e), consistent with the U-shaped pattern reported for other biological ageing measures^29^. The fitted curves differed overall (global spline interaction *p* = 0.0052). Their estimated minima were at approximately 7.2 hours in established epilepsy, 6.3 hours in incident epilepsy and 6.9 hours in participants without recorded epilepsy. The incident curve rose most steeply toward longer sleep. In established, incident and no recorded epilepsy, respectively, spline nonlinearity *p* values were 6.6 *×* 10*^−^*^15^, 7.6 *×* 10*^−^*^7^ and *<* 10*^−^*^16^. Quadratic terms were positive in the same group order (*p* = 3.6 *×* 10*^−^*^14^, 8.4 *×* 10*^−^*^5^ and *<* 10*^−^*^16^).

### Neuronal and astrocyte clocks and brain proteins

Among 49,361 participants with 404 incident events, the NEFL–C1QL2 projection-neuron and astrocyte clocks showed prominent associations (M4 HRs 1.44, 1.34–1.54 and 1.35, 1.24–1.47, respectively; Figure 3a,b). Immune and glandular or epithelial clocks also showed associations. Within the brain-clock protein panel, neurofilament light chain (NEFL), glial fibrillary acidic protein (GFAP) and RBFOX3 showed positive associations, whereas several extracellular-matrix proteins and corticotropin-releasing hormone showed inverse associations (Extended Data Fig. 3a).

**Figure 3:**
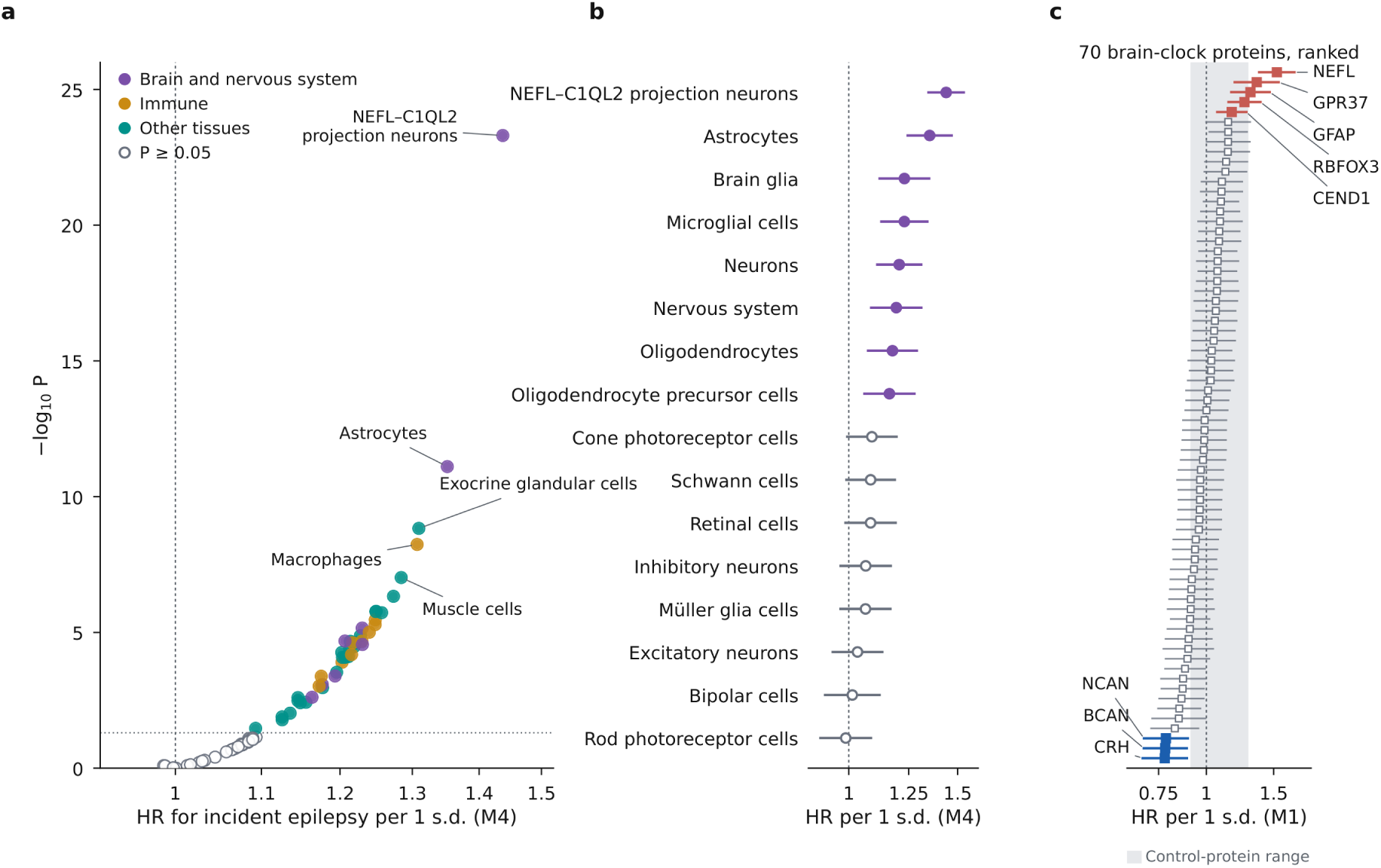
Cell-type proteomic ageing clocks and brain-clock proteins in incident epilepsy. Published Ding Olink weights were applied without re-estimation^18^. **a**, Cause-specific Cox HRs per 1 s.d. higher baseline acceleration against nominal *P* values for 69 clocks (M4; 49,361 participants, 404 events). **b**, Neural and glial clock estimates with 95% confidence intervals. **c**, Ranked per-protein HRs (M1) for the 70 Wang brain-clock proteins; shaded band, 5th–95th percentile of the matched negative-control protein HRs; filled markers indicate BH *q <* 0.05.

### PhenoAge differences in established epilepsy attenuate after adjustment

In prevalent epilepsy, ProtAge and brain-clock acceleration remained elevated at both M4 and M7 (Figure 4a). M4 differences were 0.159 s.d. (0.03–0.29) for ProtAge and 0.33 (0.23–0.44) for the brain clock. PhenoAge acceleration was higher after comorbidity adjustment (M4 difference 0.07 s.d., 0.04–0.10), but not after further adjustment (M7 0.01, *−*0.02 to 0.04). In established epilepsy, psychiatric morbidity, lifestyle and socioeconomic circumstances measured after diagnosis may lie on pathways linking epilepsy to biological ageing; attenuation after M5–M7 adjustment may therefore reflect adjustment for potential mediators.

**Figure 4:**
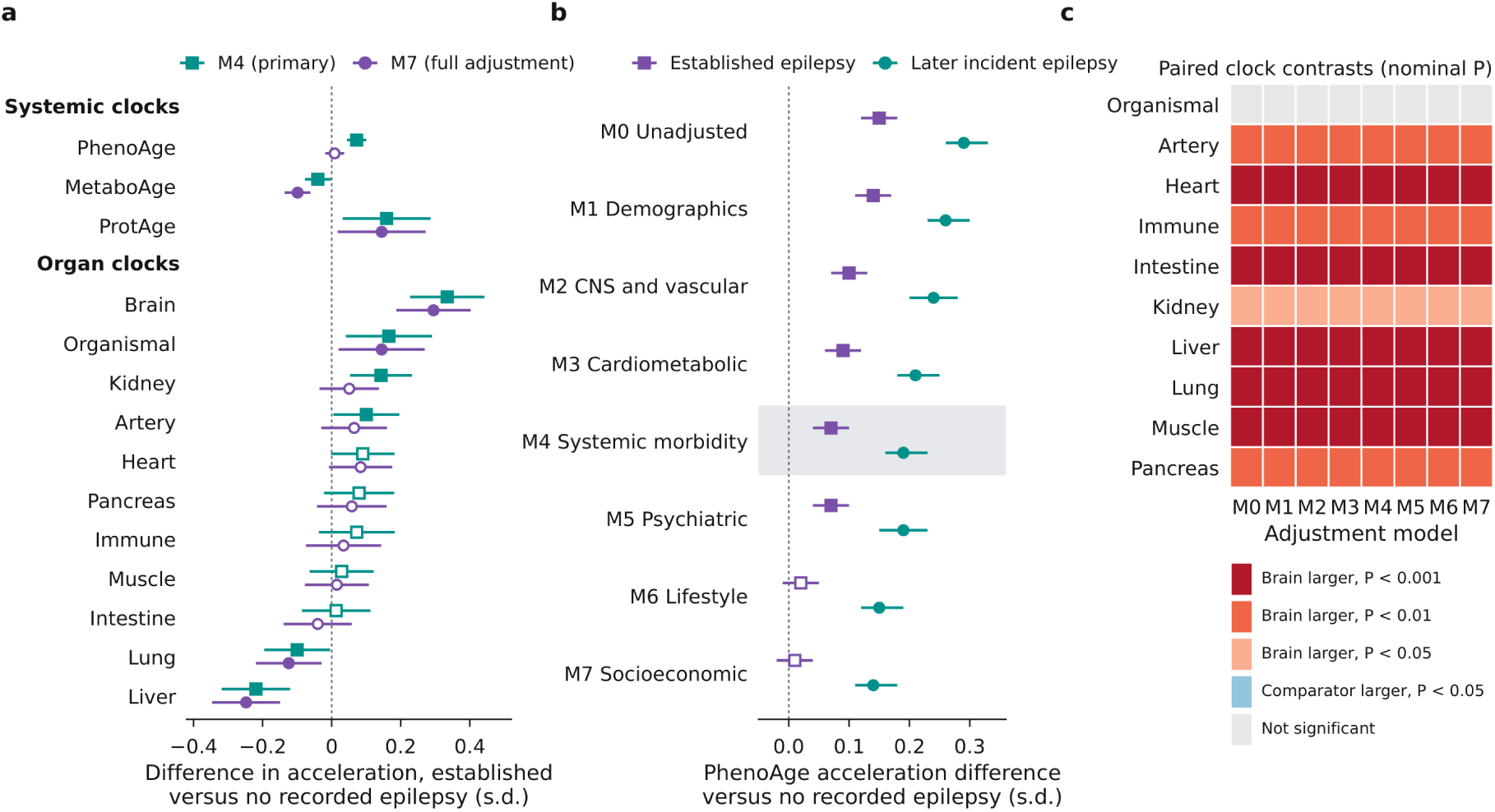
Biological ageing in established epilepsy in UK Biobank. **a**, Differences in baseline acceleration (OLS *β* , s.d. units) between participants with established epilepsy and participants without recorded epilepsy, at M4 and M7. **b**, Sequential M0–M7 PhenoAge contrasts for established and later incident epilepsy versus participants without recorded epilepsy. Bars in **a,b** show 95% confidence intervals. **c**, Paired brain-versus-comparator associations across models, coloured by direction and nominal paired *P*-value band.

MetaboAge and liver-clock acceleration were lower in established epilepsy, mainly among users of antiseizure medications (ASMs). Adjustment for enzyme-inducing ASMs abolished the MetaboAge association and partly attenuated the liver-clock association (Extended Data Fig. 4). Cell-type associations were mixed (Extended Data Fig. 5a,b; Supplementary Note 2).

### Replication in All of Us

Associations between ageing measures obtained at or before the start of follow-up and later recorded epilepsy diagnoses closely matched those in UK Biobank, although PhenoAge estimates were larger (Figure 5; Supplementary Table S12, S13). Follow-up for PhenoAge began after all nine contributing laboratory measurements, with 1,869 incident events (Supplementary Table S11). HRs were 1.32 (1.28–1.37) at M4 and 1.29 (1.24–1.33) at M7. Results remained positive when the nine analytes were measured within *±*7 days of a laboratory anchor date, with follow-up starting on that date (Extended Data Fig. 6).

**Figure 5:**
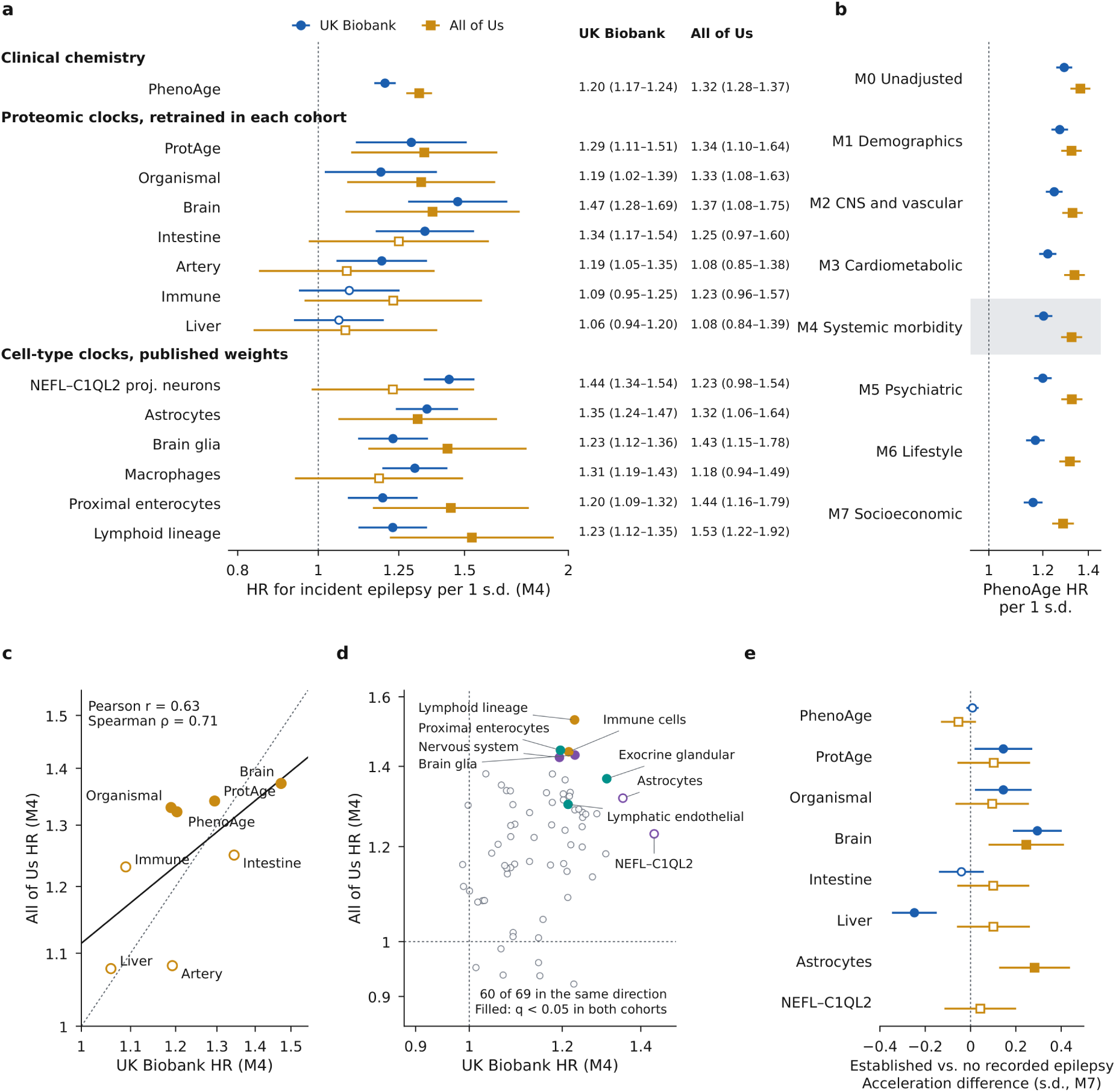
External validation in All of Us. **a**, M4 cause-specific Cox HRs per 1 s.d. higher acceleration in UK Biobank and All of Us. All of Us PhenoAge follow-up begins at completion of the nine-test panel (1,869 events; participant count withheld); the Olink cohort includes 8,457 participants and 66 events. **b**, Sequential PhenoAge estimates (M0–M7). **c**, Cross-cohort concordance of log HRs for PhenoAge, ProtAge and six organ clocks (including the organismal clock). **d**, Concordance for 69 matched cell-type clocks. ProtAge and organ clocks were retrained in All of Us; cell-type clocks used frozen published Ding weights. **e**, M7 acceleration differences for established epilepsy versus participants without recorded epilepsy. Error bars show 95% confidence intervals.

The proteomics sample included 66 incident events. M4 HRs were 1.34 (1.10–1.64) for ProtAge, 1.33 (1.08–1.63) for the organismal clock and 1.37 (1.08–1.75) for the brain clock. The other four organ-clock estimates were positive but imprecise. Of 69 matched cell-type clocks, 60 had associations in the same direction and seven passed false-discovery-rate correction in both cohorts (Extended Data Fig. 7). The astrocyte association was nominally significant (M4 HR 1.32, 1.06–1.64) but did not pass correction (*q* = 0.053). The NEFL–C1QL2 estimate also pointed in the same direction but was not significant (HR 1.23, 0.98–1.54).

After full adjustment and correction for multiple testing, prevalent epilepsy was associated with higher brain-clock acceleration (M7 difference 0.25 s.d., 0.08–0.41) and astrocyte-clock acceleration (0.28, 0.13–0.44) but not with higher PhenoAge acceleration (Supplementary Table S18). Supplementary Note 3 reports further cohort comparisons and sensitivity analyses.

### An epilepsy-targeted EpiAge clock

We developed EpiAge to test whether selecting ageing-related blood markers associated with epilepsy could yield a clock more closely linked to future epilepsy risk than general-purpose ageing clocks. EpiAge combined 16 blood analytes selected for their association with incident epilepsy into a chronological-age predictor, trained and evaluated by five-fold cross-validation with the panel fixed. Acceleration derived from those out-of-fold age predictions showed the largest prospective association among all clocks (M4 HR 2.13, 1.74–2.59; M7 HR 2.09, 1.71– 2.55; 16,233 participants, 139 events; Fig. 6b). Applied to prevalent cases, EpiAge remained elevated across adjustments (M4 difference 0.30 s.d., 0.16–0.44; M7 0.24, 0.10–0.38). Its age-prediction and epilepsy-association profile is shown in Fig. 6c and Supplementary Fig. S5a,b.

**Figure 6:**
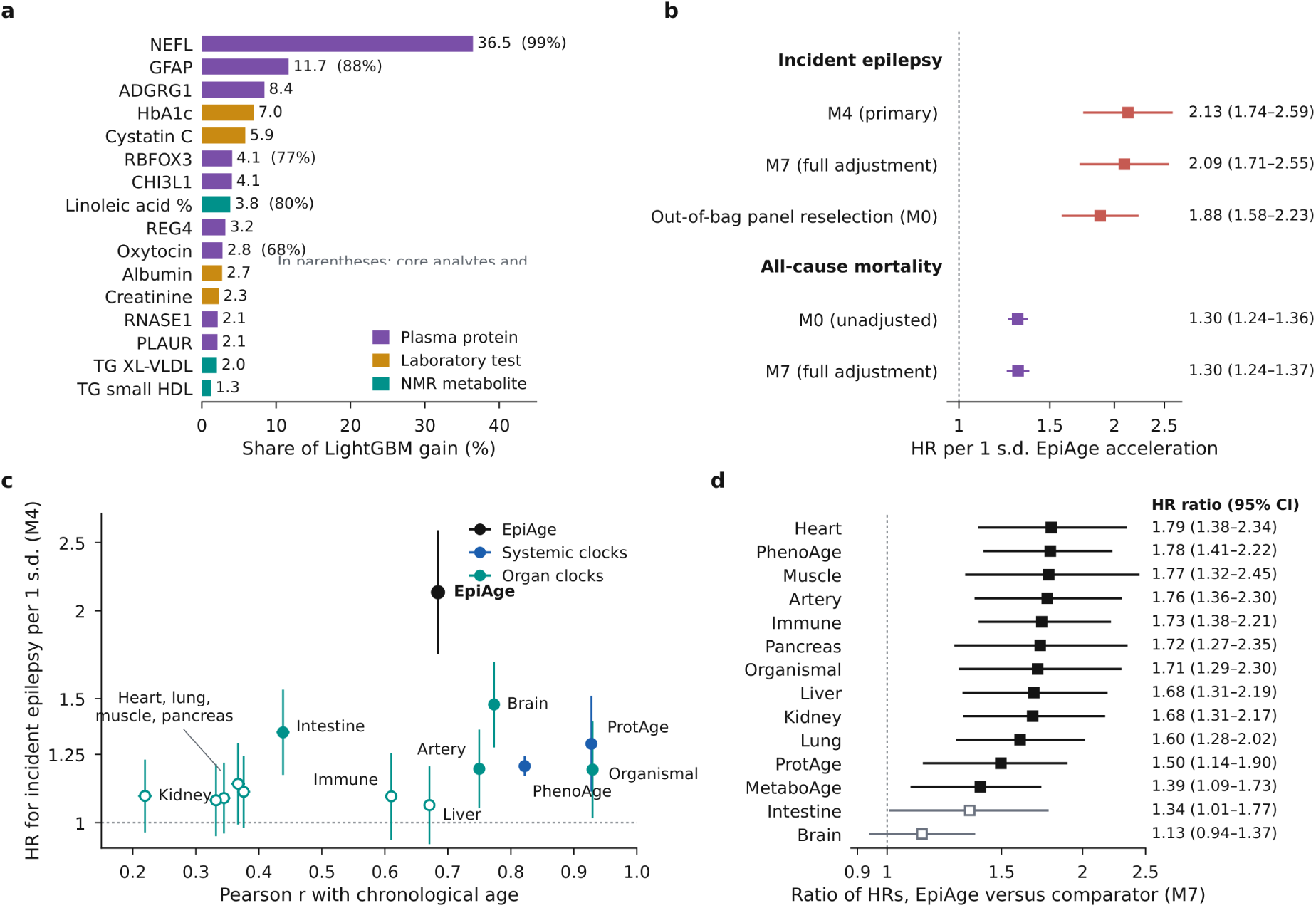
Performance of the 16-analyte EpiAge clock in UK Biobank. **a**, Relative contributions of selected analytes to the age-prediction model. Percentages in parentheses indicate how often core analytes were reselected in bootstrap resamples. **b**, Incident epilepsy and all-cause mortality HRs per 1 s.d. higher acceleration. **c**, Out-of-fold chronological-age prediction accuracy (Pearson *r*) versus M4 incident-epilepsy HR. Age correlations and their 95% confidence intervals use the age-fit samples; hazard ratios use the corresponding M4 analysis samples. **d**, M7 ratios of EpiAge to comparator HRs from paired complete-case analyses. Bars show 95% confidence intervals where displayed.

In an out-of-bag bootstrap, we repeated panel selection with the initial brain-protein ranking fixed. The resulting acceleration scores gave an unadjusted HR of 1.88 (1.58–2.23). In matched participants, EpiAge showed a stronger association than 12 of 14 published clocks, but not the brain or intestinal clocks (Fig. 6d; Supplementary Table S19). We could not evaluate EpiAge in All of Us because the required metabolomic measurements were unavailable. Supplementary Note 1 reports further performance results.

## Discussion

Biological ageing measured in blood was associated with epilepsy before diagnosis and in prevalent disease. Clinical, metabolomic and proteomic ageing preceded a first recorded diagnosis. Among organ clocks, the brain clock showed the strongest association, and clinical and proteomic associations replicated in All of Us. In established epilepsy, brain and systemic proteomic clocks remained elevated, the PhenoAge difference attenuated after full adjustment, and the metabolomic and liver clocks were lower. EpiAge showed the largest prospective association but needs external validation.

Higher biological age preceded a first recorded epilepsy diagnosis across several molecular layers. Proteomic ageing clocks have previously been linked to dementia, cognitive decline and mortality^16–18^. Brain ageing signatures are among those most strongly associated with neurodegenerative disease and longevity^22,23^. Our results extend these observations to epilepsy, a common neurological disease whose incidence peaks in later life but whose relation to biological ageing has rarely been studied. Physical frailty has been associated with incident epilepsy in UK Biobank^25^, and frailty and late-onset epilepsy have been proposed as two clinical faces of biological ageing^26^. Our clocks extend that observation across molecular layers. Epilepsy in older age has also been linked to infection and cardiovascular risk^24^, which may share upstream pathways with accelerated ageing. Arterial ageing was associated with incident epilepsy, plausibly in part through cerebrovascular disease^20,30^.

The brain clock showed the largest association among organ clocks, consistent with evidence of altered brain ageing and progressive cortical change in epilepsy^3,11^. Individual protein analyses showed strong associations for NEFL and GFAP, markers of axonal and glial injury. A proteome-wide UK Biobank analysis also ranked NEFL among the proteins most strongly associated with incident epilepsy^31^. The brain-clock association is consistent with ageing-related injury already underway before diagnosis. Cell-type clocks gave similar results: the neuronal (NEFL–C1QL2) and astrocyte clocks were among those most strongly associated with incident epilepsy in UK Biobank (Figure 3a,b), and the frozen astrocyte clock showed a directionally consistent, nominally significant association in All of Us. Exploratory analyses in All of Us suggested that NfL largely accounted for the NEFL–C1QL2 association, whereas removing GFAP left a similar astrocyte-clock estimate, with substantial uncertainty.

Astrocytes regulate extracellular potassium and glutamate, and disrupted astrocytic homeostasis has been implicated in epilepsy^32^. Experimental reactive astrogliosis can produce spontaneous seizures in mice^33^. This provides biological context for the astrocyte association, although the plasma clock does not directly measure that mechanism. The plasma-based projection-neuron clock does not establish which neuronal subtypes, if any, account for the association. Separate excitatory and inhibitory neuron clocks were not significant in UK Biobank. Benchmarking organ and cell-type clocks against age-prediction-matched random panels would test whether this brain enrichment exceeds what any equally accurate age predictor achieves.

The intestinal clock showed the second-largest organ association and was only weakly correlated with brain acceleration (*ρ ≈* 0.16). In paired tests, the brain association was significantly larger for established epilepsy (Fig. 4c), whereas the difference was not significant for incident epilepsy (Fig. 2c). The intestinal association was mainly attributable to barrier-integrity and chemokine markers, a pattern compatible with proposed gut–immune–brain mechanisms. Previous studies have shown that gut microbiota can modify seizure susceptibility in experimental models^34^, and altered microbial profiles have been reported in drug-resistant epilepsy^35^.

All of Us allowed us to test the findings in a second cohort. UK Biobank participants are healthier, more socioeconomically advantaged and less ethnically diverse than the populations in which a risk marker might be used^36^. By contrast, All of Us deliberately recruits from under-represented groups and ascertains diagnoses from routine health-system records rather than research-grade linkage^37^. The prospective association pattern closely matched between the cohorts despite differences in ancestry composition, healthcare context, laboratory measurement and epilepsy incidence, although PhenoAge effect sizes differed. Higher PhenoAge remained associated with later recorded epilepsy when follow-up started after all nine measurements had been collected. The cell-type clocks provided the strictest test of model transfer because we applied the published coefficients without refitting. Seven matched clocks remained significant after correction for multiple testing in both cohorts. The astrocyte association was directionally consistent and nominally significant in All of Us, whereas the NEFL–C1QL2 association was directionally consistent but not significant.

The analyses of prevalent epilepsy address a long-standing question: whether the disease itself accelerates biological ageing. Brain and ProtAge acceleration remained elevated after comorbidity adjustment, whereas the PhenoAge difference attenuated after additional psychiatric, lifestyle and socioeconomic adjustment. In established epilepsy, these factors were ascertained at baseline, at or after diagnosis, and may partly reflect consequences of the disease, although some may predate epilepsy. Psychiatric symptoms, reduced physical or social activity, and constraints on employment could link epilepsy to poorer health and accelerated ageing. Adjustment for such mediators can remove part of the disease-associated difference, so M5–M7 estimates may understate the overall association rather than provide better control of confounding. The observed attenuation is compatible with mediation but does not quantify direct or indirect effects. Formal mediation analysis would require explicit temporal ordering and assumptions about exposure–mediator and mediator–outcome confounding. Inverse MetaboAge and liver associations were concentrated among enzyme-inducing ASM users. Treatment may therefore also contribute to circulating ageing signatures.

EpiAge shows the strengths and limits of disease-targeted clocks. Selecting a compact panel can concentrate an association without identifying an epilepsy-specific ageing mechanism. The brain and intestinal clocks remained associated with epilepsy in joint models with EpiAge. This suggests that the selected panel does not capture all relevant biological information. The age models held out participants, but outcome-informed analyte selection used a sample that included those in the primary survival analysis and may have inflated the association. The out-of-bag analysis addressed part of this concern by repeating analyte selection in a bootstrap analysis. We have not yet tested the association of EpiAge and Epilepsy in an independent cohort.

Our findings are consistent with a role for accelerated biological ageing in epilepsy risk but do not establish causality. Several alternative explanations remain plausible. Baseline blood profiles may reflect shared upstream risk factors, subclinical vascular or neurodegenerative disease, inflammatory vulnerability, medication exposure for non-epilepsy indications, or early disease biology that had not yet been clinically recorded. Diagnostic latency is especially important: “incident” epilepsy in registry data means first recorded diagnosis after baseline, not necessarily biological onset. Intervening stroke, dementia, or other acquired brain injury may also lie on the pathway from biological ageing to late-onset epilepsy, but these analyses cannot determine whether such events mediate the association. The persistence of associations after adjustment and after exclusion of baseline structural CNS and vascular disease reduces, but does not eliminate, these concerns, and external validation does not resolve them because diagnostic latency and shared upstream risk operate in both cohorts. Furthermore, UK Biobank participants are healthier and less socioeconomically diverse than the source population^36^, which may affect generalisability and absolute risk estimates; the All of Us replication mitigates this concern for the clinical-chemistry result but not for the proteomic results, where the validation cohort contributed only 66 incident events in total.

The validation has three further limitations. First, only the cell-type clocks were transferred with frozen published weights. We retrained ProtAge and the organ clocks in All of Us because fitted UK Biobank weights are not distributed. These comparisons therefore validate analyte panels and clock families rather than specific fitted models. Second, All of Us records education but no usable deprivation index and no usable physical-activity field, so its lifestyle and socioeconomic adjustments differ from those in UK Biobank. The fully adjusted models are similar but not equivalent. Third, All of Us laboratory values arise from routine clinical care rather than a research protocol, with heterogeneous assay platforms and draw timing. In the separate M7-complete status cohort, the nine contributing measurements spanned a median of 1,708 days, so the score is not a contemporaneous baseline measurement. Starting follow-up at panel completion ensures that all contributing measurements precede follow-up, but does not remove this spacing or exclude preclinical disease. Primary incident models used each participant’s final OMOP observation-period end for censoring. The *±*7-day laboratory sensitivity used administrative-horizon censoring and is therefore not fully design-matched to the primary analysis.

Epilepsy classification used ICD-10 G40 in linked records, without systematic adjudication of seizure type, epilepsy syndrome, imaging, EEG, aetiology, or medication indication. G40-based ascertainment may miss true epilepsy cases, including participants recorded only with seizure codes. The primary analyses used baseline clock measurements. An exploratory repeat-assessment subset had few diagnoses after the estimated second visit and did not support reliable estimation of prediagnostic ageing trajectories. Multi-omics analyses necessarily used different sample sizes for routine laboratory tests, metabolomics, and proteomics; notably, the proteomics subset was much smaller than the PhenoAge cohort.

In summary, blood biological ageing precedes a first epilepsy diagnosis, shows distinct organ-related blood signatures in prevalent epilepsy, and can be concentrated in a compact targeted clock. Clinical and proteomic prospective associations generalize to All of Us, and a blood proteomics based brain clock is elevated both before diagnosis and in established epilepsy. Whether ageing clocks improve risk stratification, whether slowing biological ageing modifies epilepsy risk, and whether treating epilepsy slows subsequent ageing, now warrant prospective testing with richer seizure phenotyping and longitudinal omics.

## Methods

### Ethics and reporting

UK Biobank has approval from the North West Multi-centre Research Ethics Committee (21/NW/0157) as a Research Tissue Bank; all participants provided written informed consent. This research was conducted using the UK Biobank Resource under Application Number 221745. The All of Us Research Program is overseen by a central Institutional Review Board; all participants provided informed consent, and analyses of de-identified Controlled Tier data within the Researcher Workbench were conducted under the program’s Data Use and Registration Agreement, for which separate local review was not required. Reporting follows the STROBE guideline for cohort studies.

### Study population

We derived epilepsy and comparison cohorts from the full UK Biobank cohort (*N* = 501,954). We defined epilepsy by ICD-10 code G40 recorded in linked hospital inpatient and related UK Biobank diagnosis fields. Participants with at least one G40 diagnosis type were classified as epilepsy cases (*n* = 9,014; 5,445 prevalent and 3,569 incident), and all other participants were classified as having no recorded epilepsy (*n* = 492,940). Timing used the earliest G40 diagnosis relative to the baseline assessment visit and blood draw (instance 0; 2006–2010): diagnoses on or before baseline defined prevalent epilepsy, and first diagnoses after baseline defined incident epilepsy. Analytic sample sizes then depended on availability of each biological-age clock and on complete-case rules for that clock’s inputs and model covariates (Results; Supplementary Material). Figure 1 summarizes the overall study design.

### PhenoAge and PhenoAgeAccel

We calculated PhenoAge using the established clinical ageing algorithm derived from nine routine blood biomarkers and chronological age^13^. We used biomarkers and age measured at baseline assessment (instance 0): albumin, creatinine, glucose, C-reactive protein, lymphocyte percentage, mean corpuscular volume, red blood cell distribution width, alkaline phosphatase, and white blood cell count. Detailed calculation steps for PhenoAge and PhenoAgeAccel are provided in the Supplementary Material. PhenoAgeAccel (PhenoAge-Gap) was defined as the difference between PhenoAge and chronological age at baseline; higher values indicate a biologically older phenotype than expected for age. For multi-omics clock comparisons we additionally computed residualised PhenoAge acceleration (PhenoAge-Residual) by regression on chronological age and sex. The main UK Biobank multi-clock estimates use the PhenoAge gap (PhenoAge minus chronological age); gap and residual estimates are labelled separately in the supplementary comparisons. The All of Us cross-cohort PhenoAge estimates likewise use the PhenoAge gap, with the same 12.6614-year standard-deviation scale in the first-lab and panel-completion analyses. For incident-epilepsy Cox models, baseline acceleration was z-scored within each analytic cohort and modelled per one standard deviation higher acceleration. Supplementary Table S4 summarizes the clocks’ inputs and training targets.

### Multi-omics biological-age clocks

To test whether prospective epilepsy associations generalise beyond PhenoAge, we used MetaboAge, ProtAge, organ-specific proteomic clocks, and published cell-type proteomic ageing clocks^15–18^.

#### MetaboAge

used the 54 instance 0 Nightingale nuclear magnetic resonance (NMR) biomarkers selected by Zhang et al. for an all-cause mortality score^15^. Non-derived measures in mmol/L, g/L, nm or degrees were log(1+x)-transformed after clipping negative values to zero; ratios and percentages were left unlogged. Each biomarker was z-scored across participants with a non-missing value for that biomarker, and a weighted sum was calculated only for participants with all 54 inputs, using the fixed coefficients listed in Supplementary Table S7. The sum was residualised by linear regression on chronological age, sex, and available NMR batch covariates; residuals were z-scored.

#### ProtAge

applied the Argentieri et al. 204 age-related protein list^16^ (Supplementary Table S8). Published model weights are not distributed, so a chronological-age LightGBM was retrained in UK Biobank Olink instance 0 with Optuna hyperparameter search (200 trials, five-fold inner cross-validation, maximising *R*^2^), five-fold cross-fitted out-of-fold prediction, and listwise complete-case requirements for all 204 age-related proteins. Out-of-fold predicted ages were residualised on chronological age and sex to define proteomic-age **acceleration**.

#### Organ-specific proteomic clocks

applied published age-related protein lists per organ^17^ (Supplementary Table S9) with the same retraining via Optuna-tuned LightGBM, but on listwise complete-case panel data, per-fold 0–1 median-centred rescaling of panel proteins, and five-fold cross-fitted out-of-fold prediction. Residual organ-clock acceleration was defined by regressing out-of-fold predicted age on chronological age and sex. Paired contrast tests comparing the brain organ clock with each other organ clock within the same participants are described in Statistical analysis and shown in Fig. 4c and Fig. 2c. Training populations, input layers, and prediction targets for each clock family are summarized in Supplementary Table S4.

#### Cell-type proteomic ageing clocks

applied published coefficients from Ding et al.^18^ without retraining (Supplementary Methods). Plasma NPX values were z-scored within the proteomics cohort; after z-scoring, we set missing values to zero (the cohort mean). Predicted cell ages used published intercepts and sex coefficients (female= 1, male= 0), and age gaps were obtained by LOWESS residualisation of predicted versus chronological age fit on never-epilepsy participants, then z-scored for Cox models.

### EpiAge

We developed EpiAge to test whether an age predictor built from epilepsy-selected blood markers could concentrate the prospective association. Analyte selection targeted the association of age acceleration with incident epilepsy; the fitted age model predicted chronological age. Development included UK Biobank participants without epilepsy at the baseline blood draw and with positive follow-up time. Feature selection used a person-level multimodal discovery overlap of Olink proteomics (NEFL, GFAP, and GPR37 non-missing), all nine PhenoAge clinical chemistry markers, and Nightingale NMR metabolomics *≥*90% complete (*n* = 21,779; 197 incident events). Primary reporting uses the 16-analyte EpiAge panel at M4 (with M0–M7 shown as the sequential ladder). Age-model training and acceleration scoring used the *listwise complete-case* subset with all 16 EpiAge analytes non-missing (*n* = 16,235; 139 incident events); the Cox models used the same participants across adjustment levels, based on eligibility for the fully adjusted model (M7), and included 16,233 participants and the same 139 events. A separate out-of-bag panel-reselection bootstrap assessed internal robustness (Statistical analysis).

Within the discovery overlap, we chose 16 analytes by forward selection in two stages. At each step we (i) predicted chronological age from the provisional panel (analytes already chosen plus the candidate under test) with three-fold out-of-fold Ridge regression, (ii) formed acceleration by residualising predicted age on chronological age and sex, and (iii) selected the analyte that most increased the unadjusted Cox hazard of incident epilepsy per 1 s.d. acceleration. Selection started from an empty panel and stopped at a fixed cap of 16 features (or when the incremental hazard gain fell below 0.005). Each provisional panel was scored only on participants who had non-missing values for all of its features, requiring at least 500 such participants for a feature to be considered.

#### Stage 1 (core panel)

We filtered candidate features by coverage across participants in the cohort: Wang brain organ-clock proteins ranked by incident-epilepsy hazard adjusted for age, sex and ethnicity (top 15), kept if *≥*85% non-missing (three proteins excluded); the nine PhenoAge laboratories, kept if *≥*95% non-missing (all passed); and the top 25 NMR features by unadjusted epilepsy association. The first five analytes on the forward-selection path formed the core: NEFL, linoleic acid as a percentage of total fatty acids, RBFOX3, GFAP, and oxytocin (OXT).

#### Stage 2 (expansion to 16 analytes)

We expanded the candidate feature pool to Olink proteins with *≥*85% coverage across the cohort, ranked by univariate epilepsy association (top 50); PhenoAge laboratories with *≥*90% coverage; manually selected clinical add-ons (HbA1c, cystatin C, GGT, vitamin D) with *≥*70% coverage; and the full Nightingale NMR panel (*∼*234 features) with the 90% participant-level completeness floor. Search was seeded with the five-analyte core and continued to 16 features. The final EpiAge panel was nine proteins (NEFL, RBFOX3, GFAP, oxytocin, REG4, ADGRG1, CHI3L1, PLAUR, RNASE1), four laboratory markers (HbA1c, albumin, creatinine, cystatin C), and three NMR features (linoleic acid percentage; triglycerides in chylomicrons and extremely large VLDL; triglycerides in small HDL).

With the panel fixed, we used five-fold cross-validation stratified by incident epilepsy status. For each fold, we trained LightGBM with fixed hyperparameters to predict chronological age in panel-complete participants in the other four folds and scored panel-complete participants in the held-out fold. Acceleration was the residual from regressing pooled out-of-fold predicted ages on chronological age and sex, standardised to unit variance. Prevalent participants were excluded from discovery and from out-of-fold scoring. For the prevalent-versus-never OLS contrast we applied the fitted LightGBM (trained on discovery complete-case rows) to prevalent complete-case rows and residualised predictions using the age-and-sex coefficients, residual mean and standard deviation estimated from the pooled out-of-fold age predictions, so that applied and out-of-fold *z* scores share one scale. Separate cause-specific Cox models related acceleration to incident epilepsy and to all-cause mortality. For comparison with published clocks, each comparator was scored in its own complete-case sample using the definitions above. Landmark discrimination was evaluated in two designs: (i) per clock on that clock’s own complete-case sample and (ii) on a matched intersection with non-missing acceleration for EpiAge, PhenoAge, MetaboAge, ProtAge, and the brain organ clock.

### Covariate selection

Covariates were taken from UK Biobank baseline (instance 0), before recorded diagnosis for incident epilepsy and at or after recorded diagnosis for established epilepsy. Nested models M0–M7 added covariates sequentially: M0, unadjusted; M1, demographics (age, sex, ethnicity); M2, structural CNS and vascular morbidity; M3, cardiometabolic morbidity; M4, systemic morbidity (chronic inflammatory/autoimmune disease and chronic organ dysfunction); M5, psychiatric morbidity; M6, lifestyle (BMI, smoking, alcohol, and IPAQ physical activity level, with missing IPAQ as an explicit category); and M7, socioeconomic status (education and Townsend deprivation index). We used M4 as the primary model to adjust for demographic and medical comorbidity while retaining associations potentially operating through psychiatric morbidity, lifestyle and socioeconomic position. For established epilepsy, these later covariates were ascertained at baseline, at or after diagnosis and may include mediators of the association with biological ageing. We therefore retained M5–M7 as secondary sequential-adjustment analyses to describe attenuation when these potential pathways were included. For incident epilepsy, all covariates were assessed before the first recorded diagnosis, although some may lie on pathways from biological ageing to epilepsy. The named ASM sensitivity adds medication covariates and is not a sequential model block. We used a nested sequence because epilepsy clusters with multi-system morbidity, lifestyle, and socioeconomic disadvantage that may confound or lie on pathways to accelerated ageing; stepwise adjustment shows how each block shifts the estimate. Comorbidities were coded as diagnoses on or before baseline from aggregated primary care, hospital inpatient (ICD-10), and self-reported records (domain definitions and field IDs: Supplementary Methods).

PhenoAge analysis used a complete-case approach for continuous covariates (age, BMI, Townsend deprivation index), while categorical covariates retained missingness via explicit indicator levels; no imputation was performed. For MetaboAge, ProtAge and organ proteomic clocks, we imputed missing BMI and Townsend deprivation index values using the median.

### Statistical analysis

Group comparisons used Student’s or Welch’s *t*-tests as appropriate. Epilepsy-group contrasts in PhenoAgeAccel were estimated with nested ordinary least squares models (M0–M7) on the complete-case cohort defined in Covariate Selection, with missing IPAQ coded as an explicit category.

Among UK Biobank participants without prevalent epilepsy, we fitted cause-specific Cox models with time from baseline assessment to first recorded incident epilepsy and z-scored baseline acceleration (hazard ratios per 1 s.d.). Participants who died without prior incident epilepsy were censored at death. Otherwise, follow-up ended at a common administrative horizon defined as the latest observed post-baseline follow-up time.

Analyses used Python 3.14 with scipy 1.17.1 (two-sample *t*-tests), numpy 2.4.4, pandas 2.3.3, statsmodels 0.14.6 (ordinary least squares), and lifelines 0.30.3 (cause-specific Cox models and Aalen–Johansen cumulative incidence). ProtAge and organ-specific proteomic clocks were retrained with LightGBM 4.6.0, Optuna 4.8.0 (hyperparameter search), and scikit-learn 1.8.0 (cross-validation and out-of-fold prediction). Statistical tests were two-sided at *p <* 0.05.

To test whether the brain organ proteomic clock association differed in magnitude from each other organ clock within the same participants, we used paired contrast models (Fig. 4c and Fig. 2c). For prevalent epilepsy versus never epilepsy, brain and comparator organ accelerations were stacked (two rows per participant) and modelled with a clock-by-epilepsy interaction in ordinary least squares, with standard errors clustered by participant identifier. For prospective incident epilepsy, joint cause-specific Cox models included brain and comparator organ accelerations simultaneously; we tested equality of their log hazard ratios with a Wald test using the model variance–covariance matrix. Benjamini–Hochberg false-discovery-rate adjustment was applied within each analysis and adjustment model across the ten organ comparisons.

For the sleep analysis, unadjusted OLS related baseline PhenoAge acceleration (years) to self-reported sleep duration by G40 status (4,392 established, 2,876 incident and 405,538 without recorded epilepsy). Natural cubic splines used interior knots at 6 and 8 hours and boundary knots at 1 and 23 hours. Nested F-tests compared group-specific curves with a common curve and, within each group, the spline with a linear model. Separate within-group quadratic models tested the squared term.

To compare EpiAge with published clocks on common participants, we intersected each comparator’s analytic cohort with EpiAge’s listwise complete-case sample and tested whether M7 log hazard ratios differed. Primary inference used participant-level bootstrap resampling (400 replicates) with percentile confidence intervals for the hazard-ratio ratio and two-sided bootstrap *p*-values. We applied Benjamini–Hochberg false-discovery-rate adjustment across comparators. Because the intersections contained only 79–139 incident events, granular categorical covariates frequently had no events within a resample, which prevents unpenalised Cox models from converging. For these comparisons we therefore coded ethnicity as White versus non-White or unknown, pooled categorical levels below 1% into the most common level, and applied a weak ridge penalty (0.01) to adjustment covariates only, leaving both clock accelerations unpenalised; all 400 replicates converged for every comparator (Supplementary Table S19). Bootstrap *p*-values of zero are reported as *p <* 1*/*400. Because age accelerations were positively correlated within participants (Pearson *r* up to 0.56 for brain versus EpiAge), bootstrap inference addressed resampling uncertainty beyond independence-assumption Wald tests. Joint two-acceleration Cox models on each intersection tested whether EpiAge and the comparator each remained associated when both accelerations were included. These comparisons and the primary EpiAge hazard ratios used acceleration from the fixed 16-analyte panel and pooled out-of-fold age predictions. To assess sensitivity to panel selection, a separate out-of-bag panel-reselection bootstrap (200 replicates) on the discovery overlap repeated both forward-selection stages and age modelling in each resample, with resampling stratified by incident epilepsy status and the precomputed brain-protein ranking retained for the Stage 1 candidate pool. Age-and-sex residualisation and scaling were fitted from five-fold out-of-fold age predictions within each bootstrap sample, grouping duplicate participant draws in the same fold. The age model fitted on all panel-complete rows in each resample was applied only to participants left out of that resample, using the resample’s residualisation and scaling. We averaged each participant’s available out-of-bag scores and fitted an unadjusted (M0) Cox model and age-and-sex logistic models with and without acceleration at the 15-year horizon. These logistic models were fitted and evaluated on the same landmark-eligible participants; their AUCs are apparent discrimination estimates. The frequency with which each analyte was reselected summarized panel stability.

### External validation in the All of Us Research Program

We sought independent validation in the All of Us Research Program, a United States cohort recruited with deliberate over-representation of groups historically under-represented in biomedical research^37^. We used the Controlled Tier curated data repository (CDR) version C2025Q4R6, which links electronic health records (EHR), survey responses, and Olink plasma proteomics in the OMOP common data model. Analyses were executed inside the All of Us Researcher Workbench; only aggregate estimates left the enclave, and visible exported counts were zero or at least 21, with complementary suppression of some larger counts, in line with the program’s dissemination policy.

#### Baseline and follow-up

Because All of Us laboratory measurements came from routine clinical care, we assembled PhenoAge from each participant’s earliest recorded value for each of the nine analytes. In the primary prospective analysis, follow-up began on the date of the last contributing measurement (panel completion); participants with epilepsy on or before that date were classified as prevalent for this analysis and excluded. Olink follow-up began at plasma collection. Follow-up ended at the earliest incident epilepsy diagnosis, death during observation, or the end of the participant’s last OMOP observation period. Participants without positive observed time after the index were excluded. A PhenoAge sensitivity analysis instead started follow-up at the first contributing laboratory measurement. The nine earliest analytes spanned a median of 1,708 days (IQR 501–3,365) in the available M7-complete status cohort (Supplementary Table S15). Supplementary baseline (Table S14), follow-up, race-stratified, and prevalent summaries describe the cohorts whose follow-up began at the first contributing laboratory measurement. Race was taken from the recorded race category; participants recorded as Hispanic or Latino were assigned to that category regardless of recorded race. Visible exported counts are 0 or at least 21; complementary suppression also withholds some larger counts.

#### Outcome

The primary All of Us outcome was the earliest diagnosis coded in the *source* vocabulary as ICD-10-CM G40.* or ICD-9-CM 345.*, without mapping to standard SNOMED concepts and without expansion to descendant concepts; descendant expansion admitted non-epilepsy source codes (convulsion, migraine, dysautonomia, neuropathy) and was therefore rejected. Timing relative to the analysis-specific index defined prevalent and incident epilepsy. A narrow-window sensitivity selected the date with the largest number of measured analytes (earliest date in a tie), then the nearest measurement of each analyte within *±*7 days of that anchor; this allows up to 14 days between contributing measurements. Follow-up in this separately reported sensitivity began at the selected anchor date and used administrative-horizon censoring, not corrected OMOP censoring.

#### Exposures

PhenoAge was computed using chronological age at the earliest contributing laboratory measurement, the same nine analytes and the same published coefficients^13^. The published Ding cell-type clock weights were applied without refitting^18^. ProtAge and Wang organ clocks were retrained out-of-fold within All of Us on listwise complete-case Olink panels, because final fitted UK Biobank weights are not distributed; these are therefore validations of clock *families* and analyte panels rather than transfers of fitted models. Out-of-fold age-prediction metrics for those retrained clocks are in Supplementary Table S16. Proteomic accelerations were residualised on chronological age and sex and standardized within each clock’s OMOP at-risk sample. PhenoAge acceleration was the PhenoAge-minus-chronological-age gap. PhenoAge panel-completion and first-lab sensitivity estimates use the same 12.6614-year acceleration standard deviation; changing follow-up origin did not change this scale. For prevalent analyses, clock acceleration was the continuous outcome and source-G40 prevalent versus never epilepsy was the exposure in ordinary least squares; for each exposure, M0–M7 used the same participants, based on eligibility for M7, and Benjamini–Hochberg correction was applied within the six Wang clocks, the 74 scored Ding clocks, and the two targeted proteins.

#### Models and comparison

Cause-specific Cox models used the same nested M0–M7 ladder. All of Us records educational attainment but no usable area-deprivation index and no usable physical-activity field, so the lifestyle block (M6) omits physical activity and the terminal block (M7) is an *education-based* socioeconomic adjustment rather than the education-plus-deprivation adjustment used in UK Biobank; M7 estimates are consequently not assumed to be identically adjusted across cohorts. Paired UK Biobank and All of Us estimates were compared on the log-hazard scale, with between-cohort heterogeneity assessed by a two-sided *z* test using the standard errors implied by each confidence interval, and directional concordance assessed by an exact binomial sign test. Cross-cohort Pearson and Spearman correlations of log hazard ratios were restricted to PhenoAge, ProtAge, and organ clocks; cell-type clocks were excluded from those correlations and reported separately as frozen-weight directional transfers. Benjamini–Hochberg false-discovery-rate adjustment was applied separately within each cohort and model across its scored cell-type clock family (69 in UK Biobank; 74 in All of Us).

### Analytic cohorts and clock performance

Each biological-age analysis used the subset of the epilepsy classification with non-missing clock inputs and the covariates required for nested models M0–M7.

#### PhenoAge

Participants missing any of the nine baseline chemistry biomarkers or chronological age, or with invalid PhenoAge scores, were excluded. Sequential OLS then used complete cases on continuous covariates (age, BMI, Townsend) while retaining categorical covariates via explicit missing indicators, yielding *n* = 412,997 for prevalent versus never epilepsy and *n* = 411,385 for incident versus never epilepsy. Prospective Cox models among participants without prevalent epilepsy used the same incident/never analytic frame (*n* = 411,385; 2,918 incident events).

#### MetaboAge

Scoring required non-missing values for all 54 published Nightingale NMR biomarkers at instance 0 (*n* = 241,654: 2,598 prevalent, 1,772 incident, 237,284 never). Incident Cox models were restricted to participants without prevalent epilepsy (*n* = 239,031; 1,772 events), with BMI and Townsend median-imputed and missing IPAQ coded as an explicit category.

#### Proteomics eligibility, ProtAge, and organ clocks

Participants with more than 50% missing among proteins that were *<*20% missing overall were excluded, leaving a proteomics eligibility cohort of *n* = 49,989 (620 prevalent, 404 incident, 48,965 never). ProtAge and Wang organ clocks were then scored only on listwise complete-case protein panels (*n* = 19,724 for the 204-protein ProtAge panel; *n* = 19,705–39,107 by organ panel for training; incident Cox *n* by clock in Supplementary Table S2).

#### EpiAge

Discovery used the multimodal overlap of Olink (NEFL, GFAP, and GPR37 non-missing), all nine PhenoAge laboratories, and Nightingale NMR *≥*90% complete among participants without prevalent epilepsy and with positive follow-up (*n* = 21,779; 197 incident events). Primary acceleration and hazard ratios used the 16-analyte listwise complete-case panel (*n* = 16,235; 139 incident events; M4 and M7 Cox *n* = 16,233 / 139 events).

#### Cell-type clocks

Ding cell-type ageing clocks were applied to the proteomics eligibility cohort after QC filters described in Supplementary Methods (incident Cox *n* = 49,361; 404 events). Detailed missingness by epilepsy group is in Supplementary Table S6.

#### Clock performance

Retrained ProtAge achieved out-of-fold Pearson *r* = 0.93 and *R*^2^ = 0.86 for chronological-age prediction (*n* = 19,724), close to Argentieri et al.^16^ (UK Biobank test *r* = 0.94, *R*^2^ = 0.88; Extended Data Fig. 8a,b). Organ-specific proteomic clocks showed out-of-fold Pearson *r* = 0.22–0.93 across panels and closely tracked Wang et al.^17^ UK Biobank held-out test performance for all panels (Extended Data Fig. 8a). Ninety-five percent confidence intervals for Pearson *r* in Supplementary Fig. S5a,b used the Fisher *z* transformation.

## Data Availability

All data produced in the present study are available upon reasonable request to the authors.

## Data availability

UK Biobank data are available to bona fide researchers on application at https://www.ukbiobank.ac.uk. All of Us data are available to registered researchers through the Researcher Workbench (https://www.researchallofus.org); participant-level data cannot be exported, and all All of Us results reported here are aggregate estimates; visible counts are zero or at least 21, with complementary suppression of some larger counts. Source data (aggregate estimates) for all figures will be provided with the published article.

## Code availability

The analysis code is available from the authors upon reasonable request. Published clock coefficients are those distributed with the cited source papers; ProtAge and organ clocks were retrained as described in Methods.

## AI declaration

Generative AI assisted with drafting and editing manuscript text and with writing and checking analysis code. The icons in the study-design figure (Fig. 1) were generated with BioRender’s AI illustration tool from text descriptions that contained no study data. The authors added the text, numbers and layout and checked them against the manuscript.

## Acknowledgements

We thank the participants of UK Biobank. We gratefully acknowledge All of Us participants for their contributions, without whom this research would not have been possible. We also thank the National Institutes of Health’s All of Us Research Program for making available the participant data examined in this study.

## Extended Data

**Extended Data Fig. 1:**
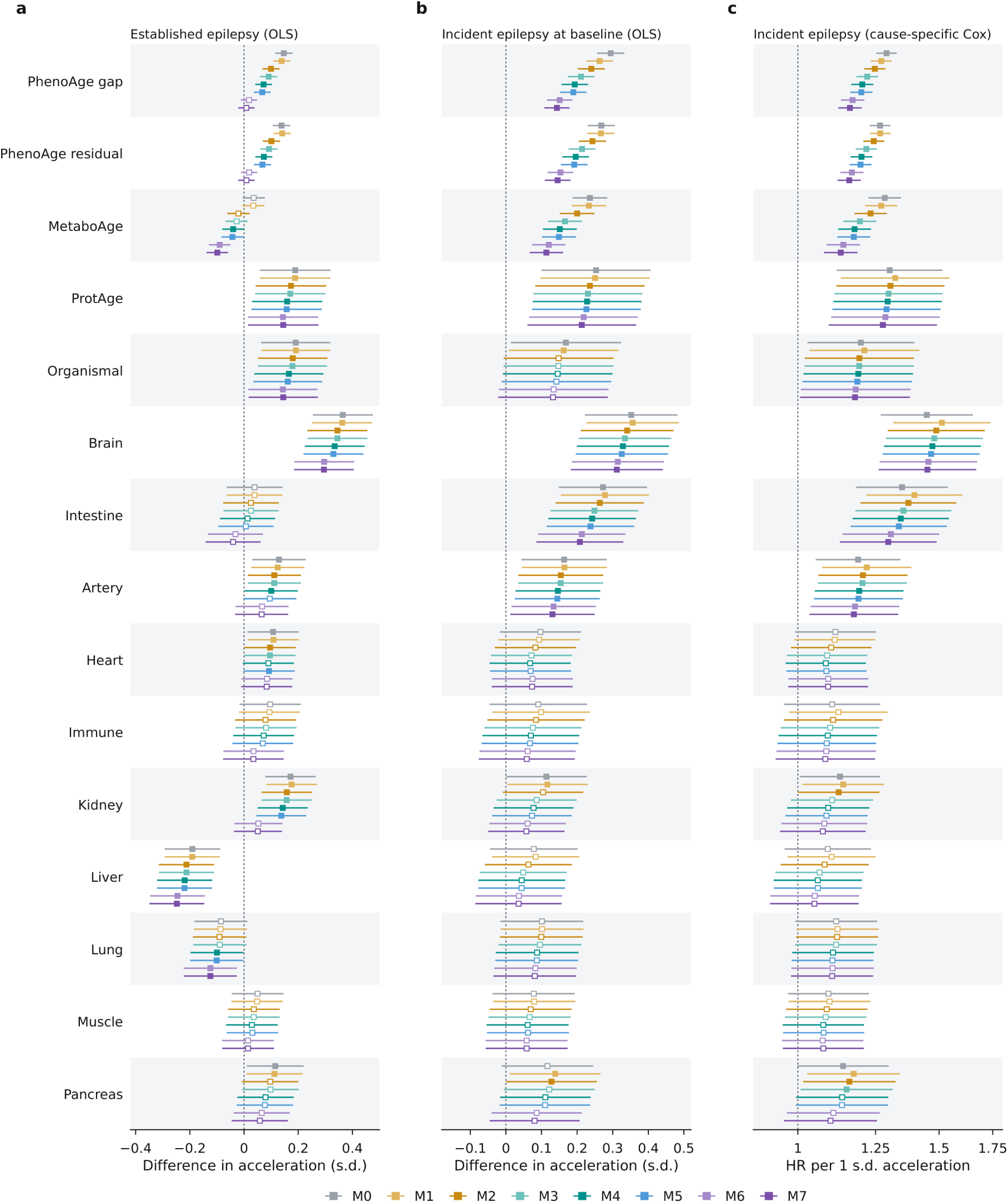
Sequential M0–M7 associations between biological-age clocks and epilepsy. **a,b**, OLS differences in baseline acceleration (s.d. units) for established and incident epilepsy, respectively, versus participants without recorded epilepsy. **c**, Cause-specific Cox hazard ratios for incident epilepsy per 1 s.d. higher baseline acceleration. Horizontal bars show 95% confidence intervals; dashed lines mark the null. Colours and vertical offsets identify models M0–M7, in order from top to bottom within each clock. Filled markers indicate nominal *P <* 0.05. M4 is the primary model.

**Extended Data Fig. 2:**
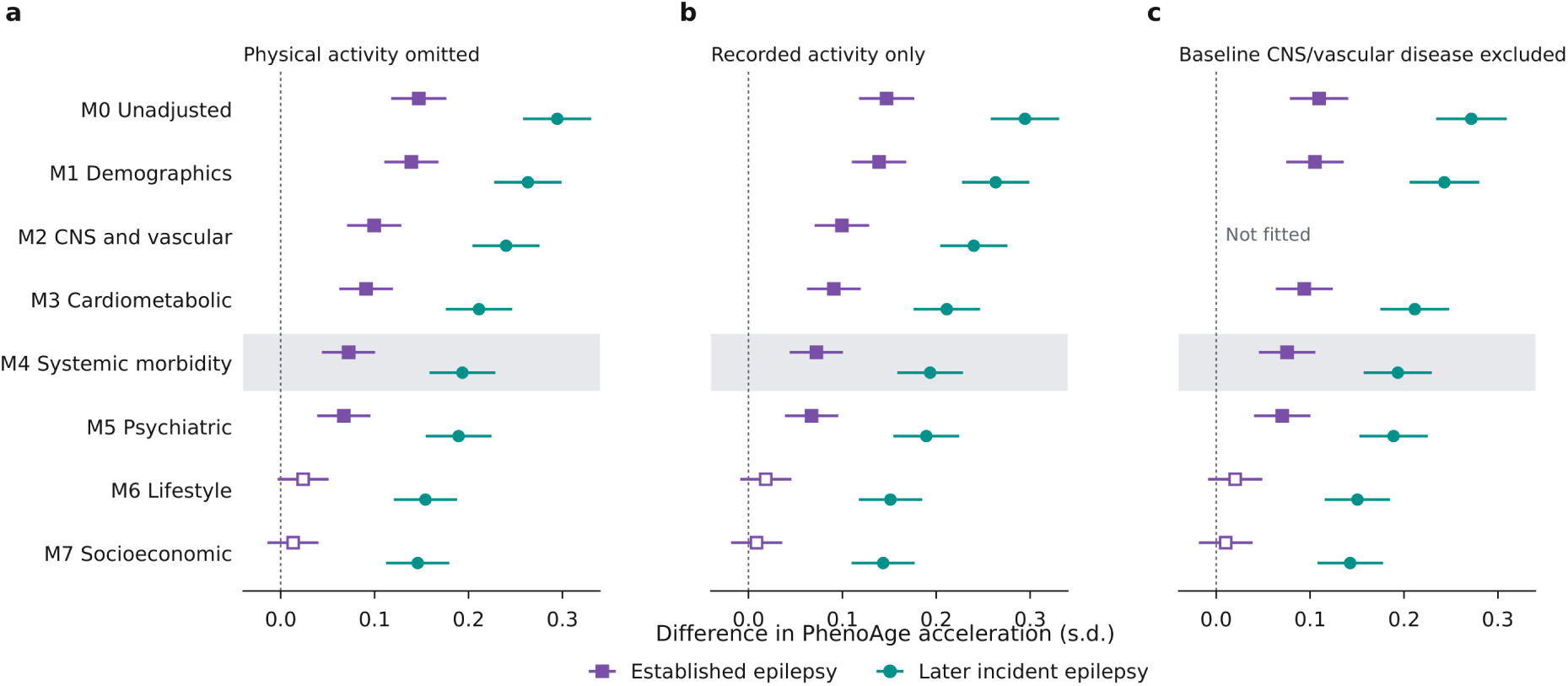
Sensitivity analyses for sequential linear PhenoAgeAccel contrasts versus controls without recorded epilepsy. a, Omit IPAQ from the lifestyle block onward (M0–M7). b, Complete-case IPAQ (observed activity group only; M0–M7). c, Exclusion of participants with prevalent structural CNS or cerebrovascular disease at baseline (fit M0, M1, and M3–M7; omit M2 because CNS disease defines the exclusion). Filled markers indicate nominal *P <* 0.05.

**Extended Data Fig. 3:**
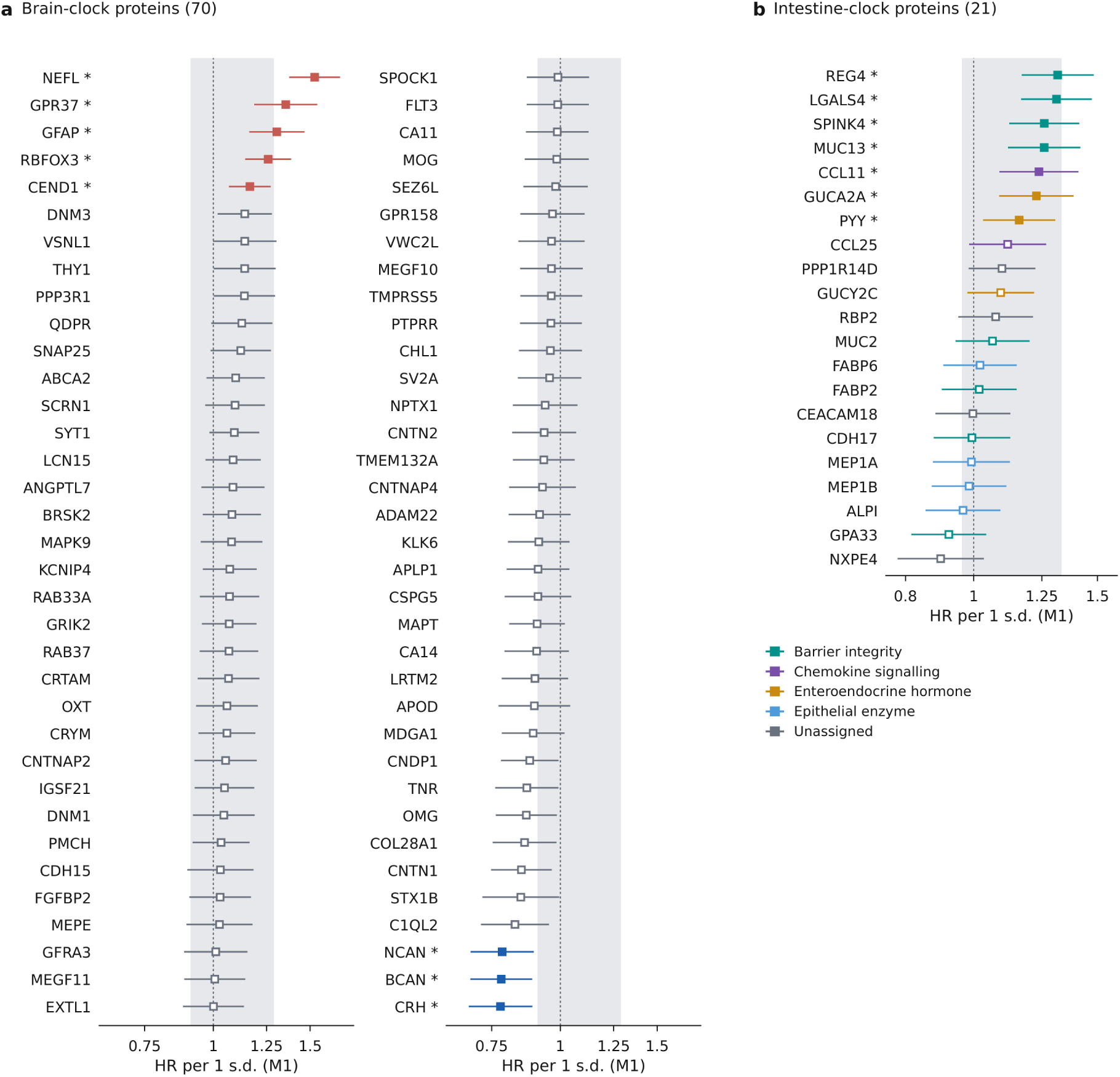
Per-protein associations with incident epilepsy. M1 cause-specific Cox HRs per 1 s.d. higher protein level, with 95% confidence intervals. **a**, 70 Wang brain-clock proteins (*n* = 27,576; 236 events). **b**, 21 intestinal clock proteins, coloured by functional class. Shaded bands show the 5th–95th percentile HRs of the negative controls. Asterisks denote BH *q <* 0.05 within the corresponding protein panel.

**Extended Data Fig. 4:**
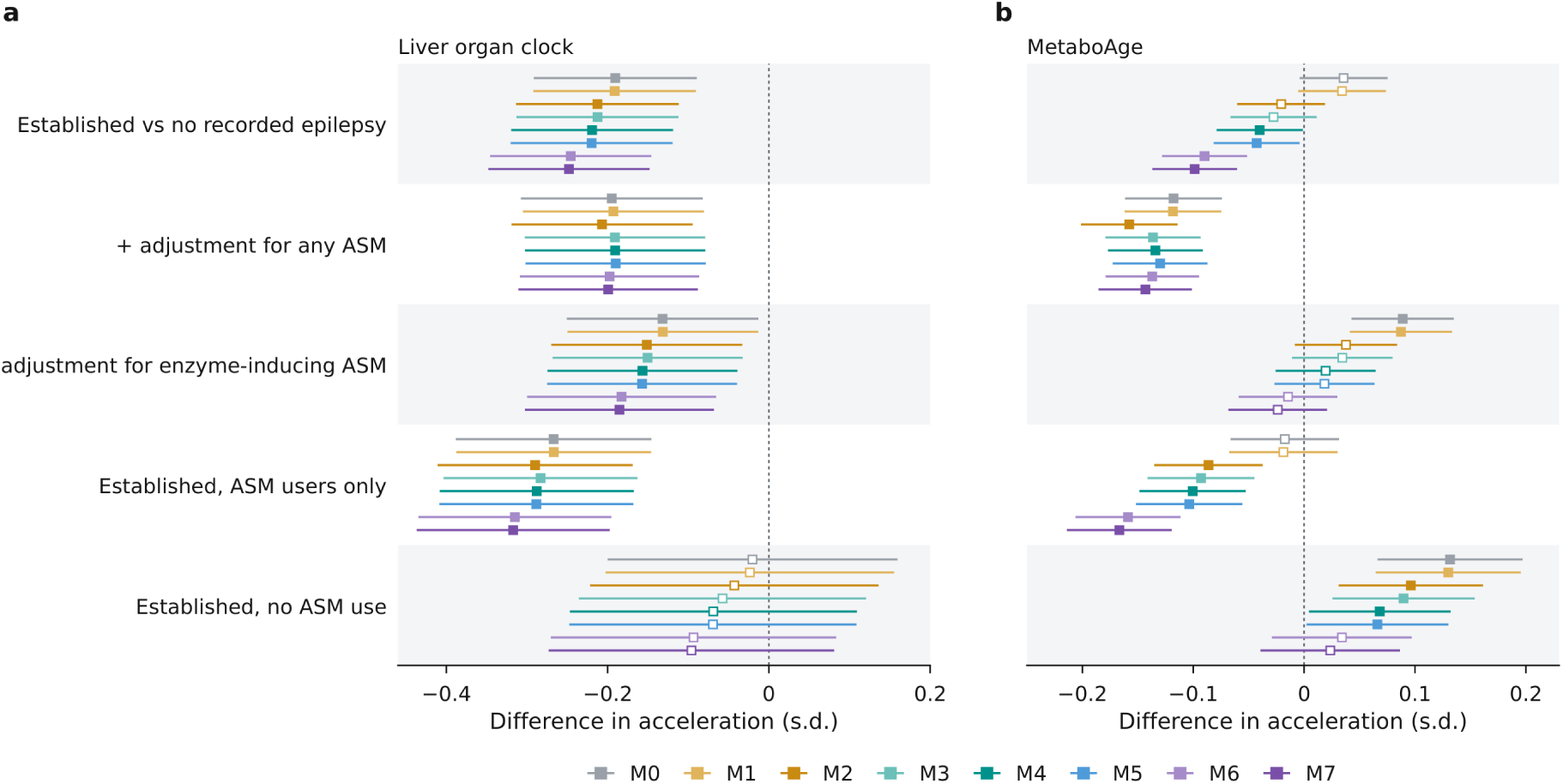
ASM adjustment for inverse liver and MetaboAge associations in established epilepsy. Nested OLS *β* (95% CI) for z-scored acceleration; markers are M0–M7. **a**, Wang liver organ proteomic age. **b**, MetaboAge. Rows: prevalent versus never; plus any ASM or enzyme-inducing ASM; prevalent ASM+ versus never and ASM*−* versus never. Inverse MetaboAge was abolished by enzyme-inducer adjustment and confined to ASM+ participants.

**Extended Data Fig. 5:**
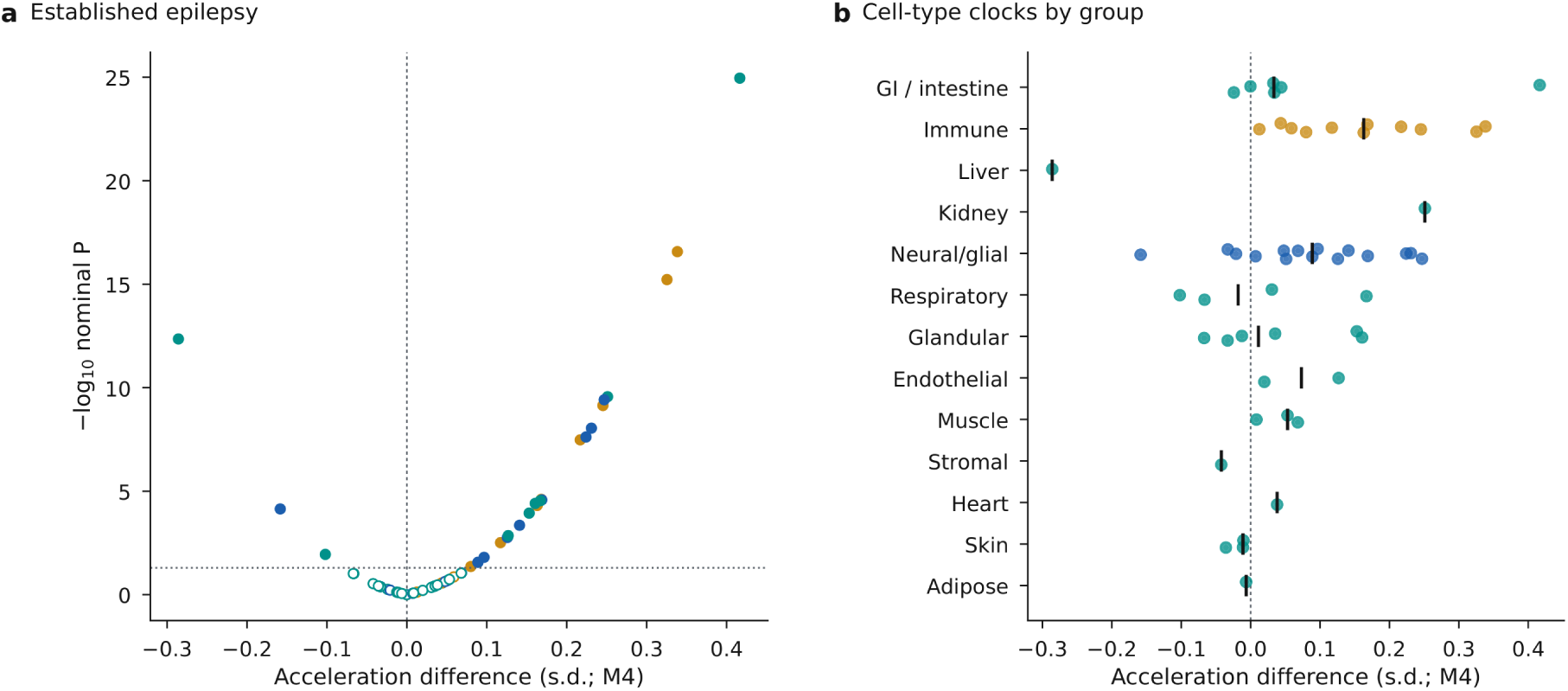
Cell-type clocks in established epilepsy. M4 OLS differences in acceleration between established epilepsy and no recorded epilepsy. **a**, Differences against nominal *P* values; filled symbols, *P <* 0.05. **b**, Differences grouped by tissue or lineage; black ticks indicate group medians.

**Extended Data Fig. 6:**
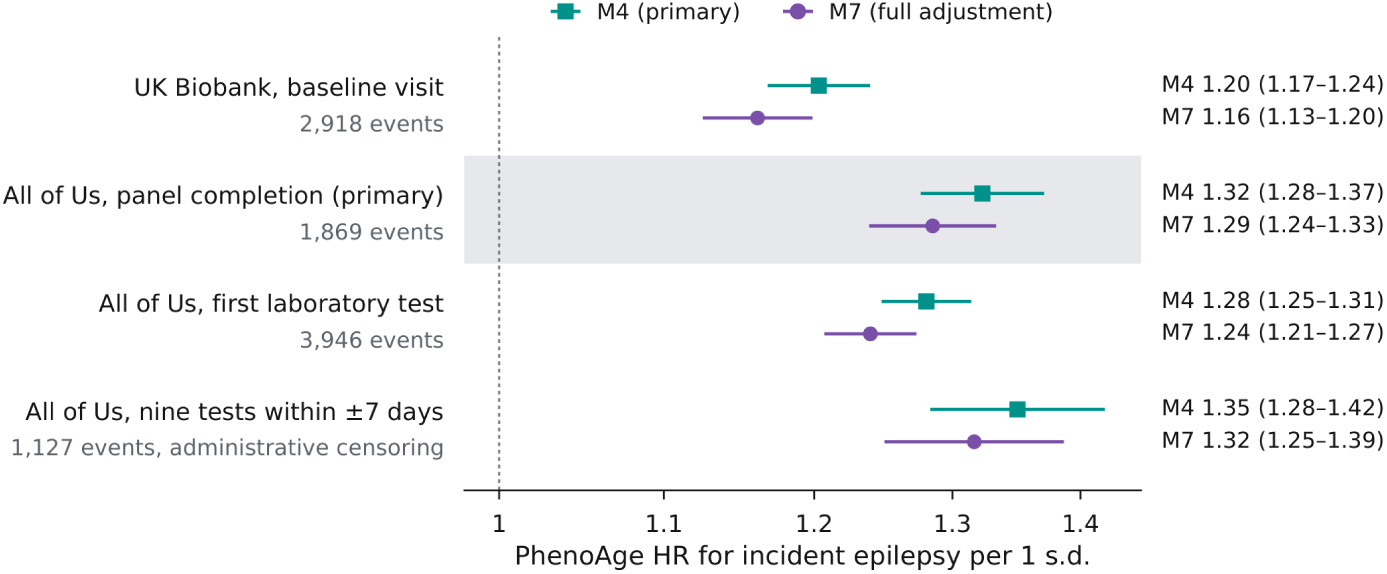
PhenoAge laboratory timing: primary and sensitivity analyses. PhenoAge HRs (95% CIs) per 1 s.d. at M4 (primary comorbidity-adjusted model; teal squares) and M7 (additional psychiatric, lifestyle and socioeconomic adjustment; purple circles) for UK Biobank and three All of Us designs: panel-completion start (primary; 1,869 events), first-lab start (3,946 events), and all nine analytes within *±*7 days of an anchor date (1,127 events). Shading identifies the primary panel-completion design. The first two All of Us designs use OMOP observation-period censoring; the narrow-window sensitivity uses administrative-horizon censoring. The two OMOP designs retain the same 12.6614-year acceleration scale; differences between designs are not formal paired comparisons. Sequential primary M0–M7 ladder: Figure 5b.

**Extended Data Fig. 7:**
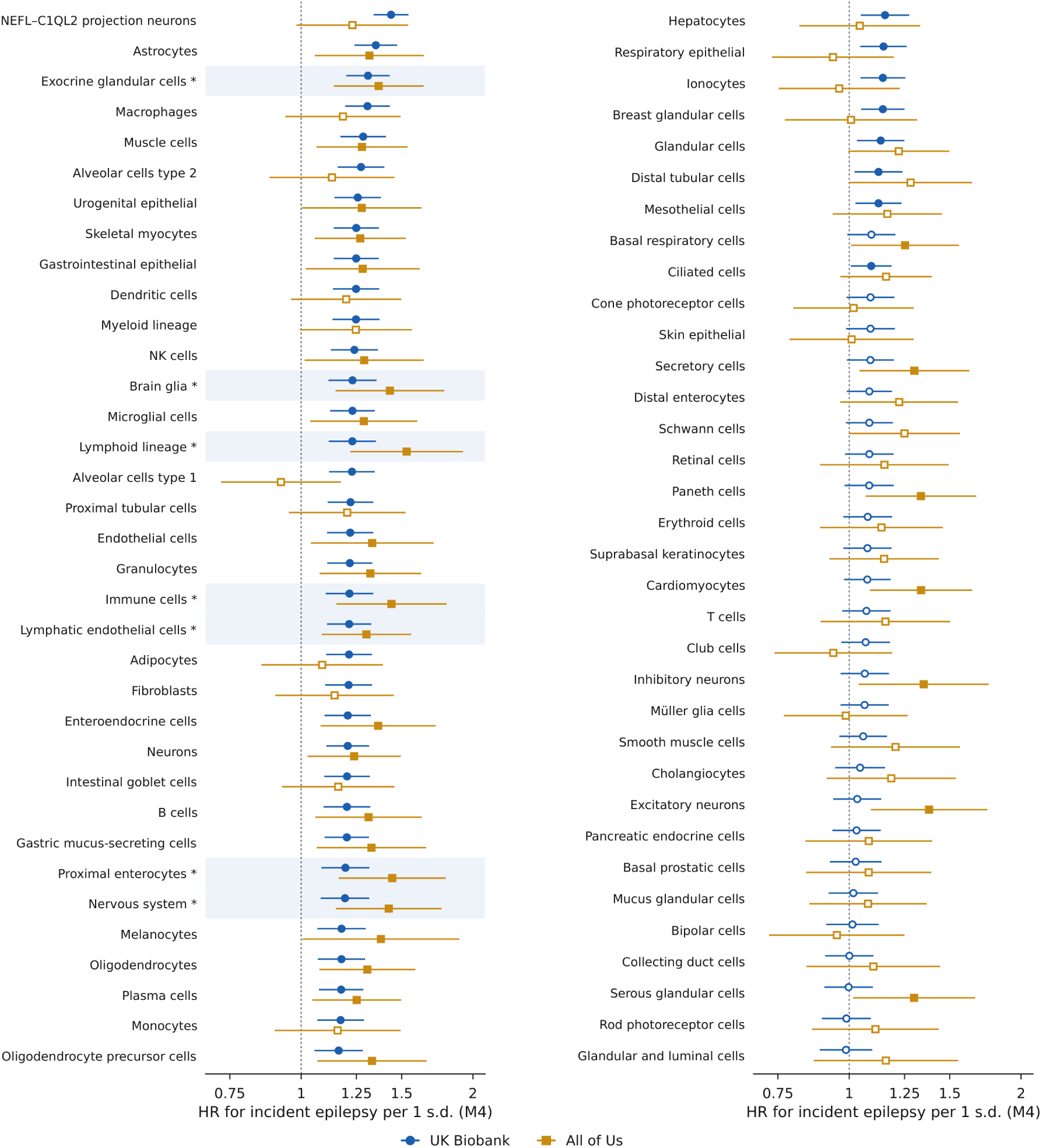
Replication of 69 frozen cell-type proteomic ageing clocks. M4 cause-specific Cox HRs in UK Biobank and All of Us, ordered by UK Biobank HR. Published Ding weights were applied without re-estimation^18^. UK Biobank: 49,361 participants and 404 events; All of Us: up to 8,457 participants and 66 events, with clock-specific event counts withheld. Bars, 95% confidence intervals; shading and asterisks denote the seven clocks with BH *q <* 0.05 in both cohorts. Filled markers indicate nominal *P <* 0.05.

**Extended Data Fig. 8:**
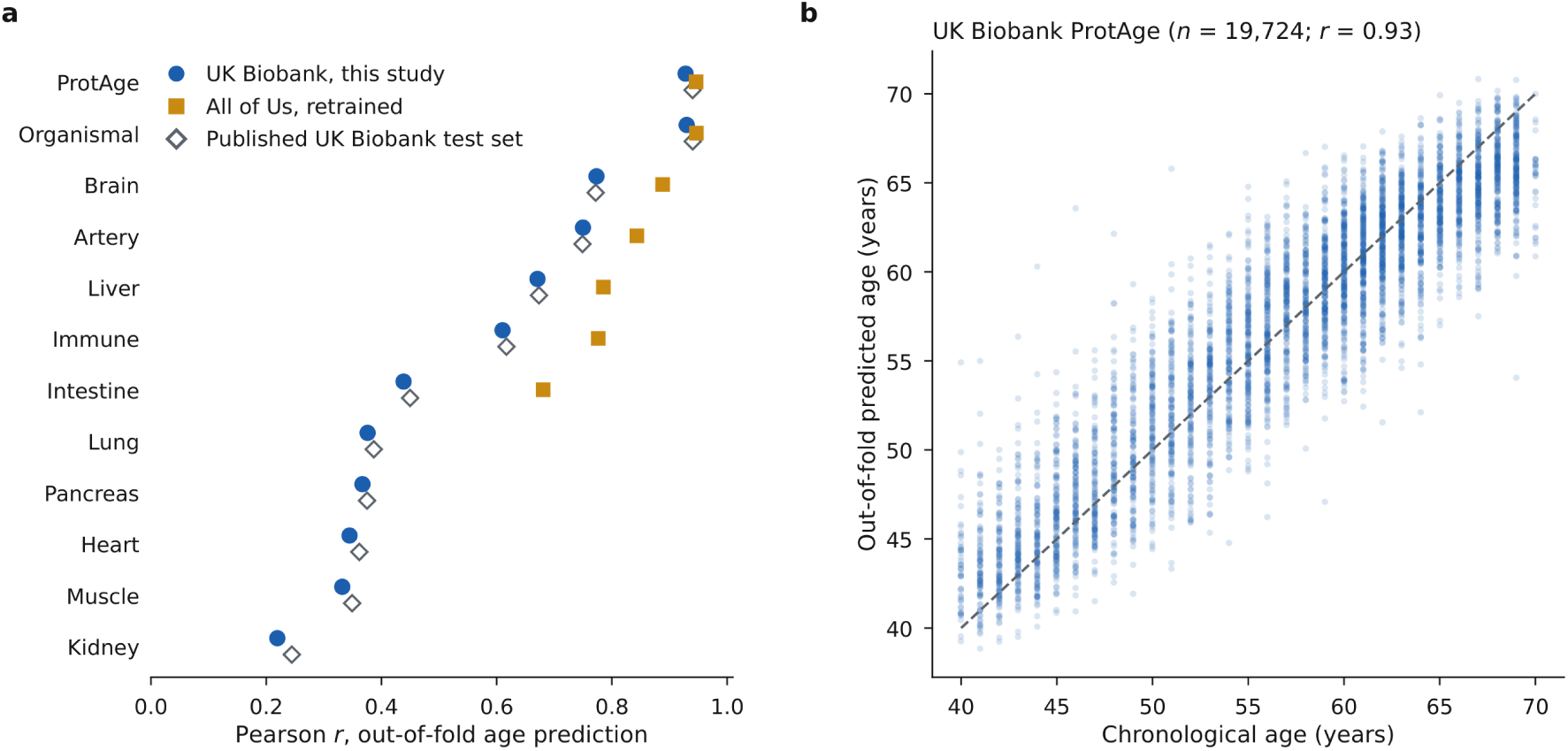
Chronological-age prediction for retrained proteomic clocks. **a**, Pearson *r* for chronological versus out-of-fold predicted age in UK Biobank and All of Us, alongside published UK Biobank held-out benchmarks^16,17^. **b**, UK Biobank ProtAge out-of-fold age fit (19,724 participants; *r* = 0.93, *R*^2^ = 0.86, MAE 2.4 years). Dashed line, identity.

## Supplementary Information

### Supplementary Note 1: EpiAge

In five-fold cross-validation with the panel fixed, EpiAge predicted chronological age with Pearson *r* = 0.68 (mean absolute error 4.73 years; *n* = 16,235; Supplementary Fig. S1a). Acceleration was associated with incident epilepsy at the primary comorbidity-adjusted model (M4 HR 2.13, 95% CI 1.74–2.59) and after terminal adjustment (M7 HR 2.09, 95% CI 1.71– 2.55; *n* = 16,233; 139 events; Fig. 6b). Applied out-of-sample to prevalent participants excluded from discovery, EpiAge was elevated versus never epilepsy (M4 *β* = 0.30 s.d., 95% CI 0.16– 0.44, shown in Supplementary Fig. S5a; M7 *β* = 0.24, 0.10–0.38; *n* = 16,291; 197 prevalent). Acceleration was also associated with all-cause mortality (M0 HR 1.30, 95% CI 1.24–1.36; M7 HR 1.30, 95% CI 1.24–1.37; *n* = 16,235; 2,079 deaths; Supplementary Fig. S1c–e).

Compared with published clocks evaluated in their own complete-case cohorts, EpiAge had the highest primary M4 epilepsy hazard, ahead of the brain organ clock (HR 1.47), intestine (HR 1.34), and ProtAge (HR 1.29; Supplementary Fig. S5b). On the age-correlation versus hazard tradeoff, EpiAge retained moderate age fit (*r* = 0.68; Supplementary Fig. S5b). Using acceleration from the fixed panel, the unadjusted hazard ratio was 2.10 and in EpiAge’s own complete-case cohort the apparent 15-year landmark AUC for age and acceleration was 0.732 (age alone, 0.611). Cumulative incidence rose across baseline brain-age quartiles (Figure 2b). A panel-reselection out-of-bag bootstrap using the fixed initial brain-protein ranking (200 resamples; *n* = 21,709, 196 events) gave an unadjusted hazard ratio of 1.88 (95% CI 1.58–2.23) and an apparent 15-year landmark AUC of 0.700 using mean out-of-bag acceleration scores (age and sex alone, 0.625). The out-of-bag analysis used the larger discovery overlap rather than the complete-case cohort, so the difference in estimates cannot be attributed to panel selection alone. Reselected panels averaged 15.8 analytes (range 13–16), but only the five-analyte core was reselected consistently (NEFL 99% of resamples, GFAP 88%, linoleic-acid percentage 80%, RBFOX3 77%, oxytocin 68%); each of the remaining 11 panel analytes was reselected in fewer than half of resamples, indicating a stable core with an interchangeable tail.

On matched participants (Supplementary Table S19), EpiAge M7 hazard ratios exceeded those of 12 of 14 published clocks after FDR correction (HR ratios 1.39–1.79). The intestine (ratio 1.34, 95% CI 1.01–1.77; *p*_FDR_ = 0.054) and brain organ clocks (ratio 1.13, 0.94–1.37; *p*_FDR_ = 0.24) did not differ significantly from EpiAge. In joint models containing both accelerations, EpiAge remained associated in every comparison (HR 1.68–2.11), whereas only the brain (HR 1.33, *p* = 0.018), intestine (1.26, *p* = 0.028), and MetaboAge (1.27, *p* = 0.006) accelerations retained independent associations; all other comparator associations were absorbed (HR 0.94–1.11).

### Supplementary Note 2: Established (prevalent) epilepsy

Full UK Biobank estimates for established epilepsy are reported in Supplementary Tables S3 and S5, with sequential multi-clock results in Extended Data Fig. 1. Cell-type associations varied in direction (Extended Data Fig. 5a,b), and medication sensitivity analyses are shown in Extended Data Fig. 4.

All of Us cross-sectional estimates are reported in Supplementary Table S18. Olink analyses included 146–159 established epilepsy cases per clock and had limited precision. Measurements and several covariates followed epilepsy onset, so the estimates may reflect chronic disease or treatment.

### Supplementary Note 3: Detailed clock estimates and sensitivity analyses

This note details sensitivity analyses and secondary findings. The primary All of Us analysis begins at panel completion; the laboratory-timing analyses use separate follow-up definitions.

Full UK Biobank incident Cox and established-epilepsy OLS estimates are in Supplementary Tables S2 and S5. See Supplementary Notes 1 and 2 for EpiAge and established epilepsy.

We tested the sensitivity of sequential linear PhenoAge acceleration contrasts by eventual epilepsy group to IPAQ handling and to exclusion of baseline structural CNS or cerebrovascular disease.

Omitting IPAQ from the lifestyle block and restricting to participants with observed IPAQ yielded qualitatively similar conclusions: incident-epilepsy associations remained positive at M7 (*p <* 0.001), whereas prevalent-epilepsy M7 estimates remained centred near the null and non-significant (Extended Data Fig. 2a,b). Excluding participants with structural CNS and vascular diseases at baseline (and omitting the CNS block from the nested sequence) yielded similar results: prevalent epilepsy versus controls without recorded epilepsy remained non-significant after terminal adjustment, while incident epilepsy versus controls without recorded epilepsy remained significant (Extended Data Fig. 2c).

Per-protein analysis of the brain organ ageing panel (Supplementary Methods; Extended Data Fig. 3a) showed that higher hazard clustered among axonal injury and glial markers, notably neurofilament light chain (NEFL), glial fibrillary acidic protein (GFAP), and RBFOX3 (NeuN), whereas synaptic-vesicle and contactin-adhesion proteins showed no clear group-level enrichment. Several extracellular-matrix proteins (BCAN, NCAN) and corticotropin-releasing hormone (CRH) showed inverse per-protein associations at M1 adjustment.

Per-protein analysis of the intestinal ageing panel (Supplementary Methods) showed that higher hazard clustered among barrier-integrity and chemokine markers (e.g., LGALS4, REG4, CCL11), whereas epithelial digestive-enzyme markers showed no clear association (Extended Data Fig. 3b). Cell-type clock associations with incident epilepsy are shown in Figure 3.

#### Neuronal and astrocytic cell-type clocks

Applying published cell-type proteomic ageing clocks^18^ across the Olink proteomics cohort extended the organ-level picture to cellular resolution (Figure 3). For incident epilepsy, cause-specific Cox models among participants without prevalent epilepsy at baseline (*n* = 49,361; 404 events) showed that most cell-type clocks associated positively at the primary comorbidity-adjusted model (M4), with the largest hazards in neural and glial clocks: NEFL–C1QL2 projection-neuron age acceleration (HR 1.44, 95% CI 1.34–1.54) and astrocyte age acceleration (HR 1.35, 95% CI 1.24–1.47), with additional strong immune (e.g. macrophage) and glandular/epithelial clocks (Figure 3a,b). Frozen-weight transfer of the same clocks in All of Us is in Extended Data Fig. 7.

#### External validation in All of Us

We repeated the primary analyses in the All of Us Research Program using source-coded ICD epilepsy and the same M0–M7 ladder (Methods); cohort construction is summarized in Supplementary Table S10. The primary prospective PhenoAge analysis began at completion of all nine laboratory measurements and included 1,869 incident events

#### PhenoAge reproduced prospectively

Each 1 s.d. higher PhenoAge acceleration was associated with incident epilepsy after panel completion (All of Us M4 HR 1.32, 95% CI 1.28–1.37; M7 HR 1.29, 95% CI 1.24–1.33; 1,869 events). The overall association pattern closely matched UK Biobank (M4 HR 1.20, 95% CI 1.17–1.24; M7 HR 1.16, 95% CI 1.13–1.20), although the PhenoAge effect was larger in All of Us (between-cohort heterogeneity M4 *p* = 6.4 *×* 10*^−^*^5^; M7 *p* = 4.3 *×* 10*^−^*^5^; Figure 5a). Both cohorts showed attenuation across the adjustment ladder (Figure 5b). With follow-up starting at the first contributing laboratory measurement and OMOP censoring, sensitivity estimates were M4 HR 1.28 (95% CI 1.25– 1.31) and M7 HR 1.24 (95% CI 1.21–1.27). A separate narrow-window sensitivity requiring all nine analytes within *±*7 days of a laboratory anchor date also remained positive (M4 HR 1.35, 95% CI 1.28–1.42; M7 HR 1.32, 95% CI 1.25–1.39; 1,127 events); this sensitivity used administrative-horizon rather than OMOP observation-period censoring (Extended Data Fig. 6).

#### Established epilepsy in All of Us

A cross-sectional comparison of source-G40 prevalent versus never epilepsy, using corrected race/ethnicity and a fixed M0–M7 sample, was null for PhenoAge after terminal adjustment (*β* = *−*0.67 years, 95% CI *−*1.64 to 0.30; *p* = 0.176; *β* = *−*0.05 s.d.), as in UK Biobank (*β* = 0.01 s.d., *p* = 0.53; Supplementary Table S3). Among six Wang clocks, brain organ acceleration remained higher (M7 *β* = 0.25 s.d., 95% CI 0.08– 0.41; BH *q* = 0.023); of 74 frozen Ding clocks, astrocyte acceleration was the only association surviving family-wide false-discovery control (M7 *β* = 0.28 s.d., 95% CI 0.13–0.44; *q* = 0.029). ProtAge and the remaining organ clocks were positive but imprecise. These findings selectively support brain and astrocytic differences in established epilepsy; they do not reproduce the full UK Biobank prevalent-clock pattern. The *±*7-day laboratory-timing sensitivity of the earlier PhenoAge specification remained positive (*β* = +1.13 years, 95% CI 0.47–1.79; 1,731 prevalent cases). The prospective signal therefore replicated robustly, whereas the cross-sectional PhenoAge contrast in established epilepsy was null after full adjustment.

#### Proteomic clock families replicated despite sparse events

Among clock families retrained within All of Us, ProtAge (M4 HR 1.34, 95% CI 1.10–1.64; M7 HR 1.33, 95% CI 1.08–1.62), organismal (M4 HR 1.33, 95% CI 1.08–1.63; M7 HR 1.31, 95% CI 1.07–1.61), and brain organ proteomic age (M4 HR 1.37, 95% CI 1.08–1.75; M7 HR 1.39, 95% CI 1.09–1.77) were positively associated with incident epilepsy, reproducing the corresponding UK Biobank pattern (Figure 5a). Intestine (M4 HR 1.25), immune (HR 1.23), liver (HR 1.08), and artery (HR 1.08) were directionally concordant but not significant. All seven retrained clock families pointed in the same direction in both cohorts. Together with PhenoAge these are the eight exposures in the concordance analysis below. The Olink cohort contributed only 66 events in total, limiting precision; per-clock counts were withheld, and absent nominal significance should not be read as evidence of no association.

#### Replication of cell-type clocks

The published Ding clock weights were applied without refitting, and 69 clocks were matched across cohorts at M4. Sixty of 69 agreed in direction, and seven passed Benjamini–Hochberg control in both cohorts: brain glia, exocrine glandular cells, immune cells, lymphatic endothelial cells, lymphoid lineage, nervous system, and proximal enterocytes (Extended Data Fig. 7). The astrocyte association was directionally consistent and nominally significant in All of Us (M4 HR 1.32, 95% CI 1.06–1.64; *p* = 0.014; *q* = 0.053 across 74 clocks). NEFL–C1QL2 projection-neuron acceleration was directionally concordant but not significant (All of Us M4 HR 1.23, 95% CI 0.98–1.54; *p* = 0.072).

#### Overall concordance

Cross-cohort correlation was calculated on PhenoAge, ProtAge, and the six organ clocks, excluding cell-type clocks. All eight paired M4 estimates agreed in direction (two-sided sign test *p* = 0.0078; log-HR Pearson *r* = 0.63; Spearman *ρ* = 0.71; Figure 5c). The sign test is descriptive because clocks are correlated. PhenoAge showed significant between-cohort heterogeneity, whereas none of the seven proteomic clock-family comparisons did (Supplementary Table S13). Cell-type clock associations are reported separately (Extended Data Fig. 7). Retrained ProtAge and organismal clocks predicted chronological age out-of-fold with Pearson *r* = 0.95 (prediction *R*^2^ = 0.90; MAE *≈*4.0 years); other Wang clocks ranged from *r* = 0.68 to 0.89 (Supplementary Table S16). In the secondary analysis starting at the first contributing laboratory measurement, the PhenoAge association was positive in all five race/ethnicity strata after terminal adjustment, with a significant global interaction (*p* = 1.2 *×* 10*^−^*^4^; Supplementary Table S17); the Asian estimate was imprecise (23 events). In the Olink subset, NEFL was nominally associated with incident epilepsy (M7 HR 1.31, 95% CI 1.00–1.72; *p* = 0.049) and GFAP was not (HR 1.25, 0.94–1.67; *p* = 0.12); NEFL did not survive correction across the two protein tests.

#### Excitatory and inhibitory neuron clocks

The existing matched M4 results distinguish the NEFL–C1QL2 projection-neuron clock from the broader excitatory- and inhibitory-neuron clocks. In UK Biobank, HRs were 1.0329 (95% CI 0.94–1.14; *p* = 0.513) and 1.0649 (0.97–1.17; *p* = 0.208), respectively. Corresponding All of Us estimates were 1.38 (1.09–1.75) and 1.35 (1.04–1.76). These are separate clock constructions; the UK Biobank results do not identify one excitatory or inhibitory subtype as the source of the projection-neuron association.

### Epilepsy Definition

Epilepsy was defined by ICD-10 G40 in linked UK Biobank diagnosis records. Participants with at least one G40 diagnosis type were classified as epilepsy cases; the timing of the earliest G40 record relative to baseline determined prevalent (on or before baseline) versus incident (after baseline) status. All other participants were classified as having no recorded epilepsy. This yielded 9,014 epilepsy cases (5,445 prevalent and 3,569 incident) and 492,940 never-epilepsy participants. Analytic cohorts for each clock were then formed by applying that clock’s input and complete-case rules to this classification (Methods).

### PhenoAge Data Cleaning and Exclusion Counts

Participants missing one or more of the nine required biomarkers or chronological age at baseline were excluded before PhenoAge calculation. We then excluded non-finite PhenoAge values and mortality scores outside the prespecified transformation range. Resulting analysis counts are reported in the Results and the descriptive table.

### PhenoAge and PhenoAgeAccel Calculation

PhenoAge calculation proceeded through four sequential steps.

First, we computed a linear predictor (*xb*) from the nine biomarkers and chronological age:

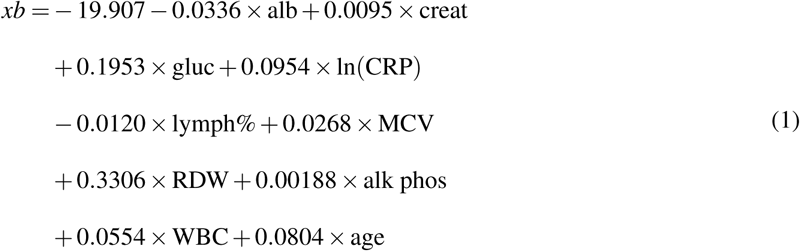

where alb = albumin, creat = creatinine, gluc = glucose, lymph% = lymphocyte percentage, alk phos = alkaline phosphatase, WBC = white blood cell count.

Second, the linear predictor was transformed into a mortality score (*M*) using:

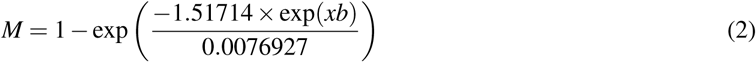

Third, PhenoAge was calculated from the mortality score as:

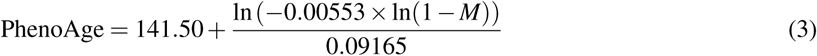

PhenoAge values were set to missing if the mortality score *M* was *≤* 0 or *≥* 1, or if the inner logarithm term *−*0.00553 *×* ln(1 *−M*) was *≤* 0, as these conditions indicate values outside the valid range of the transformation.

Fourth, PhenoAgeAccel was calculated as the difference between PhenoAge and chronological age:

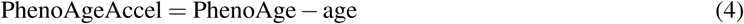

PhenoAgeAccel represents the extent to which biological age exceeds chronological age, with positive values indicating accelerated ageing and negative values indicating decelerated ageing relative to chronological age.

### Baseline Definition

For the distinction between prevalent and incident epilepsy, the baseline date was defined as the date of the participant’s first visit to a UK Biobank assessment centre (Instance 0 of the assessment date field), which occurred between 2006 and 2010.

### Epilepsy Date Adjudication

A small number of G40 records had incomplete or implausible electronic dates (for example a recorded date of birth). These participants remained epilepsy cases if a G40 diagnosis type was present. When the diagnosis date was unusable, timing relative to baseline used the earliest valid G40 date, or the baseline assessment date if no usable date remained, so that prevalent versus incident status could still be assigned.

### Covariate Extraction Details

#### Core Covariates

Core covariates were extracted from baseline (instance 0) assessments using the following UK Biobank fields:

#### Demographics

Age at baseline: Field ID 21003, “Age when attended assessment centre | Instance 0” (continuous variable in years); Baseline assessment date: Field ID 53, “Date of attending assessment centre | Instance 0” (calendar date used as reference point for temporal classification); Sex: Field ID 31, “Sex” (categorical: Male, Female); Ethnicity: Field ID 21000, “Ethnic background | Instance 0” (categorical with human-readable categories).

#### Anthropometric measures

BMI: Field ID 21001, “Body mass index (BMI) | Instance 0” (continuous variable in kg/m²).

#### Socioeconomic factors

Education: Field ID 6138, “Qualifications | Instance 0” (categorical representing highest educational qualification); Townsend deprivation index: Field ID 22189, “Townsend deprivation index at recruitment” (continuous variable, higher values indicate greater deprivation).

#### Lifestyle factors

Smoking status: Field ID 20116, “Smoking status | Instance 0” (categorical: Never, Previous, Current); Alcohol intake frequency: Field ID 1558, “Alcohol intake frequency. | Instance 0” (categorical representing frequency of alcohol consumption); Physical activity: Field ID 22032, “IPAQ activity group | Instance 0” (categorical: Low, Moderate, or High activity based on International Physical Activity Questionnaire classification).

All core covariates were extracted at baseline (instance 0) to ensure temporal alignment. Continuous variables (age, BMI, Townsend deprivation index) were retained as numeric values. Categorical variables (sex, education, smoking status, alcohol frequency, ethnicity, physical activity) were retained as human-readable text labels as provided by UK Biobank and then one-hot encoded for regression models. For PhenoAge analyses, no numeric covariates were imputed; participants with missing numeric covariates were excluded. For MetaboAge, ProtAge, and organ clocks, BMI and Townsend deprivation were median-imputed as described in Methods. For IPAQ physical activity, non-response was recoded to an explicit “Missing” label before dummy encoding so that participants with missing IPAQ remained in regression models; other categorical variables with missing values were likewise retained where encoded. The proportion of missing data varied by covariate: education (0.9% missing), Townsend deprivation index (0.1% missing), with other baseline demographic and anthropometric measures having *<*0.1% missing data. Physical activity (IPAQ group) showed the highest missingness rate among core covariates (Supplementary Table S6). Detailed missing data percentages by epilepsy group are provided in Supplementary Table S6.

#### Extended Comorbidity Covariates

Extended comorbidity covariates were defined using ICD-10 diagnostic codes and extracted from UK Biobank fields as specified below. For most comorbidities, specific date fields exist in the format “Date [ICD-10 code] first reported”. For comorbidities without specific date fields (traumatic brain injury, brain tumour), codes were extracted from general diagnosis fields and matched to corresponding date arrays. Comorbidities were identified from multiple data sources within UK Biobank, including primary care records, hospital episode statistics (HES), and self-reported medical conditions.

#### Cardiometabolic comorbidities

##### Diabetes mellitus

ICD-10 codes E10–E14, encompassing insulin-dependent diabetes mellitus (E10), non-insulin-dependent diabetes mellitus (E11), malnutrition-related diabetes mellitus (E12), other specified diabetes mellitus (E13), and unspecified diabetes mellitus (E14). Extracted from UK Biobank fields: “Date E10 first reported (insulin-dependent diabetes mellitus)”, “Date E11 first reported (non-insulin-dependent diabetes mellitus)”, “Date E12 first reported (malnutrition-related diabetes mellitus)”, “Date E13 first reported (other specified diabetes mellitus)”, “Date E14 first reported (unspecified diabetes mellitus)”.

##### Hypertension

ICD-10 code I10 (essential primary hypertension). Extracted from UK Biobank field: “Date I10 first reported (essential (primary) hypertension)”.

##### Hypercholesterolaemia

ICD-10 code E78 (disorders of lipoprotein metabolism and other lipidaemias). Extracted from UK Biobank field: “Date E78 first reported (disorders of lipoprotein metabolism and other lipidaemias)”.

##### Cardiovascular disease

ICD-10 codes I20–I25 (ischaemic heart diseases) and I50 (heart failure). Specifically includes: I20 (angina pectoris), I21 (acute myocardial infarction), I22 (subsequent myocardial infarction), I23 (certain current complications following acute myocardial infarction), I24 (other acute ischaemic heart diseases), I25 (chronic ischaemic heart disease), and I50 (heart failure). Note: This definition excludes stroke and cerebrovascular diseases (I63–I67), which are included in the CNS Structural/Vascular group. Extracted from UK Biobank fields: “Date I20 first reported (angina pectoris)”, “Date I21 first reported (acute myocardial infarction)”, “Date I22 first reported (subsequent myocardial infarction)”, “Date I23 first reported (certain current complications following acute myocardial infarction)”, “Date I24 first reported (other acute ischaemic heart diseases)”, “Date I25 first reported (chronic ischaemic heart disease)”, “Date I50 first reported (heart failure)”.

#### Psychiatric comorbidities

##### Depression

ICD-10 codes F32 (depressive episode) and F33 (recurrent depressive disorder). Extracted from UK Biobank fields: “Date F32 first reported (depressive episode)”, “Date F33 first reported (recurrent depressive disorder)”.

##### Bipolar disorder

ICD-10 code F31 (bipolar affective disorder). Extracted from UK Biobank field: “Date F31 first reported (bipolar affective disorder)”.

##### Anxiety disorders

ICD-10 codes F40 (phobic anxiety disorders) and F41 (other anxiety disorders). Extracted from UK Biobank fields: “Date F40 first reported (phobic anxiety disorders)”, “Date F41 first reported (other anxiety disorders)”.

#### CNS Structural/Vascular aetiology

##### Stroke and TIA

ICD-10 codes I60 (subarachnoid haemorrhage), I61 (intracerebral haemorrhage), I62 (other nontraumatic intracranial haemorrhage), I63 (cerebral infarction), I64 (stroke, not specified as haemorrhage or infarction), and G45 (transient cerebral ischaemic attacks and related syndromes). Extracted from UK Biobank fields: “Date I60 first reported (subarachnoid haemorrhage)”, “Date I61 first reported (intracerebral haemorrhage)”, “Date I62 first reported (other nontraumatic intracranial haemorrhage)”, “Date I63 first reported (cerebral infarction)”, “Date I64 first reported (stroke, not specified as haemorrhage or infarction)”, “Date G45 first reported (transient cerebral ischaemic attacks and related syndromes)”.

##### Intracerebral haemorrhage

ICD-10 code I61 (subset of stroke/TIA). Extracted from UK Biobank field: “Date I61 first reported (intracerebral haemorrhage)”.

##### TBI

ICD-10 codes S06 (intracranial injury). Dating was derived from HESIN: S06 diagnoses were linked to hospital episode start/admission dates to assign the earliest valid TBI event.

##### Brain tumour

ICD-10 codes C70 (malignant neoplasm of meninges), C71 (malignant neoplasm of brain), D33 (benign neoplasm of brain and central nervous system), and D43 (neoplasm of uncertain or unknown behaviour of brain and central nervous system). Extracted from UK Biobank fields “Diagnoses - main ICD10”, “Diagnoses - secondary ICD10”, and “Type of cancer: ICD10” with corresponding date arrays (“Date of first in-patient diagnosis - main ICD10 | Array X”, “Date of first in-patient diagnosis - ICD10 | Array X”, and “Date of cancer diagnosis | Instance X”), as no specific date fields exist for these codes.

##### Dementia

ICD-10 codes F00 (dementia in Alzheimer’s disease), F01 (vascular dementia), F02 (dementia in other diseases classified elsewhere), and F03 (unspecified dementia). Extracted from UK Biobank fields: “Date F00 first reported (dementia in alzheimer’s disease)”, “Date F01 first reported (vascular dementia)”, “Date F02 first reported (dementia in other diseases classified elsewhere)”, “Date F03 first reported (unspecified dementia)”.

#### Chronic inflammatory and autoimmune diseases

##### Rheumatoid arthritis

ICD-10 codes M05 (seropositive rheumatoid arthritis) and M06 (other rheumatoid arthritis). Extracted from UK Biobank fields: “Date M05 first reported (seropositive rheumatoid arthritis)”, “Date M06 first reported (other rheumatoid arthritis)”.

##### SLE

ICD-10 code M32. Extracted from UK Biobank field: “Date M32 first reported (systemic lupus erythematosus)”.

##### IBD

ICD-10 codes K50 (Crohn’s disease) and K51 (ulcerative colitis). Extracted from UK Biobank fields: “Date K50 first reported (crohn’s disease [regional enteritis])”, “Date K51 first reported (ulcerative colitis)”.

##### Psoriasis

ICD-10 code L40. Extracted from UK Biobank field: “Date L40 first reported (psoriasis)”.

#### Chronic organ dysfunction

##### CKD

ICD-10 codes N18 (chronic renal failure) and N19 (unspecified renal failure). Extracted from UK Biobank fields: “Date N18 first reported (chronic renal failure)”, “Date N19 first reported (unspecified renal failure)”.

##### Chronic liver disease and cirrhosis

ICD-10 codes K70–K77, encompassing alcoholic liver disease (K70), toxic liver disease (K71), hepatic failure not elsewhere classified (K72), chronic hepatitis not elsewhere classified (K73), fibrosis and cirrhosis of liver (K74), other inflammatory liver diseases (K75), other diseases of liver (K76), and liver disorders in diseases classified elsewhere (K77). Extracted from UK Biobank fields: “Date K70 first reported (alcoholic liver disease)”, “Date K71 first reported (toxic liver disease)”, “Date K72 first reported (hepatic failure, not elsewhere classified)”, “Date K73 first reported (chronic hepatitis, not elsewhere classified)”, “Date K74 first reported (fibrosis and cirrhosis of liver)”, “Date K75 first reported (other inflammatory liver diseases)”, “Date K76 first reported (other diseases of liver)”, “Date K77 first reported (liver disorders in diseases classified elsewhere)”.

##### COPD and severe chronic lung disease

ICD-10 codes J40–J44, encompassing bronchitis not specified as acute or chronic (J40), simple and mucopurulent chronic bronchitis (J41), unspecified chronic bronchitis (J42), emphysema (J43), and other chronic obstructive pulmonary disease (J44). Extracted from UK Biobank fields: “Date J40 first reported (bronchitis, not specified as acute or chronic)”, “Date J41 first reported (simple and mucopurulent chronic bronchitis)”, “Date J42 first reported (unspecified chronic bronchitis)”, “Date J43 first reported (emphysema)”, “Date J44 first reported (other chronic obstructive pulmonary disease)”.

#### Data Processing for Extended Comorbidity Covariates

For each comorbidity, participants were classified as having the condition prevalent at baseline if: (1) a specific ICD-10 date field existed and contained a valid date, and (2) the diagnosis date was on or before the baseline assessment date. Participants were classified as having the condition incident if the diagnosis date was after the baseline assessment date.

For comorbidities without specific date fields (TBI, brain tumour), codes were extracted from general diagnosis fields (“Diagnoses - main ICD10”, “Diagnoses - secondary ICD10”, “Type of cancer: ICD10”) and matched to corresponding date arrays. The earliest valid diagnosis date was used for classification.

Binary flags (1 = present, 0 = absent) were created for each individual comorbidity, separately for prevalent and incident cases. Additionally, broader comorbidity groups used in sequential models M2–M5 were defined from prevalent-on-baseline flags only: **Cardiometabolic:** any of diabetes, hypertension, hypercholesterolaemia, or cardiovascular disease on or before baseline; **Psychiatric:** any of depression, bipolar disorder, or anxiety on or before baseline; **CNS Structural/Vascular:** any of stroke/TIA, intracerebral haemorrhage, TBI, brain tumour, or dementia on or before baseline; **Chronic inflammatory/autoimmune:** any of rheumatoid arthritis, SLE, IBD, or psoriasis on or before baseline; **Chronic organ dysfunction:** any of CKD, chronic liver disease, or COPD on or before baseline.

### Sequential regression models (M0–M7)

We employed nested linear regression and Cox models (M0–M7) fitted on the complete-case set implied by the M7 covariate set, progressively adjusting for potential confounders: M0 (unadjusted); M1 (demographics: age, sex, ethnicity); M2 (M1 + prevalent structural CNS or cerebrovascular morbidity); M3 (M2 + prevalent cardiometabolic morbidity); M4 (M3 + systemic morbidity: prevalent chronic inflammatory or autoimmune disease and prevalent chronic organ dysfunction as two binary domain indicators; primary model); M5 (M4 + prevalent psychiatric morbidity); M6 (M5 + lifestyle: BMI, smoking status, alcohol intake frequency, IPAQ physical activity level, with participants missing IPAQ retained as an explicit “Missing” category); M7 (M6 + socioeconomic status: highest educational attainment and Townsend deprivation index). M4 is primary; M5–M7 may over-adjust. Domain definitions follow Covariate Selection above; full constituent diagnoses and ICD-10 codes are listed in this Supplementary Material. UK Biobank field IDs for covariates used across M0–M7 are provided under Covariate Extraction Details.

Landmark receiver-operating-characteristic analyses used scikit-learn logistic regression with class-balanced L2 penalisation.

### Landmark ROC

Primary cause-specific Cox analyses for ProtAge and organ proteomic clocks used listwise complete-case retraining per panel (Methods). Landmark receiver-operating-characteristic analyses (Supplementary Fig. S2) evaluated discrimination at 5-, 10-, and 15-year horizons on the G40 complete-case multi-omics intersection with non-missing z-scored accelerations for PhenoAge residual, MetaboAge, ProtAge, and brain organ age. Landmark-eligible *n* declines with longer horizons (5 years *n* = 7,435, 20 events; 10 years *n* = 7,144, 47 events; 15 years *n* = 1,407, 71 events). Primary Cox models likewise used listwise complete-case proteomic panels.

#### Clock validation

PhenoAge acceleration was associated with all-cause mortality across the nested adjustment models (Supplementary Fig. S3). ProtAge and organ proteomic clocks were validated on each modality’s full analytic cohort (Methods) using five-fold out-of-fold Pearson *r*, *R*^2^, and mean absolute error versus chronological age. Summary metrics are in Extended Data Fig. 8.

#### Cross-sectional multi-clock OLS (Figure 4a)

To place prevalent and incident baseline contrasts on a common scale across biological-age layers, we fitted nested ordinary least squares models (M0–M7) with z-scored clock acceleration as the outcome and epilepsy-group indicator as the exposure (prevalent or incident versus never epilepsy). Models used the same covariate blocks as incident Cox analyses. For MetaboAge, ProtAge, and organ proteomic clocks, BMI and the Townsend deprivation index were median-imputed and missing IPAQ was coded as an explicit category before dummy encoding, matching omics Cox cohort handling. Analytic sample size varied by clock according to modality availability and listwise complete-case proteomic panels. Figure 4a reports z-scored M4 PhenoAge for comparability with other clocks; sequential M0–M7 OLS is shown in Extended Data Fig. 1. The incident OLS contrasts are cross-sectional at baseline (Extended Data Fig. 1b); prospective incident-epilepsy inference rests on cause-specific Cox models in Figure 2a. The full incident Cox ladder is listed in Supplementary Table S2; terminal M7 Cox and OLS estimates are listed in Supplementary Table S5.

#### Per-protein analysis of the brain organ ageing panel

Each brain age-related protein in the Wang ST4 panel available in UK Biobank Olink data (70 of 70 panel members) was modelled in cause-specific Cox regression with hazard ratios per 1 s.d. higher z-scored plasma protein among participants without prevalent epilepsy in a listwise complete-case analysis restricted to participants with non-missing published brain organ-clock acceleration (*n* = 27,576; 236 incident events). Primary adjustment was M1 (age, sex, ethnicity), matching the intestinal dissection, because fuller lifestyle and comorbidity blocks may attenuate individual protein signals on pathways overlapping vascular and systemic risk. Proteins were assigned post hoc to functional classes for visualisation: axonal/neurodegeneration (e.g. NEFL, RBFOX3, MAPT), glial/myelin and extracellular matrix (e.g. GFAP, MOG, BCAN, NCAN), synaptic/vesicle, contactin/adhesion, neuropeptide signalling, metabolic/transport, and carbonic/other enzyme; unassigned panel members are shown in grey. Benjamini–Hochberg false-discovery-rate adjustment was applied across the 70 brain panel proteins only. Twenty-two Olink proteins not in the brain panel were matched on measurement availability and prevalence to define a negative-control reference band (5th–95th percentile of their hazard ratios; Extended Data Fig. 3a).

#### Per-protein analysis of the intestinal ageing panel

Each intestinal age-related protein available in UK Biobank Olink data (21 of 22 panel members; OLFM4 absent) was modelled in cause-specific Cox regression, with hazard ratios per 1 s.d., among participants without prevalent epilepsy in a complete-case analysis (*n* = 31,679; 259 incident events). Primary adjustment was M1 (age, sex, ethnicity) because fuller lifestyle and comorbidity blocks may lie on gut–brain pathways and attenuate intestinal protein signals. Proteins were assigned post hoc to functional classes for visualisation: barrier integrity (e.g. LGALS4, REG4, SPINK4, MUC2), chemokine signalling (CCL11, CCL25), enteroendocrine hormones (PYY, GUCA2A), and epithelial digestive enzymes (ALPI, MEP1A, MEP1B); unassigned panel members are shown in grey. Twenty-two Olink proteins not in the intestinal panel were matched on measurement availability and prevalence to define a negative-control reference band (5th–95th percentile of their hazard ratios; Extended Data Fig. 3b).

#### Per-metabolite analysis of the MetaboAge score panel

Each of the 54 Nightingale NMR biomarkers in the Zhang MetaboAge panel^15^ was modelled in cause-specific Cox regression among participants without prevalent epilepsy after the transformations and within-cohort z-scoring described above, restricted to listwise complete cases on all 54 score biomarkers (*n* = 239,031; 1,772 incident events). Primary adjustment was M1 (age, sex, ethnicity), matching the protein dissections. Biomarkers were coloured by Zhang metabolite class (inflammation, glycolysis-related, amino acids, ketones, fatty acids, fluid balance, lipoprotein subclasses/sizes, and relative lipid ratios). Benjamini–Hochberg false-discovery-rate adjustment was applied across the 54 biomarkers (Supplementary Fig. S4).

#### ASM and enzyme-inducer adjustment for inverse MetaboAge and liver clocks

To test whether inverse MetaboAge and liver organ-clock associations in prevalent epilepsy reflected antiseizure medication (ASM) exposure, we re-fitted nested OLS models (M0–M7) among participants with non-missing clock acceleration, comparing prevalent versus never epilepsy. Baseline self-reported medications were mapped to ASM compounds by token-matching UK Biobank free-text medication fields against a curated ASM compound list. The study flag included strong inducers (carbamazepine, phenytoin, phenobarbital, primidone) and drugs with more limited or dose-dependent induction (oxcarbazepine, eslicarbazepine, felbamate, rufinamide, topiramate)^38–40^. The flag also included perampanel: at 6 mg/day it reduced exposure to the CYP3A substrate midazolam by 13%^41^. UK Biobank self-report lacked dose, so any reported use counted; the flag did not establish induction in individual participants. Contrasts comprised: (i) prevalent versus never without ASM covariates; (ii) the same contrast with any ASM or enzyme-inducing ASM as an additional covariate; and (iii) stratified prevalent ASM+ versus never and prevalent ASM*−* versus never. Results are shown in Extended Data Fig. 4.

#### Cell-type proteomic ageing clocks

Published Olink Explore 3072 cell-type and lineage ageing-clock coefficients from Ding et al.^18^ were applied without retraining to UK Biobank instance 0 proteomics. Assay names were mapped to gene-symbol Olink columns; NPX values were z-scored within the scored cohort and participant-level missing NPX values after z-scoring were set to zero (cohort mean; published external-apply recipe). Proteins absent from the UK Biobank Olink matrix were omitted from that clock’s linear predictor; all published proteins for the applied clocks were available in this cohort. Predicted age used the published intercept, sex coefficient (female= 1, male= 0), and protein coefficients. Age gaps were LOWESS residuals of predicted versus chronological age fit on never-epilepsy participants and then z-scored. Primary comorbidity-adjusted (M4) cause-specific Cox models for incident epilepsy among participants without prevalent epilepsy are summarized in Figure 3 (*n* = 49,361; 404 events). The same scored accelerations were tested in M4 ordinary least squares for prevalent versus never epilepsy (*n* = 49,585; Extended Data Fig. 5a,b). Clocks failing Ding external-apply quality control (chronological-age Pearson *r <* 0.15 or fewer than four panel proteins) were excluded from overview figures.

## Supplementary Figures

**Supplementary Fig. S1:**
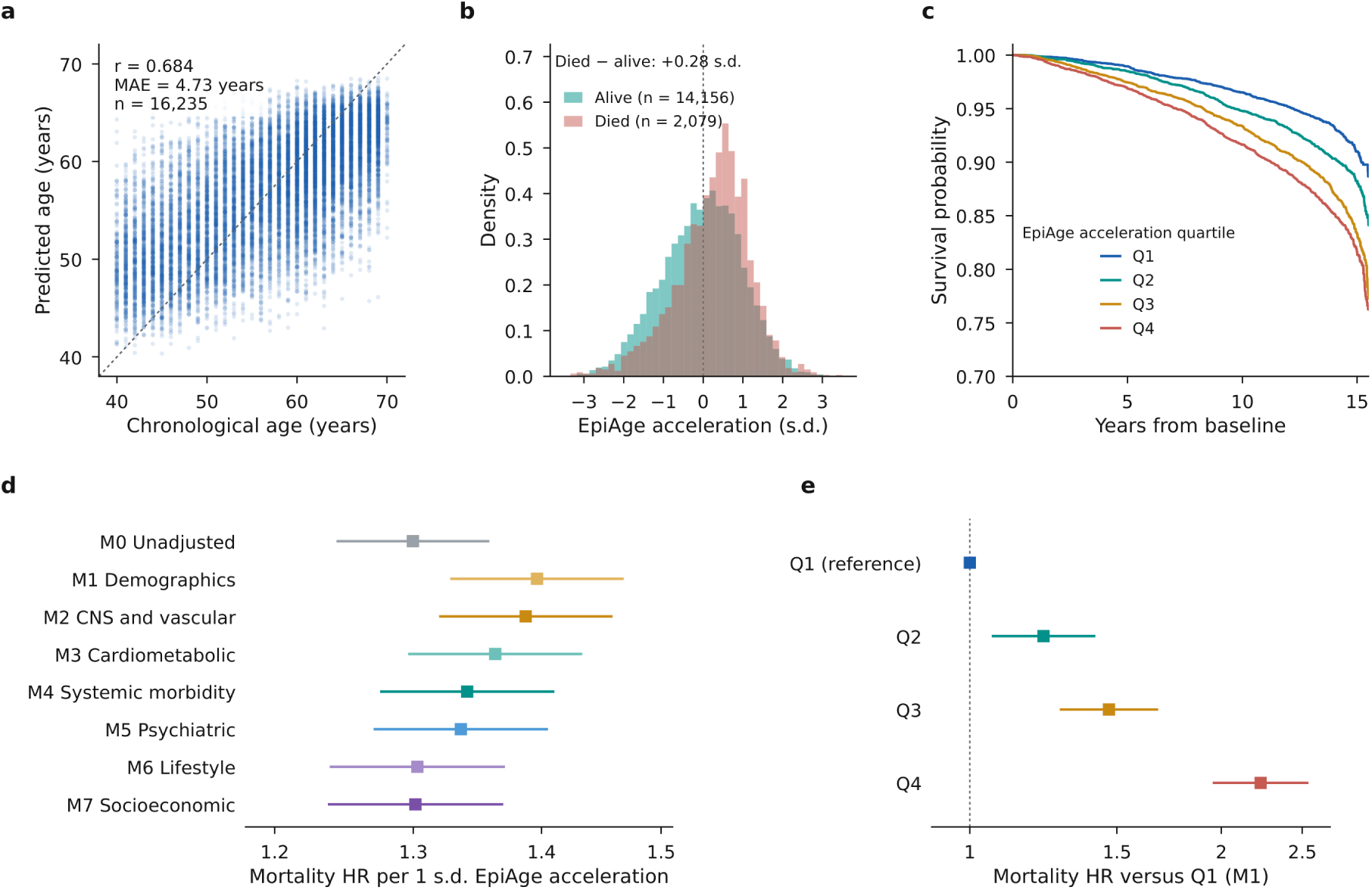
EpiAge age fit and mortality. **a**, Out-of-fold predicted versus chronological age. **b**, EpiAge acceleration by vital status. **c**, Survival by quartile of baseline acceleration, shown through 15.5 years. **d**, All-cause mortality HRs per 1 s.d. higher acceleration across M0–M7. **e**, Mortality HRs by quartile relative to the lowest quartile. The 16-analyte age-fit sample comprises 16,235 participants (2,079 deaths); bars, 95% confidence intervals.

**Supplementary Fig. S2:**
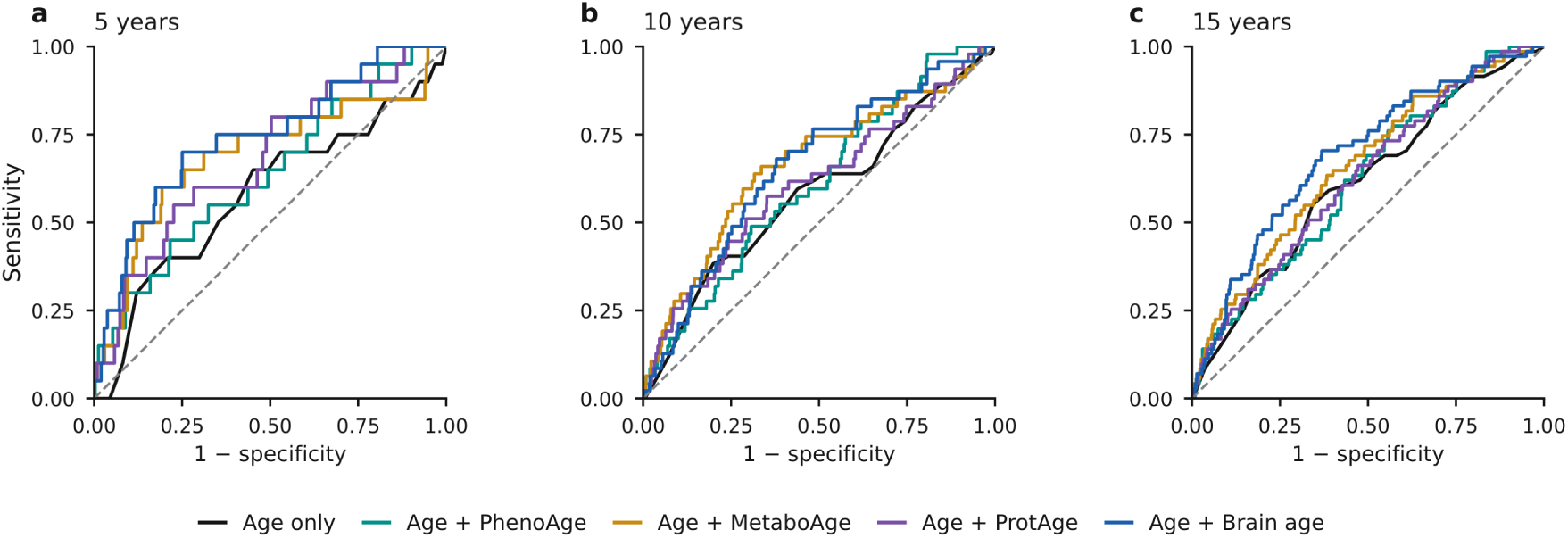
Secondary landmark discrimination for incident epilepsy. Receiver-operating-characteristic curves on the multi-omics intersection at the **a**, 5-year, **b**, 10-year, and **c**, 15-year horizons. Curves: black, age only; green, age plus PhenoAge; orange, age plus MetaboAge; purple, age plus ProtAge; blue, age plus brain organ age.

**Supplementary Fig. S3:**
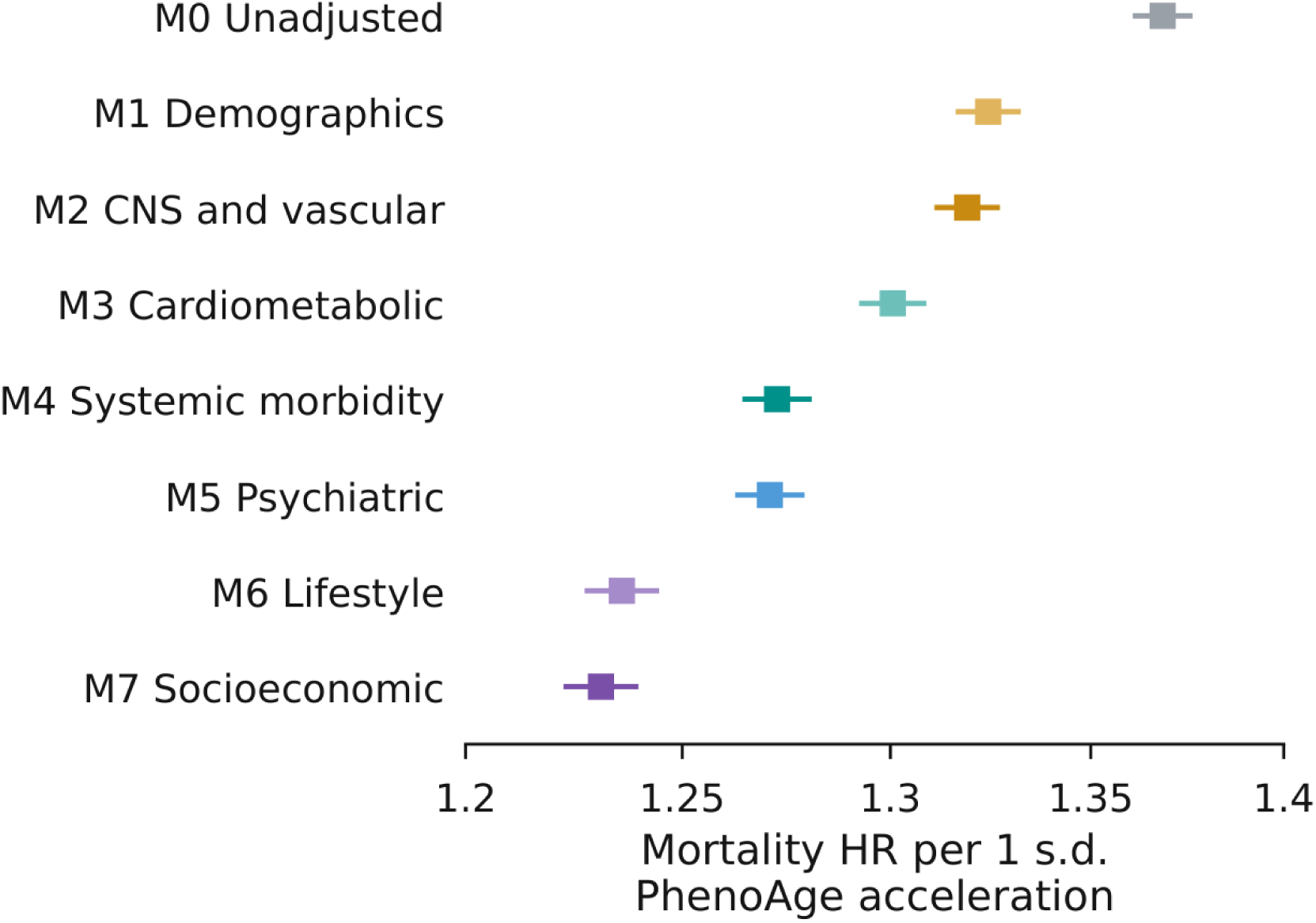
All-cause mortality association of z-scored PhenoAgeAccel among participants with valid PhenoAge (*n* = 415,915; 43,143 deaths) across nested models M0–M7. Hazard ratios are per 1 s.d. higher acceleration. Terminal M7 HR 1.23 (95% CI 1.22–1.24).

**Supplementary Fig. S4:**
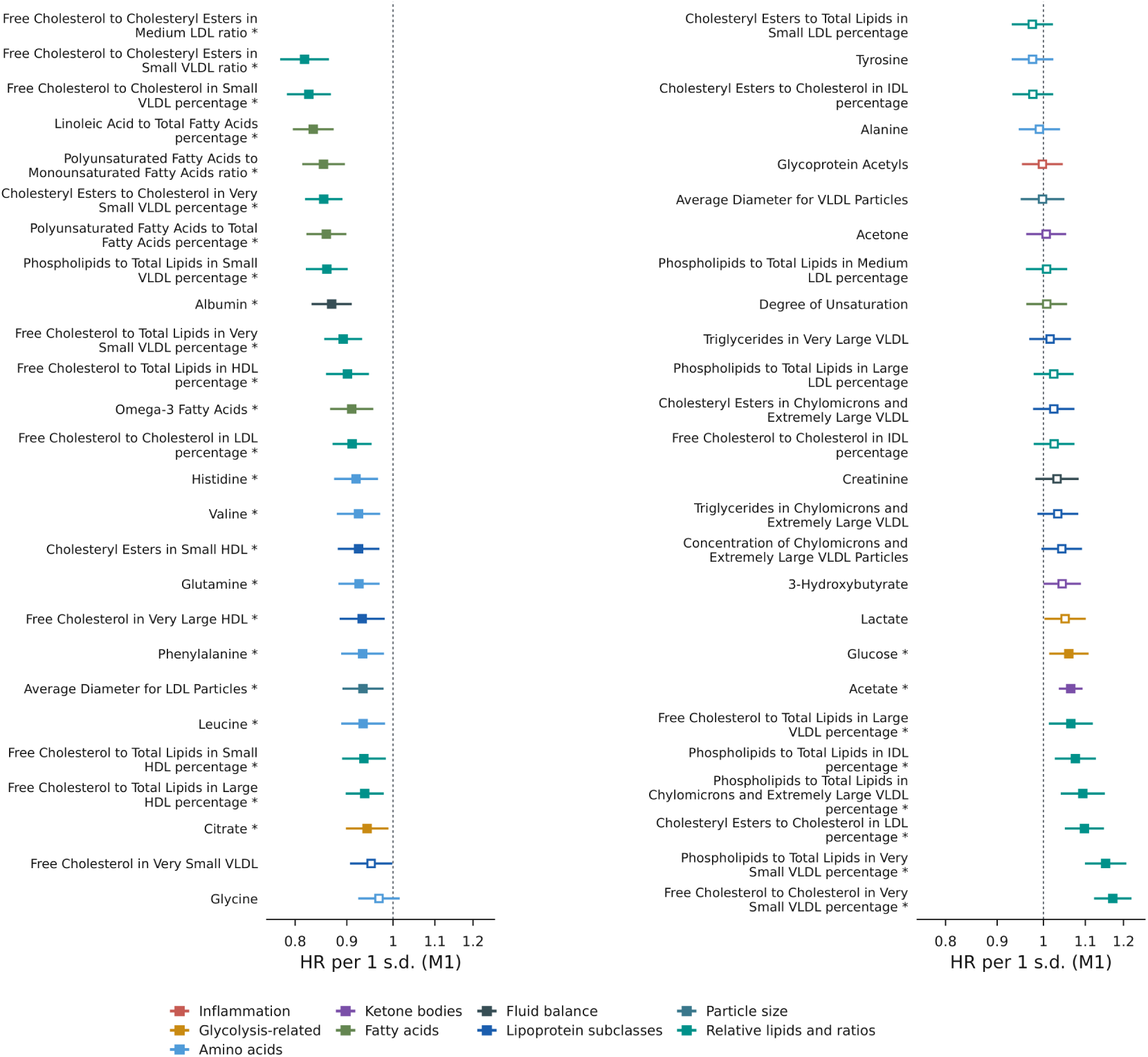
Per-metabolite associations with incident epilepsy. M1 cause-specific Cox HRs per 1 s.d. higher baseline metabolite level, with 95% confidence intervals (239,031 participants; 1,772 events). Points are grouped by biochemical class; filled markers indicate BH *q <* 0.05 across the 54-biomarker family. Of the 54 biomarkers, 51 estimates are plotted on the axes, one is reported below, and two unstable ratio estimates are omitted. The G40 analysis identifies 32 biomarkers with BH *q <* 0.05 across all 54; the estimate for the free cholesterol-to-cholesteryl esters ratio in medium LDL falls outside the axis range (HR 0.0311, 95% CI 0.0043–0.2264).

**Supplementary Fig. S5:**
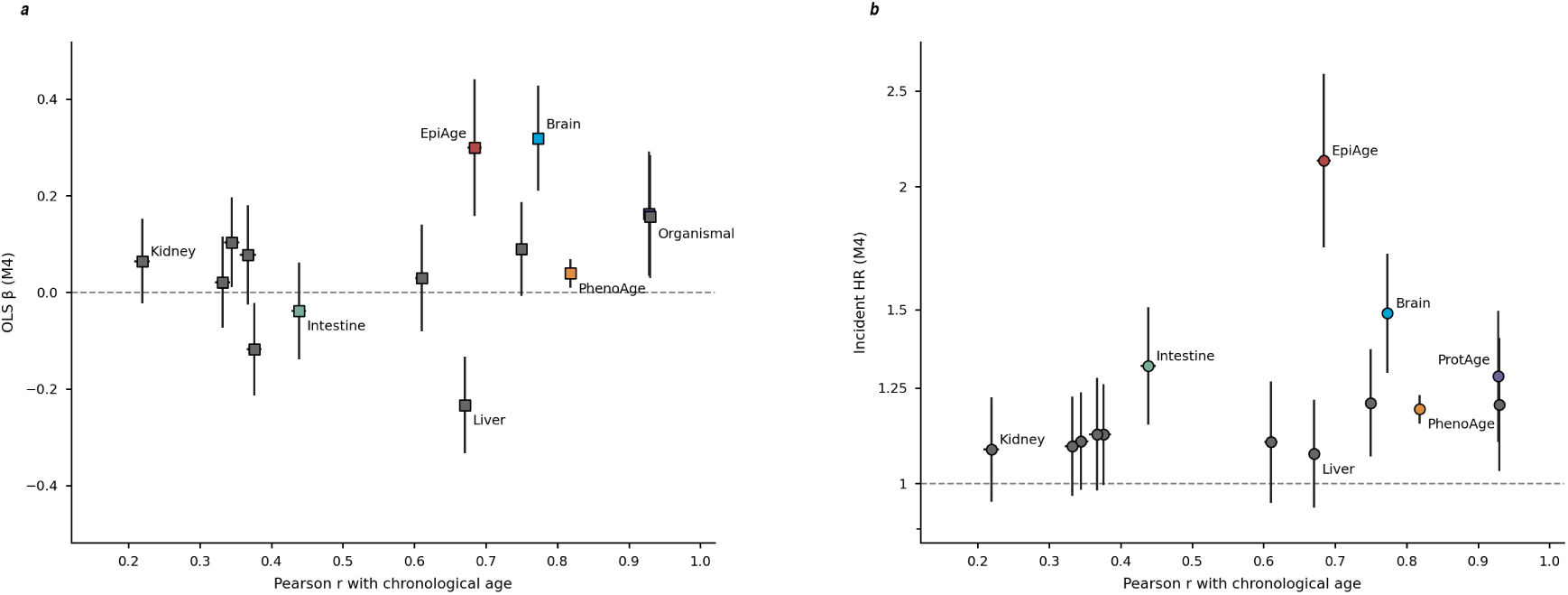
Accuracy of chronological-age prediction versus associations with epilepsy. **a**, Chronological-age Pearson *r* versus prevalent M4 acceleration difference. **b**, The same *r* versus incident M4 HR. Horizontal bars, Fisher-*z* 95% CIs for *r*; vertical bars, 95% CIs for the association. EpiAge’s age correlation uses five-fold out-of-fold predictions with the 16-analyte panel fixed.

## Supplementary Tables

**Table S1:** Baseline core covariates by ICD-10 G40 epilepsy group among participants with valid PhenoAge. Continuous variables are mean *±* SD; categorical variables are n (%).

| Variable | Prevalent epilepsy<br>(n=4,482) | Incident epilepsy<br>(n=2,918) | Never epilepsy<br>(n=408,515) |
|---|---|---|---|
| PhenoAgeAccel (years) | -1.29 ± 6.45 | -0.45 ± 6.84 | -2.13 ± 5.69 |
| Age (years) | 55.98 ± 8.10 | 58.92 ± 7.83 | 56.54 ± 8.09 |
| BMI (kg/m<sup>2</sup>) | 27.82 ± 5.17 | 28.10 ± 5.18 | 27.42 ± 4.77 |
| Townsend deprivation index | -0.50 ± 3.38 | -0.80 ± 3.31 | -1.33 ± 3.08 |
| Female | 2,244 (50.1%) | 1,359 (46.6%) | 219,912 (53.8%) |
| Current smoker | 651 (14.5%) | 421 (14.4%) | 42,737 (10.5%) |

**Table S2:** Cause-specific Cox hazard ratios (95% CI) per 1 s.d. higher baseline biological-age acceleration for first incident epilepsy after baseline, among participants without prevalent epilepsy. *n* is the terminal M7 analytic sample size for each clock.

| Clock | *n* | M0 | M1 | M2 | M3 | M4 | M5 | M6 | M7 |
|---|---|---|---|---|---|---|---|---|---|
| PhenoAge gap | 411,385 | 1.29 (1.26–1.33) | 1.27 (1.24–1.31) | 1.25 (1.21–1.28) | 1.22 (1.19–1.26) | 1.20 (1.17–1.24) | 1.20 (1.17–1.24) | 1.17 (1.13–1.21) | 1.16 (1.13–1.20) |
| PhenoAge residual | 411,385 | 1.27 (1.23–1.30) | 1.27 (1.23–1.30) | 1.24 (1.21–1.28) | 1.22 (1.18–1.25) | 1.20 (1.17–1.24) | 1.20 (1.16–1.23) | 1.17 (1.13–1.21) | 1.16 (1.12–1.20) |
| MetaboAge | 239,031 | 1.28 (1.23–1.34) | 1.27 (1.22–1.33) | 1.23 (1.18–1.29) | 1.20 (1.14–1.25) | 1.18 (1.13–1.23) | 1.17 (1.12–1.23) | 1.14 (1.09–1.19) | 1.13 (1.08–1.19) |
| ProtAge | 19,483 | 1.30 (1.12–1.51) | 1.32 (1.13–1.54) | 1.30 (1.12–1.52) | 1.30 (1.11–1.51) | 1.29 (1.11–1.51) | 1.29 (1.11–1.50) | 1.29 (1.10–1.50) | 1.28 (1.10–1.49) |
| Organismal | 19,456 | 1.20 (1.03–1.40) | 1.21 (1.04–1.41) | 1.19 (1.02–1.39) | 1.19 (1.02–1.39) | 1.19 (1.02–1.39) | 1.19 (1.02–1.39) | 1.18 (1.01–1.38) | 1.18 (1.01–1.38) |
| Artery | 34,218 | 1.19 (1.06–1.34) | 1.22 (1.07–1.38) | 1.21 (1.06–1.37) | 1.20 (1.06–1.37) | 1.19 (1.05–1.35) | 1.19 (1.05–1.35) | 1.18 (1.04–1.34) | 1.18 (1.04–1.33) |
| Brain | 27,576 | 1.45 (1.27–1.65) | 1.51 (1.32–1.74) | 1.49 (1.30–1.71) | 1.48 (1.29–1.70) | 1.47 (1.28–1.69) | 1.47 (1.28–1.68) | 1.46 (1.27–1.67) | 1.45 (1.26–1.67) |
| Heart | 37,906 | 1.11 (1.00–1.25) | 1.11 (0.99–1.25) | 1.10 (0.98–1.23) | 1.09 (0.97–1.22) | 1.08 (0.97–1.21) | 1.09 (0.97–1.22) | 1.09 (0.98–1.22) | 1.09 (0.98–1.22) |
| Immune | 25,924 | 1.10 (0.96–1.26) | 1.12 (0.98–1.29) | 1.11 (0.96–1.27) | 1.10 (0.95–1.26) | 1.09 (0.95–1.25) | 1.09 (0.95–1.25) | 1.09 (0.94–1.25) | 1.08 (0.94–1.25) |
| Intestine | 31,679 | 1.35 (1.19–1.54) | 1.40 (1.22–1.60) | 1.37 (1.20–1.57) | 1.35 (1.18–1.55) | 1.34 (1.17–1.54) | 1.34 (1.17–1.53) | 1.31 (1.14–1.50) | 1.30 (1.13–1.49) |
| Kidney | 38,627 | 1.13 (1.01–1.26) | 1.14 (1.02–1.28) | 1.12 (1.00–1.26) | 1.10 (0.98–1.24) | 1.09 (0.97–1.23) | 1.09 (0.97–1.22) | 1.08 (0.96–1.22) | 1.07 (0.95–1.21) |
| Liver | 32,153 | 1.09 (0.97–1.23) | 1.10 (0.97–1.25) | 1.08 (0.95–1.22) | 1.06 (0.94–1.21) | 1.06 (0.94–1.20) | 1.06 (0.94–1.20) | 1.05 (0.93–1.19) | 1.05 (0.93–1.19) |
| Lung | 35,701 | 1.12 (1.00–1.25) | 1.12 (1.00–1.26) | 1.12 (1.00–1.26) | 1.12 (0.99–1.25) | 1.11 (0.99–1.24) | 1.11 (0.98–1.24) | 1.11 (0.98–1.24) | 1.10 (0.98–1.24) |
| Muscle | 37,282 | 1.09 (0.97–1.22) | 1.10 (0.98–1.23) | 1.09 (0.97–1.22) | 1.08 (0.97–1.22) | 1.08 (0.96–1.21) | 1.08 (0.96–1.21) | 1.07 (0.96–1.20) | 1.08 (0.96–1.21) |
| Pancreas | 30,190 | 1.14 (1.00–1.30) | 1.17 (1.03–1.34) | 1.16 (1.02–1.32) | 1.15 (1.01–1.31) | 1.14 (1.00–1.29) | 1.14 (1.00–1.29) | 1.11 (0.97–1.26) | 1.10 (0.96–1.25) |

**Table S3:** Sequential ordinary least squares models for z-scored PhenoAge acceleration by epilepsy group versus never epilepsy. Coefficients are group differences in acceleration, expressed in s.d. (95% CI).

| Analysis | Model | *n* | *β* (95% CI) | *p* | *R*<sup>2</sup> |
|---|---|---|---|---|---|
| Prevalent versus never epilepsy | M0 | 412,997 | 0.15 (0.12–0.18) | <0.001 | 0.0002 |
|  | M1 | 412,997 | 0.14 (0.11–0.17) | <0.001 | 0.0296 |
|  | M2 | 412,997 | 0.10 (0.07–0.13) | <0.001 | 0.0327 |
|  | M3 | 412,997 | 0.09 (0.06–0.12) | <0.001 | 0.0547 |
|  | M4 | 412,997 | 0.07 (0.04–0.10) | <0.001 | 0.0722 |
|  | M5 | 412,997 | 0.07 (0.04–0.10) | <0.001 | 0.0729 |
|  | M6 | 412,997 | 0.02 (-0.01–0.05) | 0.185 | 0.1470 |
|  | M7 | 412,997 | 0.01 (-0.02–0.04) | 0.534 | 0.1498 |
| Incident versus never epilepsy | M0 | 411,385 | 0.29 (0.26–0.33) | <0.001 | 0.0006 |
|  | M1 | 411,385 | 0.26 (0.23–0.30) | <0.001 | 0.0300 |
|  | M2 | 411,385 | 0.24 (0.20–0.28) | <0.001 | 0.0330 |
|  | M3 | 411,385 | 0.21 (0.18–0.25) | <0.001 | 0.0550 |
|  | M4 | 411,385 | 0.19 (0.16–0.23) | <0.001 | 0.0725 |
|  | M5 | 411,385 | 0.19 (0.15–0.23) | <0.001 | 0.0732 |
|  | M6 | 411,385 | 0.15 (0.12–0.19) | <0.001 | 0.1473 |
|  | M7 | 411,385 | 0.14 (0.11–0.18) | <0.001 | 0.1501 |

**Table S4:** Training targets and input layers for biological-age clocks used in this study.

| Clock | Source | Training population | Inputs | Trained for |
|---|---|---|---|---|
| PhenoAge | Liu et al. 2018 | NHANES III (US survey with mortality follow-up) | 9 routine blood biomarkers + chronological age | All-cause mortality (phenotypic age) |
| MetaboAge | Zhang et al. 2024 | UK Biobank (∼250,000; England/Wales train, Scotland validate) | 54 Nightingale NMR biomarkers (LASSO Cox) | All-cause mortality |
| ProtAge | Argentieri et al. 2024; retrained here | UK Biobank Olink (∼45,000 published; listwise CC retrain) | 204 age-related proteins | Chronological age |
| Organ clocks | Wang et al. 2025; retrained here | UK Biobank Olink (∼44,000 published; listwise CC retrain) | Organ-enriched age-related protein panels | Chronological age |
| Cell-type clocks | Ding et al. 2026; published coefficients | UK Biobank Olink Explore 3072 (published training) | Cell-type / lineage protein panels (Olink 3k) | Chronological age (LOWESS age gap) |

**Table S5:** Terminal M7 associations of biological-age clocks with epilepsy. Incident Cox estimates are cause-specific hazard ratios (95% CI) per 1 s.d. higher baseline acceleration; cross-sectional ordinary least squares estimates are *β* coefficients (95% CI) for prevalent or incident versus never epilepsy at baseline. Full M0–M7 estimates are provided in the source CSV files.

|  | Incident Cox |  | Prevalent OLS |  | Incident OLS |  |
| Clock | *n* | HR (95% CI) | *n* | β (95% CI) | *n* | β (95% CI) |
|---|---|---|---|---|---|---|
| PhenoAge gap | 411,385 | 1.16 (1.13–1.20) | 412,997 | 0.01 (-0.02–0.04) | 411,385 | 0.14 (0.11–0.18) |
| PhenoAge residual | 411,385 | 1.16 (1.12–1.20) | 412,997 | 0.01 (-0.02–0.04) | 411,385 | 0.15 (0.11–0.18) |
| MetaboAge | 239,031 | 1.13 (1.08–1.19) | 239,882 | -0.10 (-0.14 to -0.06) | 239,031 | 0.11 (0.07–0.16) |
| ProtAge | 19,483 | 1.28 (1.10–1.49) | 19,556 | 0.15 (0.02–0.27) | 19,483 | 0.21 (0.06–0.36) |
| Organismal | 19,456 | 1.18 (1.01–1.38) | 19,539 | 0.15 (0.02–0.27) | 19,456 | 0.13 (-0.02–0.28) |
| Artery | 34,218 | 1.18 (1.04–1.33) | 34,369 | 0.07 (-0.03–0.16) | 34,218 | 0.13 (0.01–0.25) |
| Brain | 27,576 | 1.45 (1.26–1.67) | 27,677 | 0.30 (0.19–0.40) | 27,576 | 0.31 (0.18–0.44) |
| Heart | 37,906 | 1.09 (0.98–1.22) | 38,066 | 0.08 (-0.01–0.18) | 37,906 | 0.07 (-0.04–0.19) |
| Immune | 25,924 | 1.08 (0.94–1.25) | 26,037 | 0.03 (-0.07–0.14) | 25,924 | 0.06 (-0.07–0.19) |
| Intestine | 31,679 | 1.30 (1.13–1.49) | 31,814 | -0.04 (-0.14–0.06) | 31,679 | 0.21 (0.09–0.33) |
| Kidney | 38,627 | 1.07 (0.95–1.21) | 38,794 | 0.05 (-0.04–0.14) | 38,627 | 0.06 (-0.05–0.16) |
| Liver | 32,153 | 1.05 (0.93–1.19) | 32,284 | -0.25 (-0.35 to -0.15) | 32,153 | 0.04 (-0.08–0.16) |
| Lung | 35,701 | 1.10 (0.98–1.24) | 35,841 | -0.12 (-0.22 to -0.03) | 35,701 | 0.08 (-0.03–0.20) |
| Muscle | 37,282 | 1.08 (0.96–1.21) | 37,441 | 0.02 (-0.08–0.11) | 37,282 | 0.06 (-0.06–0.17) |
| Pancreas | 30,190 | 1.10 (0.96–1.25) | 30,323 | 0.06 (-0.04–0.16) | 30,190 | 0.08 (-0.04–0.21) |

**Table S6:** Missing covariate data by strict-G40 epilepsy group. Asterisks denote categorical covariates, which retain an explicit missingness category in regression models.

| Covariate | Prevalent |  | Incident |  | Never |  | Total |  |
|  | *n* | *%* | *n* | *%* | *n* | *%* | *n* | *%* |
|---|---|---|---|---|---|---|---|---|
| Baseline age | 0 | 0.0 | 0 | 0.0 | 0 | 0.0 | 0 | 0.0 |
| Sex* | 0 | 0.0 | 0 | 0.0 | 0 | 0.0 | 0 | 0.0 |
| Ethnicity* | 16 | 0.3 | 10 | 0.3 | 872 | 0.2 | 898 | 0.2 |
| Body mass index | 91 | 1.7 | 53 | 1.5 | 2,959 | 0.6 | 3,103 | 0.6 |
| Smoking status* | 16 | 0.3 | 10 | 0.3 | 865 | 0.2 | 891 | 0.2 |
| Alcohol intake frequency* | 16 | 0.3 | 10 | 0.3 | 871 | 0.2 | 897 | 0.2 |
| Physical activity (IPAQ group)* | 1,662 | 30.5 | 1,012 | 28.4 | 114,428 | 23.2 | 117,102 | 23.3 |
| Education* | 56 | 1.0 | 48 | 1.3 | 4,530 | 0.9 | 4,634 | 0.9 |
| Townsend deprivation index | 4 | 0.1 | 2 | 0.1 | 615 | 0.1 | 621 | 0.1 |

**Table S7:**
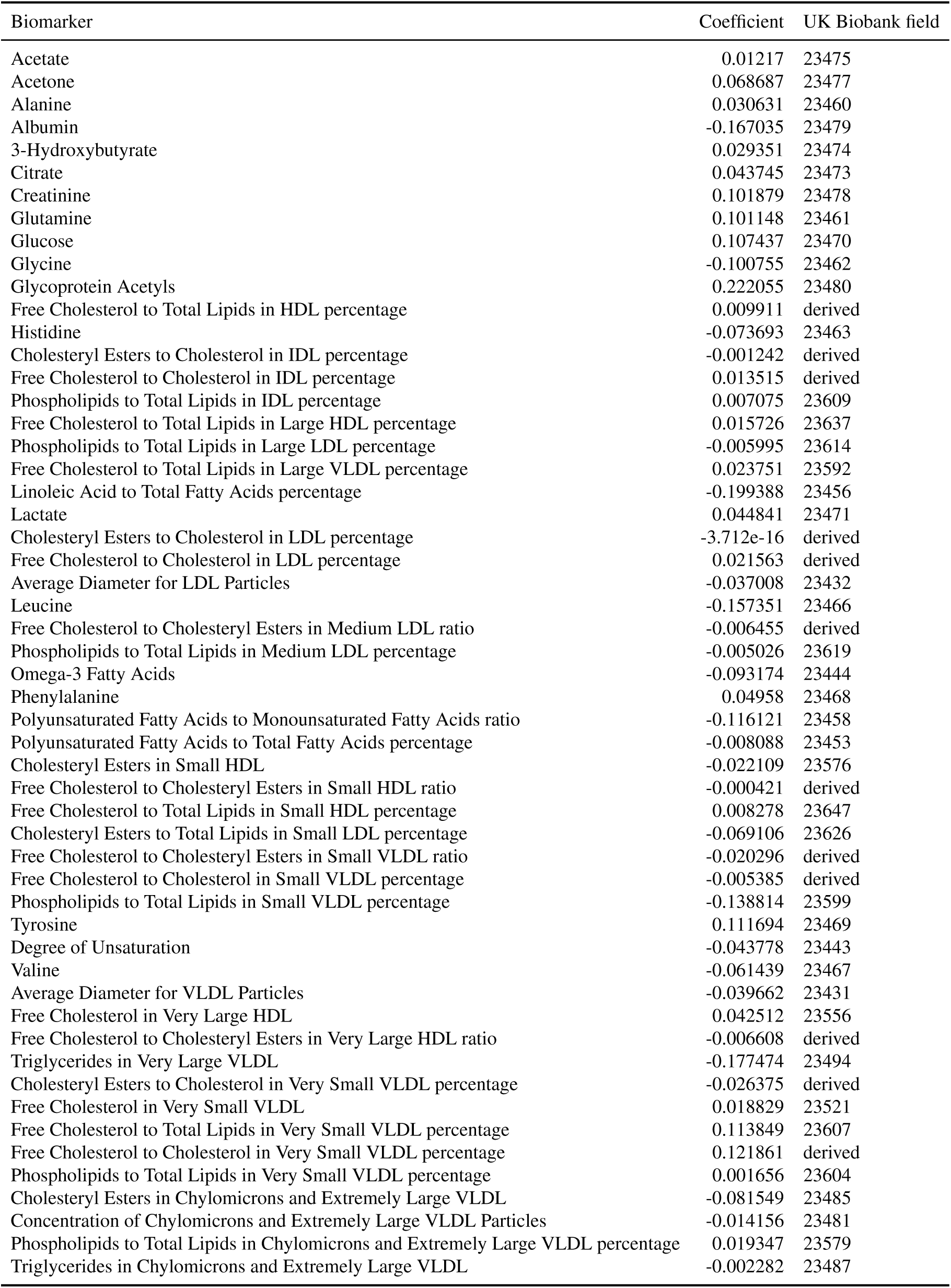
Fixed coefficients used for the 54-marker MetaboAge score based on the panel selected by Zhang et al.^15^. Coefficients were applied to z-scored biomarker values without refitting. The weighted sum was residualised and z-scored as described in Methods. Rows marked “derived” are lipoprotein percentage or ratio features computed from pairs of UK Biobank NMR fields rather than exported as a single field.

**Table S8:** Age-related proteins defining the ProtAge clock retrained in this study. Gene symbols are taken from the 204-protein panel of Argentieri et al.^16^; fitted model weights were not publicly available. 204 of 204 gene symbols were matched to UK Biobank Olink instance 0 columns; listed proteins present in UKB were retained for training (panel-preserving quality control).

| Gene symbol (alphabetical) |  |  |  |  |  |  |  |
|---|---|---|---|---|---|---|---|
| ACRV1 | ACTA2 | ADA | ADAMTS13 | ADAMTS15 | ADAMTS16 | ADAMTSL5 | ADGRG1 |
| AFP | AGER | AGRP | AHNAK2 | ANGPT2 | BAG3 | BCAN | BGLAP |
| BOC | BSG | C19orf12 | C1QL2 | CA14 | CA4 | CALB1 | CCDC80 |
| CCL28 | CCN5 | CD1C | CD248 | CD8A | CD93 | CDCP1 | CDH2 |
| CDH3 | CDHR2 | CDON | CELSR2 | CFHR5 | CHGB | CHIT1 | CHRDL1 |
| CHRDL2 | CKAP4 | CLEC14A | CNTN5 | COL15A1 | COL6A3 | COL9A1 | CR2 |
| CRH | CRTAC1 | CRYBB2 | CSPG5 | CST1 | CST5 | CTHRC1 | CTSF |
| CTSV | CXADR | CXCL12 | CXCL14 | CXCL17 | CXCL9 | CYB5R2 | CYTL1 |
| DCBLD2 | DCN | DIPK2B | DKK3 | DKKL1 | DLK1 | DMP1 | DPEP2 |
| DPT | EDA2R | EDDM3B | EDIL3 | EFEMP1 | EFHD1 | EGFR | ELN |
| ENAH | ENG | ENO3 | ENPP2 | ENPP5 | ERBB4 | FABP4 | FAM3B |
| FAP | FAS | FASLG | FBLN2 | FCRL2 | FGF5 | FSHB | FSTL1 |
| GAS6 | GDF15 | GFAP | GFRAL | GHRL | GIP | GIPC2 | GP2 |
| GZMB | HAVCR1 | HMCN2 | HSD11B1 | IGDCC4 | IL17D | IL5RA | IL7R |
| INSL3 | ITGAV | ITGB5 | ITGBL1 | KIF22 | KIT | KLK14 | KLK3 |
| KLK4 | KLK7 | KLK8 | KLRF1 | L1CAM | LACRT | LECT2 | LEG1 |
| LHB | LMOD1 | LPO | LTBP2 | LYPD3 | MAMDC4 | MATN3 | MEP1B |
| MEPE | MERTK | MFGE8 | MLN | MMP12 | MOG | MXRA8 | NCAN |
| NEFL | NME3 | NOTCH3 | NPL | NPTX2 | NTF3 | NTF4 | NTproBNP |
| ODAM | PAEP | PAMR1 | PINLYP | PKD1 | PLAT | PODXL2 | POMC |
| PRELP | PRL | PRND | PROK1 | PSPN | PTGDS | PTN | PTPRM |
| PTPRN2 | PTPRR | PTPRZ1 | REN | RET | RGMA | RGMB | RLN2 |
| ROBO1 | RRM2 | SCARF2 | SCG2 | SCG3 | SCGB1A1 | SDK2 | SEPTIN3 |
| SOD2 | SORCS2 | SOST | SPINK1 | SPON2 | SPRR3 | SRPX | SUSD2 |
| SUSD5 | TFF1 | THBS2 | TNFRSF11B | TNFRSF13B | TNFSF13 | TNXB | TSPAN1 |
| WFDC2 | WIF1 | WNT9A | XCL1 |  |  |  |  |

**Table S9:** Age-related proteins defining Wang et al. organ-specific proteomic clocks retrained in this study. Lists are taken from the organ-clock protein panels of Wang et al.^17^; fitted model weights were not publicly available. Each row is one organ clock; proteins are UK Biobank Olink gene symbols.

| Organ | *n* | Age-related proteins (gene symbols) |
|---|---|---|
| Organismal | 240 | ACRV1, ACTA2, ADA, ADAMTS15, ADAMTS16, ADAMTSL5, ADGRG1, AFP, AGER, AGRP, ANGPTL1, ANXA1, ATRN, BAG3, BCAN, BGLAP, BOC, BPIFB2, BSG, C1QL2, CA12, CA14, CA4, CALB1, CAPS, CCDC80, CCL11, CCN5, CD1C, CD248, CD83, CD8A, CD93, CDCP1, CDH2, CDH3, CDHR2, CDON, CELSR2, CGA, CGB3_CGB5_CGB8, CHGA, CHGB, CHIT1, CHRDL1, CLEC14A, CLEC4A, CNTN5, COL15A1, COL4A1, COL6A3, COL9A1, COLEC12, CPA1, CR2, CRH, CRTAC1, CRYBB2, CSF3, CST5, CTHRC1, CTSF, CTSV, CXCL12, CXCL14, CXCL17, CXCL9, CYB5R2, CYTL1, DCBLD2, DCN, DKKL1, DLK1, DUSP13, EDA2R, EFEMP1, EGFR, ELN, ENAH, ENG, ENPP2, ENPP5, EPHA4, ERBB4, FABP4, FAP, FASLG, FBLN2, FCRL2, FGF5, FGFBP3, FLT3LG, FSHB, GAS6, GDF15, GFAP, GFRA1, GFRAL, GIP, GIPC2, GP2, HAVCR1, HSD11B1, HSPG2, IGDCC4, IL17D, IL18RAP, IL5RA, IL7R, INSL3, ITGAV, ITGB5, ITGBL1, KIT, KLK1, KLK14, KLK3, KLK4, KLK7, KLK8, KLRF1, KRT5, L1CAM, LAG3, LAMA4, LAMP2, LECT2, LEFTY2, LEG1, LEP, LEPR, LILRB4, LMOD1, LPO, LTBP2, LYPD3, MATN3, MEGF10, MEP1B, MEPE, MFGE8, MLN, MMP12, MOG, MST1, MXRA8, MZB1, NAGK, NAGPA, NCAN, NEFL, NELL2, NFASC, NHLRC3, NME3, NOTCH3, NPL, NPTX2, NTF3, NTF4, NTproBNP, OBP2B, ODAM, OGN, OMD, OMG, PADI2, PAEP, PAMR1, PCDH1, PCDH9, PDCD1, PER3, PIGR, PIK3IP1, PINLYP, PKD1, PLAT, PLG, PODXL2, POMC, PPY, PRELP, PRL, PROK1, PRR4, PRTG, PSPN, PTGDS, PTN, PTPRN2, PTPRR, PTPRZ1, QPCT, RET, RGMB, RLN2, ROBO1, RRM2, SBSN, SCARF2, SCG2, SCG3, SCLY, SDK2, SEMA7A, SEPTIN3, SFRP4, SHBG, SLITRK6, SNX2, SOD2, SORCS2, SOST, SPESP1, SPINK1, SPINK2, SPINT3, SPOCK1, SPON2, SPRR3, SRPX, SSC4D, STX1B, SUSD2, SUSD5, TAFA5, TCOF1, TFF1, THBS2, TNFRSF11B, TNFRSF13B, TNFSF13, TNXB, TSPAN1, WFDC2, WIF1, WNT9A, XCL1, ZNRD2 |
| Artery | 19 | ACAN, BGN, COMP, CRLF1, CYTL1, EFEMP1, ELN, FN1, FRZB, HTR1B, ITGBL1, LTBP2, MCAM, MFGE8, OGN, PRKG1, SOST, SUSD5, TNFRSF11B |
| Brain | 70 | ABCA2, ADAM22, ANGPTL7, APLP1, APOD, BCAN, BRSK2, C1QL2, CA11, CA14, CDH15, CEND1, CHL1, CNDP1, CNTN1, CNTN2, CNTNAP2, CNTNAP4, COL28A1, CRH, CRTAM, CRYM, CSPG5, DNM1, DNM3, EXTL1, FGFBP2, FLT3, GFAP, GFRA3, GPR158, GPR37, GRIK2, IGSF21, KCNIP4, KLK6, LCN15, LRTM2, MAPK9, MAPT, MDGA1, MEGF10, MEGF11, MEPE, MOG, NCAN, NEFL, NPTX1, OMG, OXT, PMCH, PPP3R1, PTPRR, QDPR, RAB33A, RAB37, RBFOX3, SCRN1, SEZ6L, SNAP25, SPOCK1, STX1B, SV2A, SYT1, THY1, TMEM132A, TMPRSS5, TNR, VSNL1, VWC2L |
| Heart | 5 | BMP10, MYL3, NMRK2, NPPB, PXDNL |
| Immune | 76 | ADGRE1, ADGRE2, AHSP, APBB1IP, APOBR, CD177, CD1C, CD244, CD48, CD5L, CD72, CD79B, CD8A, CEACAM8, CFP, CLC, CLEC4D, CR1, CR2, CSF1R, CSF3R, CST7, CXCL13, CXCL6, EVI2B, FCAR, FCER2, FCGR2A, FCGR3B, FCN1, FCRL1, FCRL2, FCRL3, FCRL5, FGR, FOLR3, GNLY, GZMA, GZMB, GZMH, HBQ1, HCLS1, HMOX1, ICAM3, IL18RAP, IL1R2, IL24, IL2RB, ITGAM, ITGB2, KIR2DL3, KLRF1, LAT2, LCP1, LILRA2, LILRA5, LRTM1, LTB, MMP9, NCR1, OSM, PADI4, PF4, PGLYRP1, PRG3, PRTN3, PSTPIP2, SELL, SELPLG, SIGLEC7, STAB2, TARM1, TNFRSF10C, TNFRSF13C, TNFRSF1B, VSIR |
| Intestine | 22 | ALPI, CCL11, CCL25, CDH17, CEACAM18, FABP2, FABP6, GPA33, GUCA2A, GUCY2C, LGALS4, MEP1A, MEP1B, MUC13, MUC2, NXPE4, OLFM4, PPP1R14D, PYY, RBP2, REG4, SPINK4 |
| Kidney | 6 | CALCA, CYP24A1, FCAMR, NPHS2, PTH1R, UMOD |
| Liver | 62 | A1BG, ADH4, AFM, AGXT, AHSG, AMBP, ANG, ANGPTL3, APCS, APOA1, APOA2, APOC1, APOF, APOM, ASGR1, ASGR2, C4BPB, C5, C9, CCL16, CFB, CFHR5, CLEC4M, CPB2, DBH, DHODH, F11, F12, F2, F7, F9, FETUB, FGA, FGF21, FGL1, FTCD, GDF2, HAO1, HGFAC, HRG, IGFBP1, ITIH1, ITIH3, ITIH4, KLKB1, LBP, LECT2, MST1, ORM1, PLG, PON1, PROC, RIDA, SERPINA11, SERPINA6, SERPINA7, SERPINC1, SERPIND1, SERPINF2, TDO2, TTR, UPB1 |
| Lung | 11 | ADAMTS8, AGER, ALPP, CCL18, CSF2, SCGB1A1, SCGB3A2, SFTPA1, SFTPA2, SFTPD, VIPR1 |
| Muscle | 9 | CA3, ENO3, IDI2, KLHL41, MYBPC1, MYBPC2, MYH4, MYL1, MYLPF |
| Pancreas | 23 | AMY2A, AMY2B, CELA2A, CPA1, CPB1, CTRB1, CTRL, CUZD1, GCG, GP2, KIRREL2, KLK1, PLA2G1B, PM20D1, PNLIP, PNLIPRP1, PNLIPRP2, PPY, PRSS2, REG1A, REG1B, SERPINI2, SPINK1 |

**Table S10:** All of Us prospective analysis cohorts. Strict source ICD-10-CM G40 or ICD-9-CM 345 epilepsy. Panel-completion models exclude diagnoses on or before the final contributing PhenoAge measurement; first-lab models exclude diagnoses on or before the first. The narrow-window sensitivity requires all nine analytes within *±*7 days of an anchor date. Withheld denotes complementary disclosure suppression, not missing data.

| Analysis | Participants | Events | Censoring |
|---|---|---|---|
| PhenoAge, panel completion (primary) | Withheld | 1,869 | OMOP |
| PhenoAge, first-lab sensitivity | 66,552 | 3,946 | OMOP |
| PhenoAge, ±7-day sensitivity | 37,158 | 1,127 | Administrative |
| Olink at-risk cohort | 8,457 | 66 | OMOP |

**Table S11:** Primary All of Us panel-completion PhenoAge M0–M7 ladder. Follow-up starts after all nine contributing laboratory measurements; epilepsy on or before completion is excluded. OMOP observation-period censoring; 1,869 events at every model, participant N withheld by complementary suppression. The same 12.6614-year acceleration standard deviation is used throughout.

| Model | HR (95% CI) | *p* |
|---|---|---|
| M0 | 1.36 (1.32–1.41) | < 0.001 |
| M1 | 1.32 (1.28–1.37) | < 0.001 |
| M2 | 1.33 (1.28–1.37) | < 0.001 |
| M3 | 1.34 (1.29–1.38) | < 0.001 |
| M4 | 1.32 (1.28–1.37) | < 0.001 |
| M5 | 1.32 (1.28–1.37) | < 0.001 |
| M6 | 1.32 (1.27–1.36) | < 0.001 |
| M7 | 1.29 (1.24–1.33) | < 0.001 |

**Table S12:** All of Us OMOP-censored incident estimates at M4 and M7. PhenoAge uses panel-completion follow-up (1,869 events); Olink clocks use plasma collection (cohort 8,457 participants, 66 events; per-clock counts withheld). Hazard ratios per 1 s.d.; *q* is Benjamini–Hochberg-adjusted within clock family and model, including all 74 Ding clocks. The two endothelial-cell clocks are listed separately as clocks 1 and 2. Basal keratinocyte, breast myoepithelial and cytotrophoblast clocks were fitted separately. Their estimates and q values are not displayed because the fits returned extreme estimates with very wide confidence intervals

| Clock | M4 HR (95% CI) | *q* | M7 HR (95% CI) | *q* |
|---|---|---|---|---|
| PhenoAge acceleration | 1.32 (1.28–1.37) | < 0.001 | 1.29 (1.24–1.33) | < 0.001 |
| ProtAge | 1.34 (1.10–1.64) | 0.0044 | 1.33 (1.08–1.62) | 0.0059 |
| Brain organ clock | 1.37 (1.08–1.75) | 0.0305 | 1.39 (1.09–1.77) | 0.0282 |
| Immune organ clock | 1.23 (0.96–1.57) | 0.1462 | 1.23 (0.96–1.57) | 0.1576 |
| Organismal organ clock | 1.33 (1.08–1.63) | 0.0305 | 1.31 (1.07–1.61) | 0.0282 |
| Liver organ clock | 1.08 (0.84–1.39) | 0.5626 | 1.07 (0.83–1.39) | 0.5829 |
| Artery organ clock | 1.08 (0.85–1.38) | 0.5626 | 1.07 (0.84–1.37) | 0.5829 |
| Intestine organ clock | 1.25 (0.97–1.60) | 0.1462 | 1.24 (0.96–1.59) | 0.1576 |
| Adipocytes | 1.09 (0.85–1.39) | 0.6136 | 1.06 (0.82–1.37) | 0.6972 |
| Alveolar cells type 1 | 0.92 (0.72–1.17) | 0.6178 | 0.90 (0.70–1.16) | 0.5742 |
| Alveolar cells type 2 | 1.13 (0.88–1.46) | 0.4575 | 1.11 (0.86–1.44) | 0.5742 |
| Astrocytes | 1.32 (1.06–1.64) | 0.0531 | 1.33 (1.06–1.67) | 0.0591 |
| B-cells | 1.31 (1.06–1.63) | 0.0531 | 1.29 (1.04–1.61) | 0.0846 |
| Basal keratinocytes | Not reliably estimable | – | Not reliably estimable | – |
| Basal prostatic cells | 1.08 (0.84–1.39) | 0.6287 | 1.08 (0.83–1.39) | 0.6532 |
| Basal respiratory cells | 1.25 (1.01–1.56) | 0.1088 | 1.24 (0.99–1.54) | 0.1494 |
| Basal squamous epithelial cells | 1.27 (0.58–2.75) | 0.6287 | 1.27 (0.59–2.77) | 0.6348 |
| Bipolar cells | 0.95 (0.72–1.25) | 0.7843 | 0.95 (0.72–1.25) | 0.7709 |
| Brain glia | 1.43 (1.15–1.78) | 0.0168 | 1.45 (1.16–1.82) | 0.0219 |
| Breast glandular cells | 1.01 (0.77–1.32) | 0.9577 | 1 (0.77–1.31) | 0.9842 |
| Breast myoepithelial cells | Not reliably estimable | – | Not reliably estimable | – |
| Cardiomyocytes | 1.34 (1.09–1.64) | 0.0503 | 1.34 (1.08–1.66) | 0.0567 |
| Cholangiocytes | 1.19 (0.91–1.54) | 0.3248 | 1.20 (0.92–1.56) | 0.3249 |
| Ciliated cells | 1.16 (0.97–1.40) | 0.2161 | 1.14 (0.95–1.38) | 0.3069 |
| Club cells | 0.94 (0.74–1.19) | 0.6636 | 0.94 (0.74–1.20) | 0.6972 |
| Collecting duct cells | 1.10 (0.84–1.44) | 0.6136 | 1.11 (0.85–1.45) | 0.6027 |
| Cone photoreceptor cells | 1.02 (0.80–1.30) | 0.9261 | 1.02 (0.79–1.32) | 0.8951 |
| Cytotrophoblasts | Not reliably estimable | – | Not reliably estimable | – |
| Dendritic cells | 1.20 (0.96–1.50) | 0.2147 | 1.17 (0.93–1.48) | 0.3069 |
| Distal enterocytes | 1.22 (0.97–1.55) | 0.1928 | 1.22 (0.96–1.55) | 0.2123 |
| Distal tubular cells | 1.28 (1–1.64) | 0.1146 | 1.26 (0.98–1.62) | 0.1632 |
| Endothelial cells (clock 1) | 1.33 (1.04–1.71) | 0.0754 | 1.33 (1.03–1.71) | 0.0919 |
| Endothelial cells (clock 2) | 1.21 (0.94–1.56) | 0.2392 | 1.20 (0.94–1.55) | 0.2814 |
| Enteroendocrine cells | 1.36 (1.08–1.72) | 0.0507 | 1.37 (1.08–1.74) | 0.0586 |
| Erythroid cells | 1.14 (0.89–1.46) | 0.4333 | 1.12 (0.88–1.44) | 0.4993 |
| Excitatory neurons | 1.38 (1.09–1.75) | 0.0503 | 1.41 (1.11–1.79) | 0.0517 |
| Exocrine glandular cells | 1.37 (1.14–1.64) | 0.0168 | 1.36 (1.13–1.64) | 0.0219 |
| Fibroblasts | 1.14 (0.90–1.45) | 0.4044 | 1.14 (0.89–1.45) | 0.4283 |
| Gastric mucus-secreting cells | 1.33 (1.07–1.66) | 0.0511 | 1.32 (1.06–1.65) | 0.0591 |
| Gastrointestinal epithelial | 1.28 (1.02–1.61) | 0.0991 | 1.27 (1.01–1.62) | 0.1194 |
| Glandular and luminal cells | 1.16 (0.87–1.55) | 0.4462 | 1.15 (0.86–1.54) | 0.4992 |
| Glandular cells | 1.22 (1.00–1.50) | 0.1189 | 1.21 (0.98–1.49) | 0.1632 |
| Granulocytes | 1.32 (1.08–1.62) | 0.0503 | 1.32 (1.07–1.63) | 0.0590 |
| Hepatocytes | 1.04 (0.82–1.33) | 0.7851 | 1.03 (0.81–1.31) | 0.8515 |
| Immune cells | 1.44 (1.15–1.80) | 0.0168 | 1.43 (1.14–1.79) | 0.0224 |
| Inhibitory neurons | 1.35 (1.04–1.76) | 0.0762 | 1.33 (1.02–1.73) | 0.1077 |
| Intestinal goblet cells | 1.16 (0.93–1.46) | 0.3207 | 1.16 (0.92–1.46) | 0.3378 |
| Ionocytes | 0.96 (0.75–1.23) | 0.7884 | 0.94 (0.73–1.21) | 0.6972 |
| Lymphatic endothelial cells | 1.30 (1.09–1.56) | 0.0445 | 1.30 (1.08–1.57) | 0.0517 |
| Lymphoid lineage | 1.53 (1.22–1.92) | 0.0168 | 1.53 (1.21–1.93) | 0.0219 |
| Macrophages | 1.18 (0.94–1.49) | 0.2737 | 1.16 (0.91–1.47) | 0.3611 |
| Melanocytes | 1.38 (1–1.89) | 0.1124 | 1.36 (0.99–1.88) | 0.1477 |
| Mesothelial cells | 1.17 (0.94–1.45) | 0.2882 | 1.16 (0.93–1.45) | 0.3378 |
| Microglial cells | 1.29 (1.04–1.60) | 0.0738 | 1.28 (1.03–1.60) | 0.0919 |
| Monocytes | 1.16 (0.90–1.49) | 0.3957 | 1.15 (0.89–1.48) | 0.4283 |
| Mucus glandular cells | 1.08 (0.85–1.37) | 0.6287 | 1.08 (0.85–1.38) | 0.6234 |
| Muller glia cells | 0.99 (0.77–1.27) | 0.9390 | 0.98 (0.76–1.27) | 0.9247 |
| Muscle cells | 1.28 (1.06–1.54) | 0.0507 | 1.28 (1.06–1.54) | 0.0591 |
| Myeloid lineage | 1.25 (0.99–1.56) | 0.1194 | 1.24 (0.98–1.56) | 0.1632 |
| NEFL-C1QL2 proj neurons | 1.23 (0.98–1.54) | 0.1479 | 1.22 (0.97–1.54) | 0.1734 |
| NK-cells | 1.29 (1.01–1.64) | 0.1013 | 1.28 (1.01–1.64) | 0.1194 |
| Nervous system | 1.42 (1.15–1.76) | 0.0168 | 1.43 (1.15–1.78) | 0.0219 |
| Neurons | 1.24 (1.03–1.49) | 0.0766 | 1.24 (1.02–1.51) | 0.0919 |
| Oligodendrocyte precursor cells | 1.33 (1.07–1.66) | 0.0511 | 1.32 (1.06–1.65) | 0.0591 |
| Oligodendrocytes | 1.31 (1.08–1.59) | 0.0503 | 1.31 (1.07–1.60) | 0.0586 |
| Pancreatic endocrine cells | 1.08 (0.84–1.40) | 0.6287 | 1.07 (0.82–1.38) | 0.6972 |
| Paneth cells | 1.34 (1.07–1.67) | 0.0511 | 1.33 (1.06–1.68) | 0.0591 |
| Plasma cells | 1.25 (1.05–1.50) | 0.0531 | 1.26 (1.05–1.52) | 0.0591 |
| Proximal enterocytes | 1.44 (1.16–1.79) | 0.0168 | 1.43 (1.14–1.78) | 0.0224 |
| Proximal tubular cells | 1.20 (0.95–1.52) | 0.2243 | 1.20 (0.95–1.53) | 0.2525 |
| Respiratory epithelial | 0.94 (0.73–1.20) | 0.6636 | 0.92 (0.72–1.18) | 0.6348 |
| Retinal cells | 1.15 (0.89–1.49) | 0.4107 | 1.17 (0.90–1.53) | 0.3726 |
| Rod photoreceptor cells | 1.11 (0.86–1.44) | 0.5606 | 1.10 (0.85–1.44) | 0.6027 |
| Schwann cells | 1.25 (1.00–1.56) | 0.1146 | 1.25 (1.00–1.57) | 0.1327 |
| Secretory cells | 1.30 (1.04–1.62) | 0.0707 | 1.28 (1.02–1.60) | 0.1077 |
| Serous glandular cells | 1.30 (1.02–1.66) | 0.1013 | 1.29 (1.01–1.65) | 0.1182 |
| Skeletal myocytes | 1.27 (1.06–1.53) | 0.0511 | 1.27 (1.05–1.53) | 0.0591 |
| Skin epithelial | 1.01 (0.79–1.30) | 0.9524 | 0.99 (0.77–1.27) | 0.9290 |
| Smooth muscle cells | 1.21 (0.93–1.56) | 0.2737 | 1.19 (0.91–1.55) | 0.3378 |
| Suprabasal keratinocytes | 1.15 (0.92–1.44) | 0.3330 | 1.15 (0.92–1.43) | 0.3726 |
| T-cells | 1.16 (0.89–1.50) | 0.4044 | 1.16 (0.88–1.51) | 0.4283 |
| Urogenital epithelial | 1.28 (1–1.63) | 0.1124 | 1.27 (0.99–1.63) | 0.1510 |

**Table S13:** Cross-cohort comparison of incident clock associations. AoU PhenoAge uses panel completion; other AoU clocks use plasma collection. Two-sided heterogeneity tests compare independent cohort log hazard ratios using confidence-interval-derived standard errors; tests are unadjusted. Cohort-specific standardization, adjustment and ascertainment differ.

| Clock | Model | UKB HR (95% CI) | AoU HR (95% CI) | Heterogeneity *p* |
|---|---|---|---|---|
| ProtAge | M4 | 1.29 (1.11–1.51) | 1.34 (1.10–1.64) | 0.7816 |
| Brain organ clock | M4 | 1.47 (1.28–1.69) | 1.37 (1.08–1.75) | 0.6231 |
| Immune organ clock | M4 | 1.09 (0.95–1.25) | 1.23 (0.96–1.57) | 0.3980 |
| Organismal organ clock | M4 | 1.19 (1.02–1.39) | 1.33 (1.08–1.63) | 0.3945 |
| Liver organ clock | M4 | 1.06 (0.94–1.20) | 1.08 (0.84–1.39) | 0.9011 |
| Artery organ clock | M4 | 1.19 (1.05–1.35) | 1.08 (0.85–1.38) | 0.4877 |
| Intestine organ clock | M4 | 1.34 (1.17–1.54) | 1.25 (0.97–1.61) | 0.6184 |
| PhenoAge acceleration | M4 | 1.20 (1.17–1.24) | 1.32 (1.28–1.37) | < 0.001 |
| ProtAge | M7 | 1.28 (1.10–1.49) | 1.33 (1.08–1.62) | 0.7709 |
| Brain organ clock | M7 | 1.45 (1.26–1.67) | 1.39 (1.09–1.77) | 0.7520 |
| Immune organ clock | M7 | 1.08 (0.94–1.25) | 1.23 (0.96–1.57) | 0.3864 |
| Organismal organ clock | M7 | 1.18 (1.01–1.38) | 1.31 (1.07–1.61) | 0.4179 |
| Liver organ clock | M7 | 1.05 (0.93–1.19) | 1.08 (0.83–1.39) | 0.8667 |
| Artery organ clock | M7 | 1.18 (1.04–1.33) | 1.07 (0.84–1.37) | 0.5100 |
| Intestine organ clock | M7 | 1.30 (1.13–1.49) | 1.24 (0.96–1.59) | 0.7472 |
| PhenoAge acceleration | M7 | 1.16 (1.13–1.20) | 1.29 (1.24–1.33) | < 0.001 |

**Table S14:**
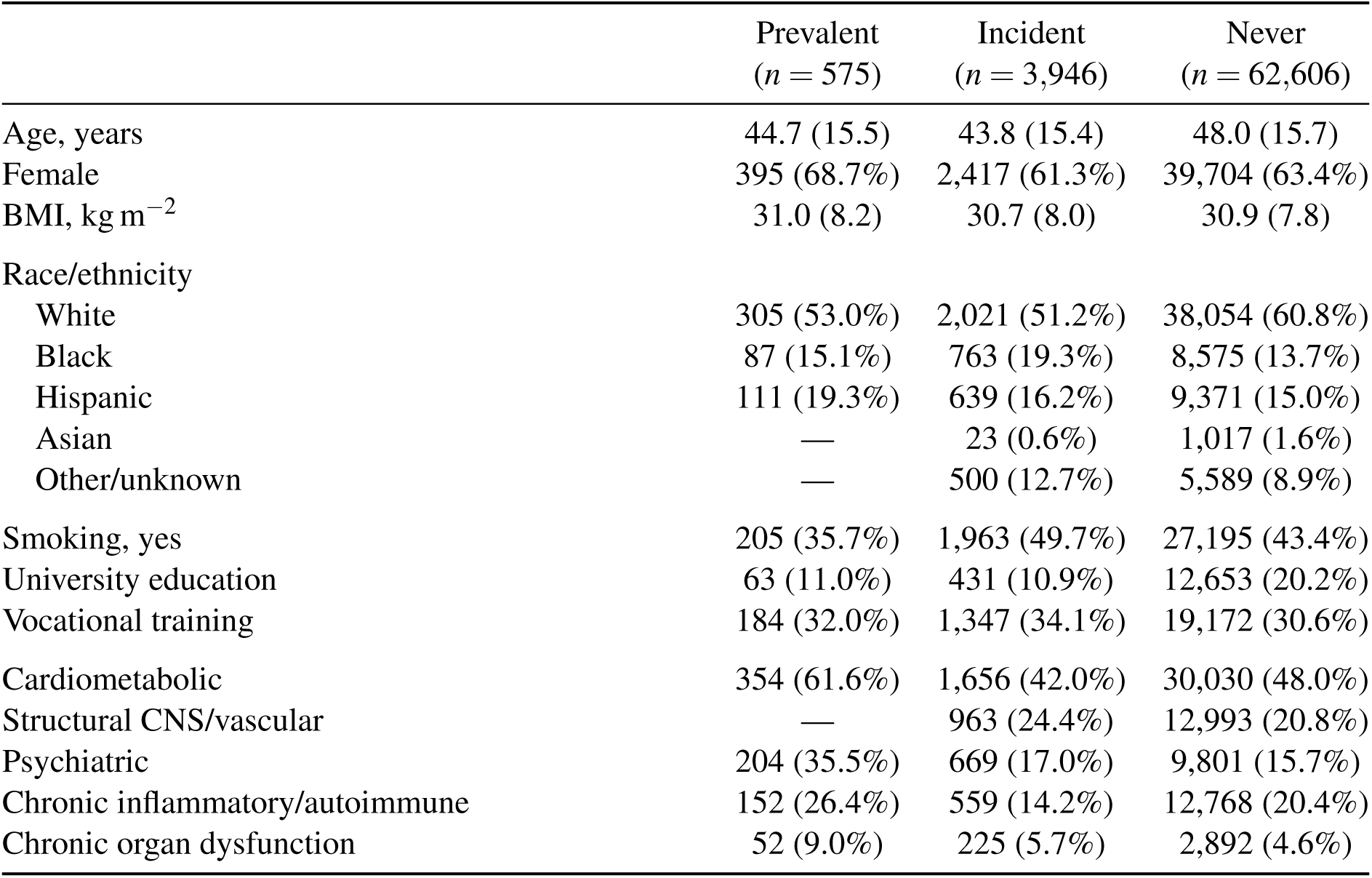
Follow-up after the first laboratory measurement. **All of Us PhenoAge M7 baseline characteristics** by epilepsy status. Age and BMI are mean (s.d.). Categorical cells are *n* (%). Counts of 1–20 and revealing complements are suppressed per All of Us policy. Olink cells are omitted here because many incident and prevalent entries were suppressed (*n* = 66 incident; *n* = 170 prevalent).

**Table S15:** All of Us follow-up and PhenoAge laboratory timing. Observed person-time in the sensitivity analysis starting at the first contributing laboratory measurement (PhenoAge *n* = 66,552; 3,946 events). Follow-up ends at the participant’s last OMOP observation period. The nine-analyte span is the days from first to last of the nine earliest PhenoAge measurements in the M7-complete status cohort (*n* = 67,127). Administrative horizon 1 January 2025.

|  | PhenoAge first-lab M7 | Olink descriptive |
|---|---|---|
| At risk / events | 66,552 / 3,946 | 8,518 / 66 |
| Median follow-up, years (IQR) | 10.23 (6.49–14.74) | 5.10 (4.81–5.34) |
| Person-years | 746,548 | 40,894 |
| Crude incidence per 1,000 person-years | 5.29 | 1.61 |
| Nine-analyte span, median days (IQR) | 1,708 (501–3,365) | — |

**Table S16:** All of Us out-of-fold chronological-age prediction for retrained ProtAge and Wang organ clocks. Prediction *R*^2^ is 1 *−* SSE*/*SST on stored out-of-fold predictions, not squared correlation. These metrics validate age prediction, not epilepsy prediction.

| Clock | *n* scored | Pearson *r* | Prediction *R*<sup>2</sup> | MAE (years) |
|---|---|---|---|---|
| ProtAge | 8,888 | 0.95 | 0.90 | 4.05 |
| Organismal | 8,737 | 0.95 | 0.90 | 4.03 |
| Brain | 8,453 | 0.89 | 0.79 | 6.22 |
| Artery | 8,808 | 0.84 | 0.71 | 7.44 |
| Liver | 8,679 | 0.79 | 0.62 | 8.72 |
| Immune | 8,874 | 0.78 | 0.60 | 8.82 |
| Intestine | 8,907 | 0.68 | 0.46 | 10.44 |

**Table S17:** All of Us secondary incident models. a, PhenoAge sensitivity analysis starting at the first contributing laboratory measurement, with M7 estimates by harmonised race/ethnicity (per 1 overall-cohort s.d.; global interaction *p* = 1.2 *×* 10*^−^*^4^). Pairwise contrasts were not tested. The Asian stratum has 23 events and is imprecise. **b**, Single-protein M7 Cox in the Olink subset (*n* = 8,389; 66 events; per 1 s.d. NPX). The NEFL association was nominally significant but did not pass correction across the two protein tests.

|  | *n* / events | HR (95% CI) | *p* |
|---|---|---|---|
| *a. PhenoAge M7 by race/ethnicity* |  |  |  |
| White | 40,075 / 2,021 | 1.32 (1.27–1.38) | < 0.001 |
| Black | 9,338 / 763 | 1.18 (1.12–1.25) | < 0.001 |
| Hispanic | 10,010 / 639 | 1.23 (1.16–1.31) | < 0.001 |
| Asian | 1,040 / 23 | 1.30 (0.89–1.90) | 0.17 |
| Other/unknown | 6,089 / 500 | 1.12 (1.03–1.20) | 0.005 |
| *b. Targeted proteins, M7* |  |  |  |
| NEFL | 8,389 / 66 | 1.31 (1.00–1.72) | 0.049 |
| GFAP | 8,389 / 66 | 1.25 (0.94–1.67) | 0.12 |

**Table S18:** All of Us prevalent versus never epilepsy (OLS group differences in acceleration, *β* in s.d. units unless labelled in years). For each exposure, M0, M4 (primary), and M7 use the same participants, based on eligibility for M7. BH *q* is within-family at M7 (six Wang clocks; 74 Ding clocks; two proteins). Brain and astrocyte survive correction; PhenoAge is null.

| Exposure (*n* prevalent) | M0 *β* (95% CI) | M4 *β* (95% CI) | M7 *β* (95% CI) | M7 *q* |
|---|---|---|---|---|
| PhenoAge (575) | −0.01 (−0.09 to 0.07) | −0.01 (−0.09 to 0.07) | −0.05 (−0.13 to 0.02) | 0.18 |
| years | −0.16 (−1.18 to 0.87) | −0.07 (−1.07 to 0.93) | −0.67 (−1.64 to 0.30) | — |
| ProtAge (158) | 0.19 (0.03–0.34) | 0.12 (−0.04 to 0.28) | 0.10 (−0.06 to 0.26) | 0.21 |
| Brain (146) | 0.37 (0.20–0.53) | 0.26 (0.10–0.43) | 0.25 (0.08–0.41) | 0.023 |
| Organismal (155) | 0.18 (0.02–0.34) | 0.11 (−0.05 to 0.27) | 0.10 (−0.07 to 0.26) | 0.37 |
| Intestine (159) | 0.24 (0.09–0.40) | 0.12 (−0.04 to 0.28) | 0.10 (−0.06 to 0.26) | 0.37 |
| Liver (154) | 0.26 (0.10–0.42) | 0.12 (−0.04 to 0.28) | 0.10 (−0.06 to 0.26) | 0.37 |
| Astrocyte (159) | 0.52 (0.36–0.67) | 0.31 (0.16–0.47) | 0.28 (0.13–0.44) | 0.029 |
| NEFL–C1QL2 (159) | 0.17 (0.01–0.33) | 0.06 (−0.10 to 0.21) | 0.04 (−0.12 to 0.20) | 0.88 |
| Proximal enterocyte (159) | 0.17 (0.02–0.33) | 0.01 (−0.14 to 0.17) | −0.02 (−0.17 to 0.14) | 0.98 |
| Hepatocyte (159) | 0.14 (−0.02 to 0.29) | −0.02 (−0.18 to 0.14) | −0.04 (−0.20 to 0.11) | 0.88 |
| NEFL protein (168) | 0.06 (−0.10 to 0.21) | 0.01 (−0.12 to 0.13) | 0.00 (−0.12 to 0.13) | 0.97 |
| GFAP protein (168) | 0.09 (−0.07 to 0.24) | 0.10 (−0.02 to 0.22) | 0.11 (−0.01 to 0.23) | 0.13 |

**Table S19:**
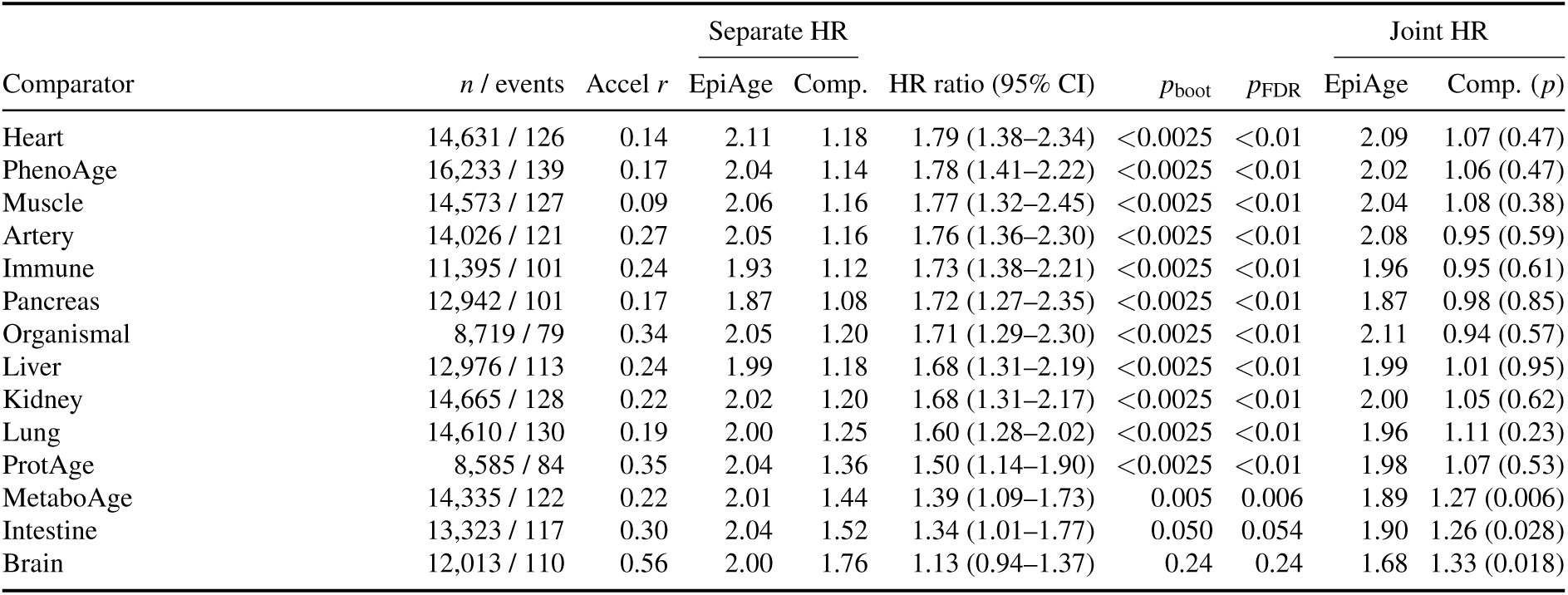
EpiAge versus published clocks on matched participants (M7). Each row restricts to UK Biobank participants with non-missing EpiAge and comparator acceleration (intersection *n* / incident epilepsy events) and fits separate fully adjusted (M7) cause-specific Cox models per 1 s.d. acceleration. Because these intersections have only 79–139 events, M7 covariates were coded for numerical stability: ethnicity as White versus non-White or unknown, categorical levels below 1% pooled into the most common level, and a weak ridge penalty (0.01) on adjustment covariates only, with both clock accelerations unpenalised. Separate EpiAge HRs therefore differ slightly from the primary M7 estimate. Rows other than PhenoAge, MetaboAge, and ProtAge are proteomic organ clocks (Organismal, the multi-organ proteomic clock). Accel *r*, Pearson correlation of the two accelerations. HR ratio, HR_EpiAge_*/*HR_comparator_ with percentile 95% CI from participant-level bootstrap resampling (400 replicates, all of which converged). *p*_boot_, two-sided percentile bootstrap *p* for a ratio of 1; a value of zero is shown as *p <* 1*/*400. *p*_FDR_, Benjamini–Hochberg across the 14 comparators. Joint HRs come from a single M7 Cox model containing both accelerations (*p* for the comparator in parentheses). The matched bootstrap refitted Cox models using fixed acceleration scores; the separate panel-reselection analysis used M0 (panel-reselection out-of-bag M0 HR with the initial brain-protein ranking fixed 1.88 on the discovery overlap versus locked-panel M0 HR 2.10 in the complete-case cohort; Methods).

